# The D4Z4 repeat family across the human pangenome and apes refines the model of the FSHD locus

**DOI:** 10.64898/2026.12.18.26370872

**Authors:** Valentina Salsi, Sara Pini, Alessia Canevotti, Claudia Merli, David S. Horner, Graziano Pesole, Rossella Tupler, Matteo Chiara

## Abstract

**Background:** Facioscapulohumeral muscular dystrophy (FSHD) is associated with contraction of the D4Z4 macrosatellite array at 4q35 on a permissive haplotype, which allows expression of DUX4 from the most distal repeat unit. A highly similar array lies at 10q26, usually on a non-permissive background, and D4Z4-like sequences are dispersed across the genome; FSHD genetics therefore rests on indirect measurements of the 4q35 configuration.

**Results:** We cataloged 242,963 D4Z4-like copies in 464 human assemblies (HPRC Release 2 and T2T-CHM13). The 4q35 and 10q26 repeats form a distinct class of complete 3.3-kb units in homogeneous tandem arrays, whereas most D4Z4-like repeats lie on acrocentric short arms and in chromosome 1q pericentromeric heterochromatin, as shorter units in spacer-separated arrays. Both architectures occur across apes, with spacer-separated arrays on rDNA-bearing chromosomes. The configurations assumed by D4Z4 genotyping held for 97% of 4q35 and 93% of 10q26 completely assembled single-array ends (n = 677); exceptions involved polyadenylation signals, proximal markers and chromosomal location, and several were enriched in African-ancestry haplotypes. Allele size differed between superpopulations. Full-length DUX4 open reading frames with a polyadenylation signal occurred only in terminal arrays, mostly at 4q35, yet a chromosome 14 short-arm locus present in 84% of assemblies carries a DUX4-like open reading frame with both homeodomains and a downstream polyadenylation signal, but no C-terminal activation domain.

**Conclusions:** Pangenome assemblies place the 4q35 and 10q26 arrays within a broader family of D4Z4-like sequences and extend the known D4Z4 configurations. This census provides a resource for evaluating repeat genotyping methods across populations.

## Background

Facioscapulohumeral muscular dystrophy (FSHD) is one of the most common inherited myopathies, with a prevalence of 4–12 per 100,000 in population studies [1, 2], and its molecular basis is among the best characterized examples of a disease caused by variation in macrosatellite size. In the prevailing model, FSHD involves inappropriate skeletal-muscle expression of full-length DUX4, a double-homeodomain transcription factor. Although each 3.3-kb D4Z4 unit contains a DUX4 open reading frame and can give rise to repeat-derived transcripts [3–5], stable full-length DUX4 mRNA is attributed to the most distal unit of a permissive 4q35 array [6, 7]. In FSHD1, contraction of the array to 1–10 units is associated with chromatin derepression; on a permissive 4qA allele, a polyadenylation signal in the downstream pLAM region enables stabilization of the distal DUX4 transcript [8, 9]. In FSHD2, a permissive 4qA background is combined with variants in chromatin regulators such as SMCHD1, and arrays of normal size are de-repressed, allowing expression of DUX4 from the most distal unit [10]. The size of the array, the terminal haplotype and the epigenetic state of the locus are therefore the three elements on which the molecular diagnosis of FSHD currently rests [11].

Although this framework guides the molecular diagnosis of FSHD, genotype-phenotype correlation is complicated by incomplete penetrance, structural variation at the 4q35 and 10q26 loci and recombination between D4Z4 and proximal markers at 4q35 [12]. Contracted alleles on a permissive background are observed in a non-negligible fraction of unaffected individuals [13], borderline short alleles show low penetrance [10], and the permissive status of some haplotypes remains debated [10]. In addition, *in cis* duplications of the array [14, 15], deletions of the proximal region [16] and the presence of 4q D4Z4 alleles at chromosome 10q after translocations between the two subtelomeres [17, 18] show that the locus can be considerably more complex than a single array of variable size. To be interpreted, these observations need the complete sequence of the locus, in its genomic context, in individuals who were not ascertained through the disease. The 4q35 and 10q26 arrays have instead been measured indirectly. Southern blotting of restriction fragments separated by pulsed-field gel electrophoresis, combined with digestions that discriminate 4q-type from 10q-type units, remains the reference for diagnosis [11, 19], and in clinical and research practice, D4Z4 alleles are described by combining array size (the number of repeat units), the length of a proximal simple sequence length polymorphism (SSLP), and the distal-end type, such as qA or qB [20]. Molecular combing and optical mapping offer alternative methodologies for molecular characterization [11, 21], and long-read sequencing now allows complete arrays to be sequenced and genotyped directly from reads [22, 23]. To interpret these data, however, it is necessary to determine whether the reads or fragments assigned to 4q35 or 10q26 actually originate from those loci, whether the proximal sequences reliably identify the chromosome carrying each array, and whether the standard “one array per subtelomere” organization holds true for different genomes. A single reference sequence is not sufficient to determine how consistently these conditions are met. These assumptions are complicated by the fact that D4Z4 is not a single locus but a member of a dispersed repeat family. D4Z4-like sequences were detected on several chromosomes soon after the identification of the repeat, with clusters on the short arms of the acrocentric chromosomes [24, 25]. We and others have shown, using the telomere-to-telomere (T2T) CHM13 assembly, that D4Z4-like clusters and isolated copies occur on at least ten chromosomes in addition to 4q and 10q, that some carry open reading frames or polyadenylation signals, and that primers commonly used to study DUX4 expression amplify these paralogous loci [26, 27]. In parallel, read-based and annotation-based approaches have begun to characterize the structural diversity of the 4q and 10q arrays in HPRC samples [23]. The T2T-CHM13 assembly, including the acrocentric short arms [28], a diploid T2T assembly of HG002 [29] and the second release of the Human Pangenome Reference Consortium (HPRC), comprising 232 individuals [30], now make it possible to study D4Z4 as a family at sequence resolution and across a population. Complete assemblies of the acrocentric chromosomes have also shown that their short arms recombine with each other and evolve under unusual constraints [31]. Such exchanges could contribute to the sequence diversity and distribution of acrocentric D4Z4-like arrays.

The evolutionary history of the repeat adds a further layer of complexity. DUX-containing macrosatellites occur across placental mammals [32–34], and hybridization studies placed the 4q copy of D4Z4 in the common ancestor of Old World monkeys and apes [25, 35]. The 4q35 region has nevertheless been remodeled in African apes [36]. Near-complete assemblies of all great apes and of the siamang (Symphalangus syndactylus) have recently become available [37], but, to the best of our knowledge, no systematic analysis of D4Z4 in these genomes has been published, so it is not known whether the arrangement of the human 4q and 10q arrays is a feature of humans, of apes or of primates in general.

To define the sequence diversity and genomic organization of the D4Z4 repeat family, we analyzed 463 haplotype assemblies from HPRC Release 2 together with the T2T-CHM13 reference, and compared the human findings with representative primate assemblies. We classified D4Z4-like sequences independently of their genomic position, characterized the structure and population variation of the 4q35 and 10q26 arrays, and examined how these loci relate to D4Z4-like arrays elsewhere in the genome. The assemblies also allowed us to test whether chromosome location, proximal haplotype markers, distal-end sequences, and array structure occur in the combinations expected when interpreting FSHD genetic tests.

## Results

### A sequence-based catalog links D4Z4 repeat lineages to array architecture

To place the FSHD-associated 4q35 array within the broader D4Z4-like repeat family, we compared it with the closely related 10q26 array and with copies elsewhere in the genome. We first classified individual copies by sequence, independently of their chromosomal location, and then examined how the resulting sequence classes are organized into arrays.

### Sequence diversity of individual D4Z4-like copies

We analyzed 463 haplotype assemblies from 232 individuals in Human Pangenome Reference Consortium (HPRC) Release 2 [30] and the T2T-CHM13 reference [28], for a total of 464 assemblies (Fig. 1a). T2T-CHM13 is included in the sequence and array catalogs but excluded from allele counts and population analyses, which use only HPRC haplotypes. We identified 242,963 D4Z4-like copies, 76.1% of which lie on contigs longer than 10 Mb, so most of the catalog does not depend on fragmented assemblies (Additional file 1: Fig. S1; Additional file 2: Table S1; counts and contiguity per assembly in Additional file 3: Data S1). Copy length was bimodal: 32,433 copies measured at least 3,100 bp and had a median length of 3,330 bp, corresponding to the approximately 3.3-kb D4Z4 unit [6]; the remaining 210,530 copies had a median length of 2,809 bp (Fig. 1b).

**Figure 1.**
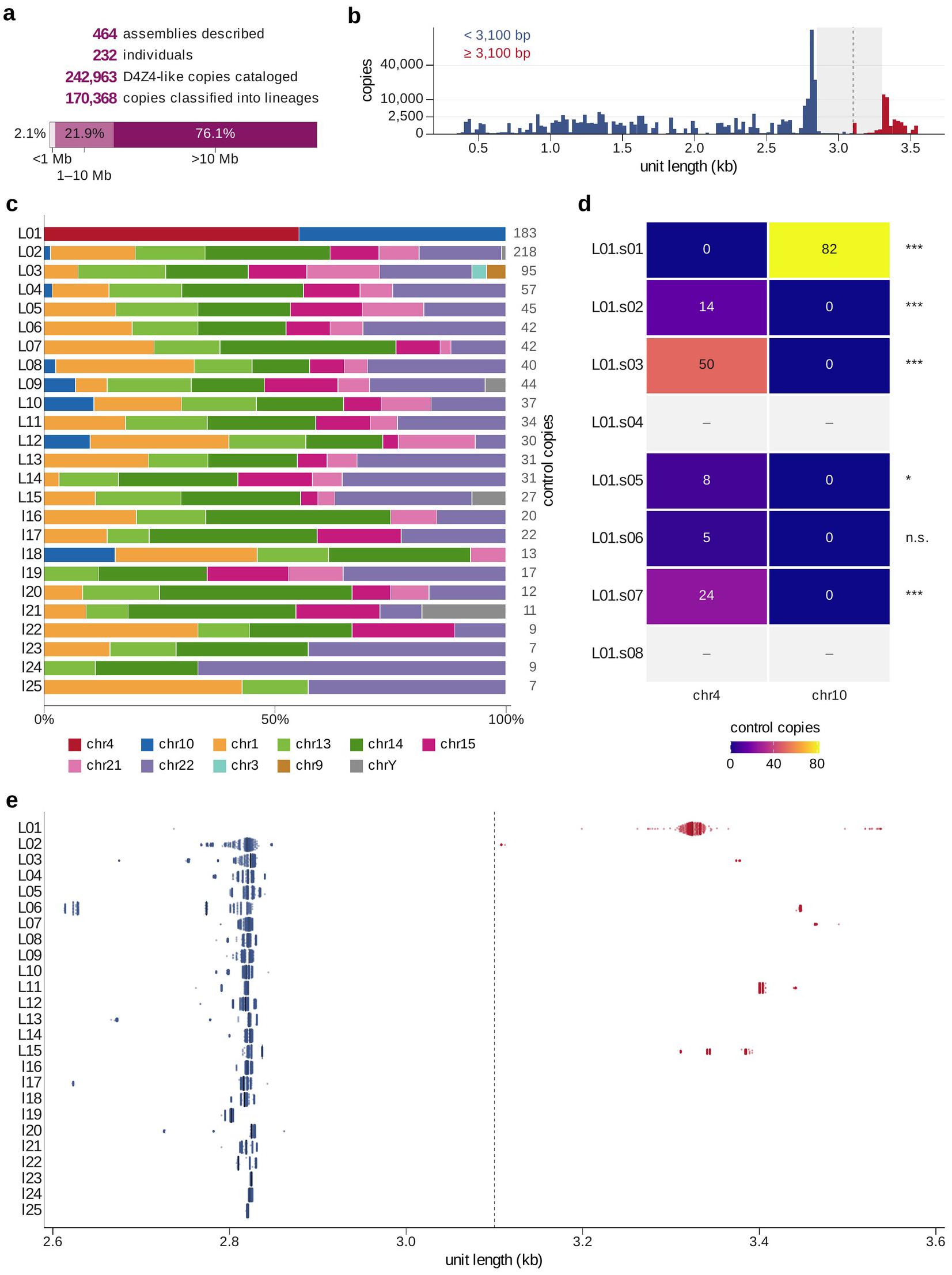
A sequence-based classification of human D4Z4-like repeats. **(a)** Catalog summary: 463 HPRC Release 2 haplotype assemblies from 232 individuals plus T2T-CHM13, D4Z4-like copies cataloged, and copies classified into lineages. Below, the fraction of copies on contigs shorter than 1 Mb, of 1–10 Mb and longer than 10 Mb. **(b)** Unit length of all copies, in 25-bp bins, with a square-root count axis. Red, copies of at least 3,100 bp (complete form); blue, shorter copies. Dashed line, 3,100-bp threshold; shaded band, 2,850–3,299 bp. **(c)** Chromosome composition of each lineage in the chromosome-resolved control set: core-spanning copies of T2T-CHM13 and both HG002 haplotypes. Bars give the share of the lineage’s control copies on each chromosome; numbers give control copies per lineage. Counts describe three haplotypes, not pangenome frequencies. **(d)** L01 control copies by sub-lineage and chromosome; each cell shows the count, which the color repeats. Test: two-sided Fisher’s exact test of each sub-lineage against the other L01 copies (chr10 vs chr4), with Benjamini–Hochberg correction. Symbols: ***, FDR < 0.001; *, FDR < 0.05; n.s., not significant; dashes, sub-lineage absent from the control set. **(e)** Unit length of core-spanning copies by lineage. Each row shows 500 randomly sampled copies (seed 20261102), offset vertically by local density using quasirandom placement (Methods). Colors and dashed line as in (b); black ticks, median of all copies of the lineage. Counts include T2T-CHM13. Distances between lineages are shown in Additional file 1: Fig. S12.

We classified copies by sequence without using their genomic position. Of the cataloged copies, 170,368 spanned a common 2,658-bp region of the reference unit. For each of these copies, we recorded whether it carried each of 6,542 recurrent sequence changes and clustered copies with similar profiles. This produced 25 broad sequence groups: 15 lineages (L01–L15) and ten minor lineages (l16–l25). We then clustered copies again within each lineage using sequence changes that distinguish its members, defining 149 *sub-lineages*. Every copy spanning the core received a lineage assignment, and 99.2% received an unambiguous sub-lineage assignment (Additional file 1: Supplementary Note 1).

To relate these sequence groups to chromosomes, we used three chromosome-resolved assemblies: T2T-CHM13 and both HG002 haplotypes (Additional file 2: Table S2). In these assemblies, L01 contained the core-spanning units at 4q35 and 10q26 and was the only lineage confined to those loci. The other 24 lineages each occurred on three to eight chromosomes (Fig. 1c; Additional file 3: Data S2). Within L01, sub-lineage L01.s01 accounted for all 82 chromosome 10 control copies and none of the 101 chromosome 4 copies (Fisher’s exact test, false discovery rate (FDR) = 1.3 × 10⁻¹⁵; Fig. 1d), consistent with the high similarity of the 4qter and 10qter regions [38, 39]. Across the full catalog, 95.4% of L01 copies measured 3,300–3,400 bp, compared with 2.2% of copies assigned to the other lineages which had a median size in the range of 2,774–2,837 bp (Fig. 1e; Additional file 2: Table S3). Thus, the 4q35/10q26 lineage accounts for 24,917 of the 170,368 core-spanning copies (14.6%) in the full catalog. The control assemblies illustrate the wider distribution of the family: 900 of their 1,083 core-spanning copies lie outside 4q35 and 10q26.

### Organization of copies into arrays

We next asked how copies are arranged along the genome. We grouped copies into arrays when at least five occurred consecutively with no more than 10 kb between neighboring copies. An array was classified as *juxtaposed* when at least half of its neighboring copies were separated by 50 bp or less; the remaining arrays were classified as *interleaved*. The catalog contains 18,001 arrays, comprising 86.3% of all identified copies: 17,963 arrays in HPRC haplotypes and 38 in T2T-CHM13 (Table 1; Fig. 2a; Additional file 3: Data S3; the catalog of every copy, with its coordinates, sequence classification and array, is archived at Zenodo, see Methods, Software and code availability).

**Figure 2.**
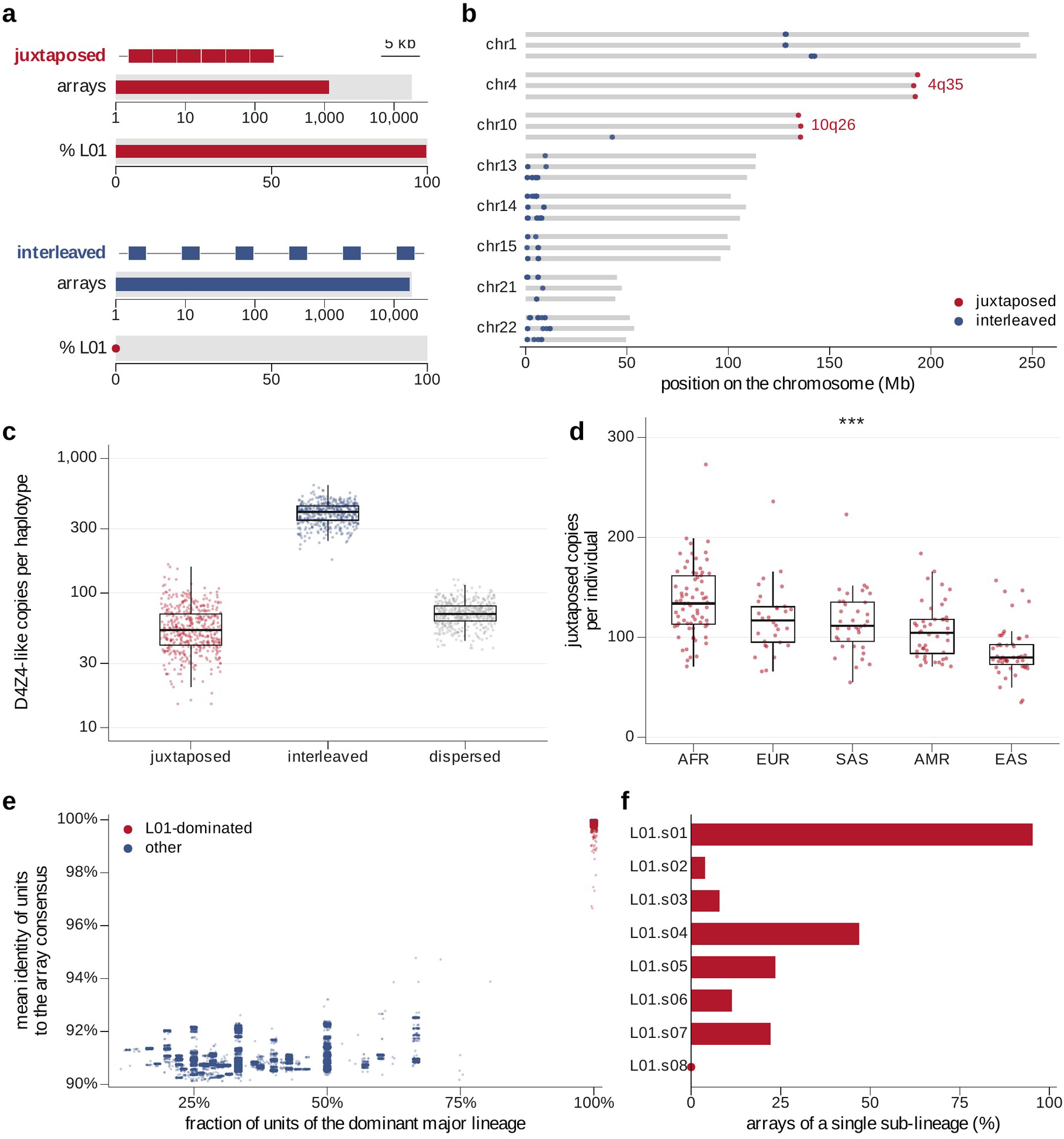
Two architectures of D4Z4-like repeat arrays in the human pangenome. **(a)** Schematic of a six-unit array of each architecture, drawn to scale (bar, 5 kb) from the median unit length and median inter-unit interval of the HPRC arrays of that architecture. Below each schematic: the number of arrays (colored bar) against all HPRC arrays (gray bar), on a log scale, and the percentage of L01-dominated arrays, meaning arrays in which L01 holds the plurality of assigned units. Dot, zero. **(b)** Array start positions on T2T-CHM13 and on the maternal and paternal HG002 haplotypes (top to bottom within each chromosome), drawn without reference to lineage. Gray lines, chromosome length. **(c)** D4Z4-like copies per HPRC haplotype (n = 463) in juxtaposed arrays, in interleaved arrays and outside arrays (dispersed), on a log scale. Points, haplotypes; boxes, median and interquartile range (IQR); whiskers, 1.5 × IQR. **(d)** Juxtaposed copies per individual, both haplotypes summed, by superpopulation (AFR n = 70, EUR 30, SAS 36, AMR 44, EAS 50). Boxes as in (c). Test: Kruskal–Wallis test across superpopulations (9,999 permutations; Benjamini–Hochberg adjustment over three tests); ***, adjusted P < 0.001. Confound controls are described in Methods; interleaved copies per individual are shown in Additional file 1: Fig. S3c. **(e)** For each array of the full catalog, including T2T-CHM13: the fraction of lineage-assigned units belonging to the dominant major lineage, against the mean identity of the units to the array consensus. Red, L01-dominated arrays; blue, other arrays (drawn on top). Horizontal jitter, ±0.6 percentage points. **(f)** Percentage of L01-dominated arrays that consist of a single sub-lineage, by dominant L01 sub-lineage. Dot, zero.

**Table 1.** Two classes of D4Z4-like repeats in the human pangenome.

| Property | Juxtaposed arrays (lineage L01) | Interleaved arrays (24 other lineages) |
|---|---|---|
| Lineages | L01 (8 sub-lineages; L01.s01 = 10-type, others = 4-type) | L02–L15, l16–l25 |
| Core-spanning copies | 24,917 (14.6%) | 145,451 (85.4%) |
| Unit length, median (lineage) | 3,324 bp (IQR 3,321–3,333) | 2,774–2,837 bp (lineage medians) |
| Copies of at least 3,100 bp | 99.8% | 5.2% |
| Arrays in HPRC haplotypes | 1,157 (1,154 L01-dominated) | 16,806 (none L01-dominated) |
| Units per array, median | 21 | 10 |
| Span per unit, median | 3.2 kb (units abut) | 6.5 kb (units separated by spacers) |
| Copies per haplotype, median (range) | 53 (15–163) | 400 (177–632) |
| Arrays per haplotype, median (range) | 2 (1–6) | 37 (18–56) |
| Dominant-lineage fraction, median | 1.00 | 0.33 |
| Unit identity to array consensus, median | 0.9991 | 0.9086 |
| Location in chromosome-level assemblies | 4q35 and 10q26 terminal arrays (6 of 6) | acrocentric short arms (87), chr1 (20), interstitial chr10 (1) of 108 |
| Variation between superpopulations | copies per individual differ (ε<sup>2</sup> = 0.30) | copy number differences not robust to contig length |

Counts are for the 463 HPRC haplotypes unless stated; copies and lineages include T2T-CHM13. Sub-lineage composition of haplotypes, both classes together: PERMANOVA R<sup>2</sup> = 0.088. IQR, interquartile range. Sources: Additional file 2: Table S3; Additional file 3: Data S3.

In the chromosome-resolved assemblies the six juxtaposed arrays are the terminal arrays of chromosomes 4 and 10. Of the 108 interleaved arrays, 87 lie on the short arms of the five acrocentric chromosomes, 20 lie on chromosome 1 between 128 and 143 Mb, and one lies at an interstitial chromosome 10 position (Fig. 2b). Interleaved arrays contain most of the array-associated copies: the median HPRC haplotype carries 400 copies in interleaved arrays and 53 in juxtaposed arrays (Fig. 2c; juxtaposed copies per individual in Fig. 2d). Their units are also more widely spaced, at approximately one unit per 6.5 kb, compared with one per 3.2 kb in juxtaposed arrays (Table 1).

### Sequence composition is associated with array architecture

We then compared the sequence classification of individual copies with the architecture of the arrays containing them. We call an array *dominated* by the lineage that contributes most of its classified units. Among HPRC haplotypes, 1,154 of 1,157 juxtaposed arrays were dominated by L01, the lineage associated with 4q35 and 10q26 in the controls. None of the 16,806 interleaved arrays was dominated by L01. Thus, the sequence and spacing classifications, performed separately, identified nearly the same division of the D4Z4-like family (Fig. 2a).

The three juxtaposed arrays not dominated by L01 are the same non-terminal L07 array, recurring in three maternal haplotypes (HG02129, HG02514 and HG03831). Each copy spans 29,203 bp and mixes three complete units (≥3.1 kb) with three shorter, spacer-separated units. With 60% of adjacent units abutting, this array falls between the juxtaposed and interleaved classes and is called juxtaposed only by our threshold (Additional file 1: Supplementary Note 2; Additional file 3: Data S3).

Interleaved and juxtaposed arrays also differ in their internal sequence composition. In arrays dominated by L01, the dominant lineage accounted for all units (median fraction 1.00), and median sequence identity to each array’s consensus was 0.9991. Arrays dominated by other lineages typically contained a mixture: their dominant lineage accounted for a median of 33% of units, and median identity to the array consensus was 0.9086 (Fig. 2e). Single-lineage arrays were about 21 times more frequent than expected from lineage abundance alone (1,160 observed against 55.5 expected under a permutation that preserves lineage abundance and array geometry), and 1,156 of them consisted entirely of L01 units (Additional file 1: Supplementary Note 2). Thus, the abundance of L01 copies alone does not explain their concentration within homogeneous arrays. Homogeneity at the sub-lineage level was most frequent in arrays dominated by L01.s01, which maps to chromosome 10 in the control assemblies: 534 of the 560 arrays it dominated (95.4%) contained L01.s01 alone, compared with 0–47% of the arrays dominated by other L01 sub-lineages (Fig. 2f).

### Variation among human populations

The sequence composition of the repeat family was broadly shared among populations. Among 459 HPRC haplotypes with a 1000 Genomes superpopulation label (African, AFR; admixed American, AMR; East Asian, EAS; European, EUR; South Asian, SAS), superpopulation explained 8.8% of the variation in sub-lineage composition (Bray–Curtis permutational multivariate analysis of variance, PERMANOVA, R² = 0.088, P ≤ 0.0001; Additional file 1: Fig. S2). No sub-lineage was confined to one superpopulation. The differences were shifts in frequency, most prominently within L01 and l19 (Additional file 1: Supplementary Note 1).

By contrast, the number of copies in juxtaposed arrays per individual differed between superpopulations (Kruskal–Wallis test, ε² = 0.30, adjusted P ≤ 3 × 10⁻⁴): the median was 134 in AFR and 80 in EAS. The difference remained significant in all six sensitivity analyses addressing assembly contiguity and sample composition (Fig. 2d; Methods). Because 1,154 of the 1,157 juxtaposed HPRC arrays are dominated by L01 and 1,063 belong to reconstructed 4q35 or 10q26 alleles, this result largely reflects variation in the combined size of the terminal arrays carried by each individual (Additional file 1: Supplementary Notes 2 and 3). Differences in interleaved-copy number were smaller and did not persist when counts were restricted to contigs of at least 10 Mb (Additional file 1: Fig. S3).

Together, these analyses distinguish the 4q35/10q26 arrays from the more abundant D4Z4-like arrays elsewhere in the genome by sequence, unit length, spacing and internal composition.

### Reconstruction and interpretation of 4q35 and 10q26 alleles

Having classified D4Z4-like copies by sequence, we next asked which arrays occupy 4q35 and 10q26 in each HPRC haplotype. We aimed to reconstruct one allele at each locus in the 463 haplotypes, for a total of 926 expected alleles. We assigned arrays to chromosomes using their assembled genomic context, independently of both repeat lineage and proximal haplotype markers. This allowed us to test afterward how reliably those sequence features identify the two loci. We began with 701 alleles assembled continuously from the proximal region through the array or arrays to the distal end. For each, we examined the 3,641-bp window upstream of the first repeat unit, which contains markers used in the 4q/10q haplotype nomenclature [20, 38], and distinguished qA from qB at the distal end. We also assessed whether the pLAM region carried the polyadenylation signal (PAS) associated with permissive alleles [8, 9].

Of these 701 complete alleles, 351 were at 4q35 and 350 at 10q26. Their genomic context provided three positional clues for reconstructing alleles split across contigs. A contig extending more than 145 Mb inward from a terminal array identified chromosome 4, since chromosome 10 is shorter than 145 Mb. A separate D4Z4-like cluster 85–100 Mb upstream of the terminal array supported assignment to chromosome 10: it occurred at 335 of the 350 complete 10q26 ends and at none of the 351 complete 4q35 ends. Conversely, an inverted D4Z4 copy containing DUX4c, a DUX4 paralog [40], 42–43 kb upstream of the array supported assignment to chromosome 4: it occurred at all 351 complete 4q35 ends and no complete 10q26 ends (Fig. 3a; Additional file 1: Supplementary Note 2; Additional file 3: Data S4).

**Figure 3.**
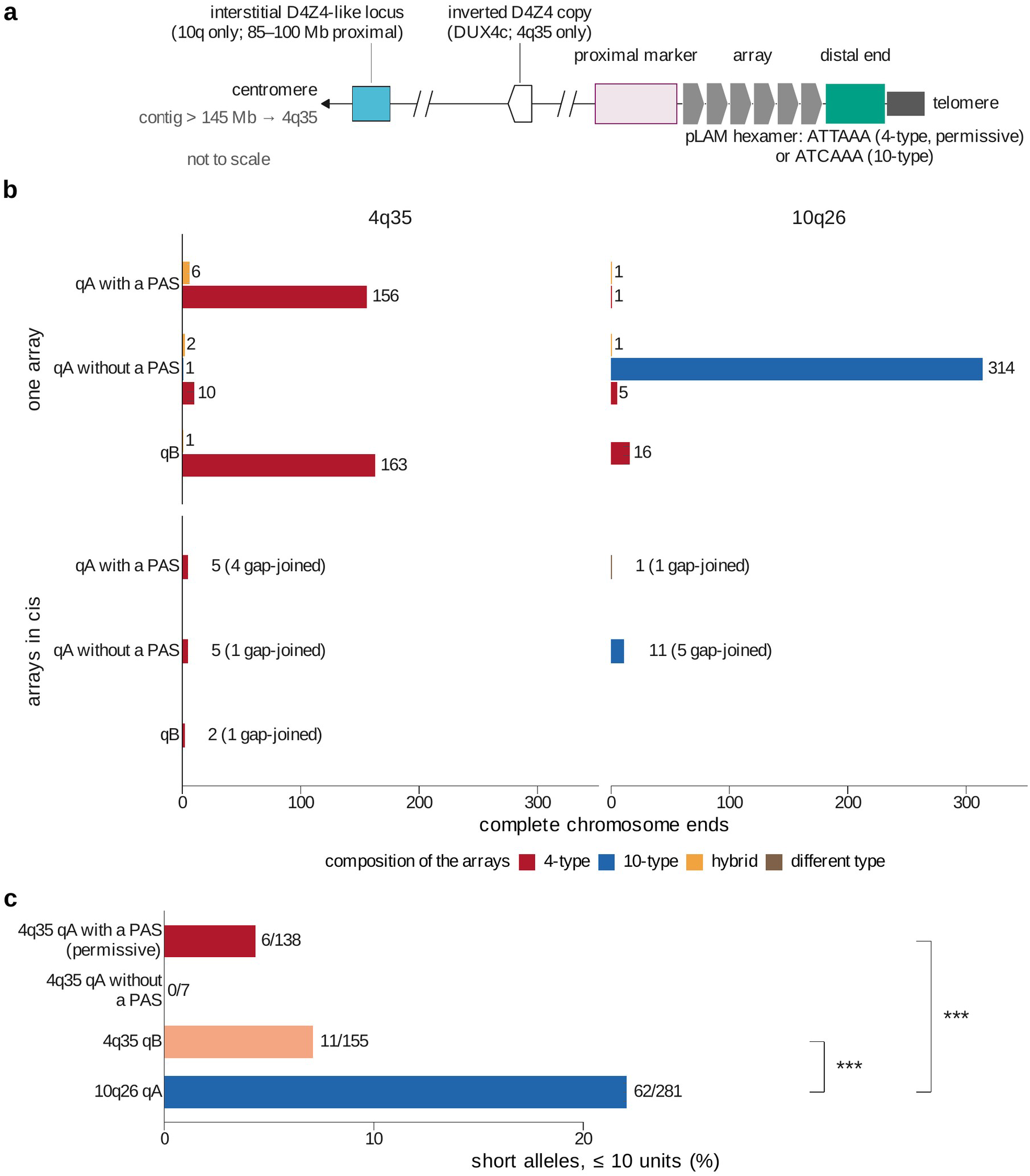
Reconstruction of the terminal 4q35 and 10q26 alleles and the genotyping rules. **(a)** Schematic of a terminal allele, not to scale, from the centromeric side, with the positional evidence used for placement: a contig longer than 145 Mb (4q35); the interstitial D4Z4-like locus 85–100 Mb proximal to the array (10q26 only); the inverted D4Z4 copy encoding DUX4c, 42–43 kb proximal to the array (4q35 only; interval shortened); the proximal marker, the 3,641-bp window upstream of the first unit that carries the markers of the published 4q/10q nomenclature; the D4Z4 array (arrows, unit orientation); the distal end (qA or qB), with the hexamer at the pLAM polyadenylation-signal position (ATTAAA in the 4-type distal unit of permissive alleles, ATCAAA in 10-type distal units); and the (TTAGGG)n telomere. Placement rests on positional evidence only (Methods). **(b)** Placed complete chromosome ends by locus, allele model (one array, or arrays in cis) and distal end (qA with a PAS, qA without the canonical pLAM PAS, qB). Numbers, chromosome ends; all combinations are listed in Additional file 3: Data S13. Color gives array composition: 4-type, 10-type, hybrid, or arrays of different type in cis. An array is hybrid when the minority type exceeds a quarter of its informative units. In parentheses, the number of in-cis ends whose arrays are joined across an assembly gap (spacer not assembled; Additional file 3: Data S13). **(c)** Proportion of short alleles (≤10 units) by locus and distal end, among single-array alleles of the restricted census that match the locus type and are assembled on one contig. Numbers, short/all alleles. Bar colors follow panel b (red, 4-type; blue, 10-type); light red marks the non-permissive 4q35 qB alleles. Two-sided Fisher’s exact test: ***, P < 0.001; non-significant comparisons are not drawn. The comparison of complete ends with alleles joined from contigs is in Additional file 1: Fig. S16.

Beyond the 701 complete ends assigned to 4q35 or 10q26, we identified 11 additional complete ends: eight 10q26-type ends joined to acrocentric short arms and three whose location remained unresolved. Among these 712 complete ends, 688 carried one D4Z4 array and 24 carried two to five arrays *in cis*, oriented in the same direction and separated by spacers (Fig. 3b). These structures, together with the positional clues above, helped us reconstruct 219 additional alleles that were not completely assembled. In total, we reconstructed 920 of the 926 expected 4q35 and 10q26 alleles; six remained unreconstructed (Table 2; Additional file 3: Data S5 and S6). At the haplotype level, 435 reconstructions had a unique solution and 28 remained ambiguous (Additional file 1: Supplementary Note 3; Additional file 3: Data S7).

**Table 2.** Terminal alleles of the HPRC haplotypes read against the configurations assumed in D4Z4 genotyping.

| Feature | 4q35 | 10q26 | Published comparator |
|---|---|---|---|
| Terminal slots with an allele | 461 of 463 | 459 of 463 | — |
| Completely assembled chromosome ends | 351 | 350 | — |
| Complete ends with one array / arrays in cis | 339 / 12 | 338 / 12 | 10 of 698 European control chromosomes (1.4%) [14] |
| Complete one-array ends of the locus type | 329 of 339 (4-type) | 314 of 338 (10-type) | — |
| Distal end assembled | 422 | 424 | — |
| qA with pLAM PAS (permissive at 4q35) | 206 (48.8%) | 6 (1.4%), each ending in a 4-type distal unit | — |
| qA without the canonical pLAM PAS | 22 (5.2%) | 401 (94.6%) | non-permissive 4qA carry ATCAAA or lack pLAM [9]; 4A161L [47] |
| qB | 194 (46.0%) | 17 (4.0%) | — |
| Hexamer at the pLAM PAS position | ATTAAA (all permissive) | ATCAAA (308 of 314 10-type) | [8, 9] |
| Ends carrying material of the other locus | 14 (hybrid 13; 10-type array 1) | 33 (4-type array 27; hybrid 5; arrays of different type in cis 1) | — |
| Individuals with such material | 43 of 232 (18.5%; 95% CI 14.1–24.0%) |  | 21% (Dutch); 19.3–29.8% (East Asian) [43, 44] |
| Window read as 10B161T / 10A176T | — | 4.2% / 0.7% of 455 | 4.6% / 2.5% [20] |
| Window letter agrees with distal end; window chromosome agrees with locus | 405 of 407; 526 of 527 (both loci, restricted census) |  | — |
| Short alleles (≤10 units), restricted census | permissive 6/138 (4.3%); qB 11/155 (7.1%); qA no PAS 0/7 | qA 62/281 (22.1%) | — |
| Short permissive alleles (FSHD1-compatible) | 6 alleles; 3.0% of 201 individuals (1.4–6.4%) | — | 1.3% (4–8 units, 4A161) [13]; 1–3% of Europeans (8–10 units) [47] |

Counts are for the full census of 463 haplotypes unless the restricted census (201 individuals) is stated. Short alleles: single-array alleles of the locus type assembled on one contig. Sources: Additional file 3: Data S5, S6, S8–S10 and S14.

We could now compare repeat sequence with independently assigned chromosome location. L01.s01 accounted for 1.9% of the 9,525 units at complete 4q35 ends, but 92.4% of the 7,578 units at complete 10q26 ends (*P* < 10⁻¹⁶). The restriction sites used to distinguish 4q-type from 10q-type repeats supported this association: BlnI was present in 99.7% of L01.s01 units and 6.2% of other L01 units, whereas XapI was present in 3.0% and 85.5%, respectively [11, 19, 41]. We therefore call L01.s01 units 10-type and units of the other L01 sub-lineages 4-type. We assigned each array the type of most of its informative units and called it *hybrid* when more than 25% of those units belonged to the other type.

Finally, 31 individuals carried additional terminal material that might reflect assembly or phasing errors, or mosaicism (Additional file 1: Supplementary Note 3; Additional file 3: Data S7). We excluded them from the population, allele-size and coding analyses of the terminal alleles below. The restricted census used for subsequent analyses comprises the remaining 201 individuals, represented by 401 haplotypes and 802 expected allele positions, and is labeled wherever it is used; all other allele counts refer to the full census of 463 haplotypes.

### How often do alleles follow the conventional configurations?

The markers and repeat-size thresholds used in D4Z4 genotyping were established in studies of affected and unaffected individuals [8, 13, 20]. A permissive 4q35 allele of 10 or fewer units is regarded as compatible with FSHD1; the frequency of such short arrays at each locus is shown in Fig. 3c. We used the assembled alleles to ask how often the sequence configurations commonly assumed when interpreting these markers occur in the pangenome. Current genotyping protocols treat each subtelomere as a single array of the repeat type of its locus, 4-type at 4q35 and 10-type at 10q26, and expect the PAS on 4-type qA ends only. Assessment of a distal end therefore requires distinguishing qA from qB and, specifically, whether a qA end carries the canonical pLAM PAS.

Of the 701 completely assembled 4q35 and 10q26 ends, 677 (96.6%) carried a single array. In 643 ends (91.7% of all complete ends), that array also had the type expected for its chromosome. More specifically, 329 of 339 single-array 4q35 ends (97.1%) carried a 4-type array, and 314 of 338 single-array 10q26 ends (92.9%) carried a 10-type array (Table 2; Fig. 3b). Thus, both single-array structure and correspondence between repeat type and chromosome were common, but neither was universal.

Distal sequence could be evaluated for more alleles than were completely assembled, because an allele split across contigs could still have an assembled distal end. Among the 422 4q35 alleles with an assembled distal end (complete or joined across contigs), 206 (48.8%) had a permissive distal configuration, 194 (46.0%) were qB, and 22 (5.2%) were qA without the canonical pLAM PAS. Every permissive distal end carried ATTAAA at the pLAM PAS position. Among 424 alleles assigned to 10q26 with an assembled distal end, 401 (94.6%) were qA without a PAS, 17 (4.0%) were qB and six (1.4%) were qA with a PAS. All six PAS-bearing 10q26 ends terminated in a 4-type distal unit, including one whose array was 10-type by majority (HG03139_hap1) and one with arrays of different type in cis (NA19185_hap1). At 10q26, no 10-type distal unit carried the canonical PAS signal: at the corresponding position, 308 of the 314 complete single-array 10q26 ends with a 10-type array carried ATCAAA, differing from the permissive hexamer by one base (Additional file 3: Data S8).

Repeat type did not always correspond to chromosomal location. We found material of the other locus type (an array of the other type, a hybrid array or arrays of different type in cis) on 47 of the 920 placed ends, involving 43 of 232 individuals (18.5%, 95% confidence interval (CI) 14.1–24.0%; Table 2). These configurations are consistent with exchanges between the two subtelomeres described previously [17, 18, 20, 42–44]. The proportion of individuals is close to that reported for translocated arrays by restriction dosage: 21% of Dutch blood donors and 19.3–29.8% of East Asian controls [43, 44]. The exchanges were asymmetric: 27 4-type arrays lay at 10q26, against one 10-type array at 4q35 (Table 3). The 4-type arrays at 10q26 were enriched in SAS haplotypes (restricted census: 11 of 68 versus 11 of 329; corrected P = 0.013; Fig. 4a). Among 10q26 alleles with a fully assembled proximal marker, 4.2% received the designation 10B161T, compared with 4.6% reported previously; all carried 4-type arrays. Another 0.7% received the designation 10A176T, compared with 2.5% previously [20]. The *T* designations therefore capture some of the exchanged material, but repeat composition must still be examined at the array.

**Figure 4.**
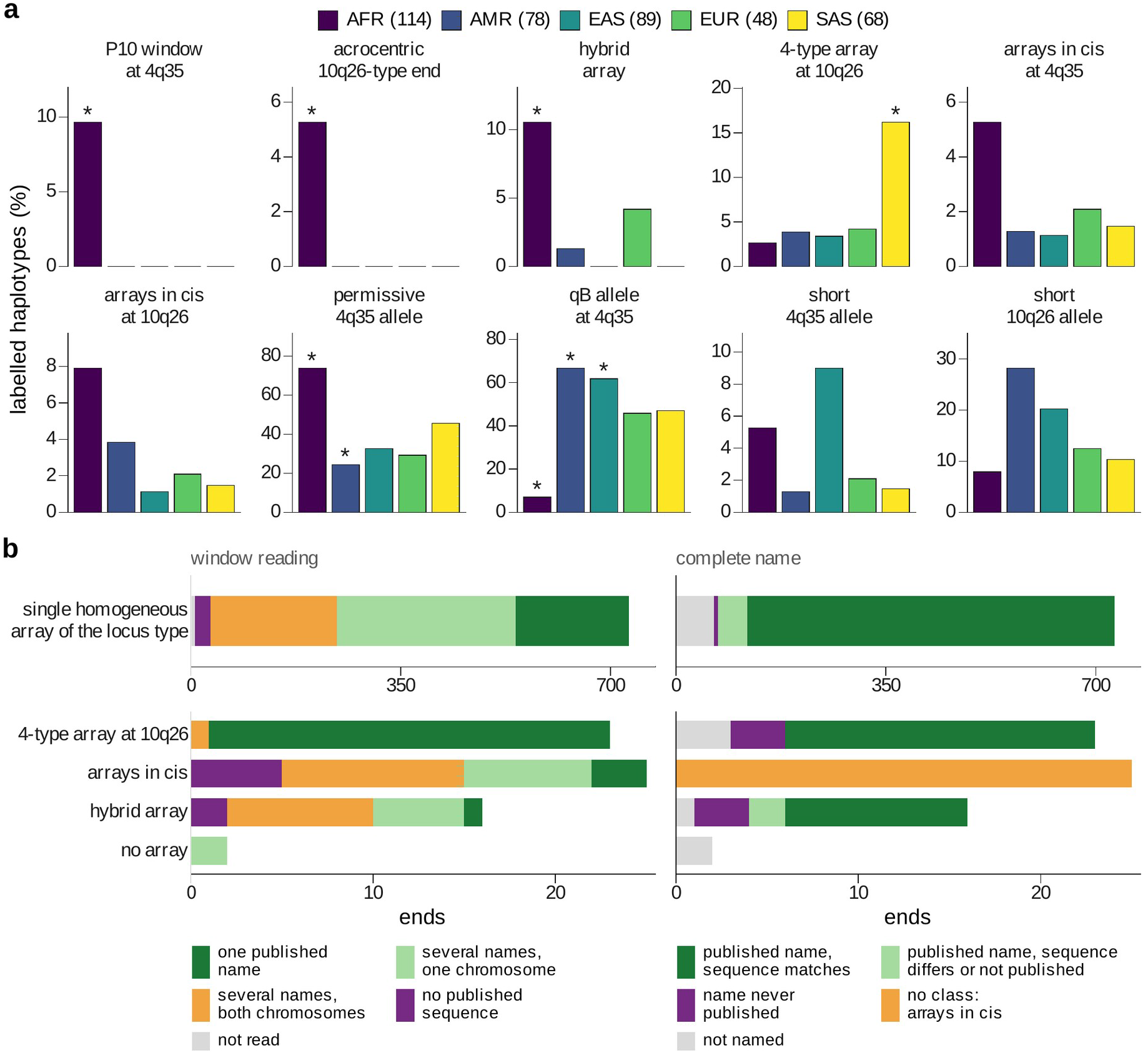
Composition of the terminal ends across populations and their reading by the 4q/10q nomenclature. **(a)** Percentage of the labeled haplotypes of each superpopulation (restricted census) that carry each configuration; the configurations listed as exceptions in Table 3 are shown first. Haplotypes per superpopulation are in the key, and each chart has its own vertical scale. P10 window at 4q35: a 4q35 end whose proximal window carries a 159-bp SSLP on the D4F104S1 sequence of 10B161T and 4B163. Acrocentric 10q26-type end: a 10q26-type end on an acrocentric short arm. Test: two-sided Fisher’s exact test of each superpopulation against the other four (50 comparisons); *, Bonferroni-corrected P < 0.05. **(b)** Nomenclature of all placed ends in two layers, by configuration of the end. Window reading: the published names whose SSLP size and 15 D4F104S1 positions equal those of the window. Complete name: a name built from the locus, the assembled distal end, the SSLP size and the in silico restriction structure of the array. The single homogeneous array of the locus type is drawn on its own axis; the other configurations are on an expanded axis. Allele size by superpopulation is shown in Additional file 1: Fig. S5b.

**Table 3.** Configurations that depart from the assumptions of current D4Z4 genotyping protocols.

| Configuration | Ends (individuals) | Superpopulation | Previously described |
|---|---|---|---|
| 4qA without a PAS at the canonical pLAM position | 22 | AFR 11, EUR 7, AMR 2, SAS 2 | yes for the class: non-permissive 4qA [9] and 4A161L (6) [47]; not described: 10 of the other 16 carry names of permissive haplotypes |
| P10 window (4B163/10B161T D4F104S1 sequence with a 159-bp SSLP) on a 4q35 4-type array | 13 (11 in restricted census) | AFR only (restricted census: 11/114 vs 0/283; corrected P = 3.8 × 10<sup>-5</sup>) | no: window absent from the published map |
| 10q26-type end on an acrocentric short arm | 10 contigs (9 haplotypes, 8 individuals) | AFR only (restricted census: corrected P = 0.025) | no at sequence level; acrocentric material on 10q known cytogenetically [45] |
| Hybrid array | 18 (4q35 13, 10q26 5) | AFR enriched (restricted census: 12/15 haplotypes; corrected P = 2.0 × 10<sup>-3</sup>) | yes: 4A166H, 10A166H [17, 20, 42] |
| 4-type array at 10q26 | 27 (23 in restricted census) | SAS enriched (restricted census: 11/68 vs 11/329; corrected P = 0.013) | yes: 10B161T, 10A176T [20] |
| 10-type array at 4q35 | 1 (NA20799_hap2) | — | yes, as translocated arrays [43, 44] |
| Arrays in cis | 24 complete ends (12 spacer assembled; 12 across an assembly gap) | more frequent in AFR (restricted census; not significant after correction) | yes: in cis duplications [14, 15] |
| Complete name never published | 13 (restricted census) | not enriched (P = 0.21) | no |
| qB allele with a full-length DUX4 open reading frame and AATAAA outside pLAM | 1 (HG00544_pat) | — | no |

Ends are placed ends of the full census unless stated. P values: two-sided Fisher's exact test of one superpopulation against the other four, Bonferroni-corrected over 50 comparisons. Data: Additional file 3: Data S8, S9, S11–S13, S15 and S16.

Hybrid arrays illustrate why their definition matters. By our array-wide criterion of more than 25% units of the minority type, 13 of 461 placed 4q35 ends (2.8%) carried a hybrid array: 1 of 59 EUR haplotypes (1.7%) and 11 of 140 AFR haplotypes (7.9%). Nine of the 13 received the haplotype name 4A166H. The names 4A166H and 4A166Hi instead reflect restriction structure and can be assigned when even a single unit has the pattern of the other type. Together, those names occurred at 65 of 461 4q35 ends (14.1%), including 4 of 59 EUR and 45 of 140 AFR haplotypes (6.8% and 32.1%, respectively). Under our array-wide criterion, 55 of these 65 arrays were still classified as 4-type. Published frequencies for 4A166H alone were approximately 4% of European and 19.2% of Yoruba [20]; those figures should be read alongside, rather than equated with, the combined 4A166H/4A166Hi frequencies reported here. Hybrid arrays were enriched in AFR haplotypes (restricted census: 12 of the 15 haplotypes carrying one; corrected P = 2.0 × 10⁻³; Fig. 4a), consistent with the higher reported frequency of 4A166H in Yoruba than in European samples [20]. Different departures from the usual correspondence between sequence and chromosome thus have a different distribution in human populations.

### What do proximal markers and haplotype names reveal?

We assigned allele names according to the established nomenclature, which combines chromosomal location, distal-end type, proximal SSLP length and the restriction pattern of the array [8, 20] (Fig. 4b; Additional file 3: Data S9 and S10). We could then test the information supplied by the proximal sequence alone against the independently assembled allele. Where it made an unambiguous prediction, its A/B designation agreed with the observed distal end in 405 of 407 alleles of the restricted census, and its chromosome designation agreed with the assembled location in 526 of 527. Thus, the proximal markers usually predicted the chromosome and distal-end class correctly.

That agreement does not mean the proximal sequence describes the array beyond it. At 10q26, it identified chromosome 10 haplotypes without revealing that some carried 4-type repeat units. It also could not determine whether an array was hybrid or whether several arrays occurred *in cis*. Those properties require examination of the arrays themselves and have historically been detected by restriction mapping and molecular combing [14, 15, 42]. Two additional positions within the proximal window (window positions 2,373 and 2,989), outside the previously defined D4F104S1 positions, agreed with 4-type versus 10-type array composition in all 772 ends tested (restricted census); because the two positions were selected on these same ends, this agreement is in sample. They could therefore serve as sequence-based markers of array type, subject to further validation (Additional file 1: Supplementary Note 4; Fig. S4).

A complete haplotype name could be assigned to 728 of the 797 reconstructed ends in the restricted census for which this analysis was attempted. Of these, 690 received a previously reported name. The remaining 38 comprised 25 alleles with multiple arrays *in cis*, for which the nomenclature has no category, and 13 with a previously unreported name. The frequency of previously unreported names did not differ detectably between AFR and other superpopulations (6 of 203 versus 7 of 517; *P* = 0.21).

A familiar name did not always identify the same proximal sequence described for that name. Among ends of the restricted census whose proximal window could be compared with the published sequence of their name, the SSLP and D4F104S1 sequence differed from the reported sequence in 27 of 173 AFR ends (15.6%) and 8 of 494 ends from other superpopulations (1.6%; Fisher’s exact test, *P* = 9.6 × 10⁻¹¹). Fifteen of the 27 AFR alleles were named 4A161: their SSLP had the reported length but a different composition of CA repeats, a difference that sizing alone would not detect. Eight carried the P10 window described below (Additional file 3: Data S9). Consequently, agreement with a haplotype name based on measured markers should not automatically be taken as identity of the entire underlying sequence.

### Exceptions to the commonly assumed allele configurations

Reconstructing alleles in their chromosomal context allowed us to identify configurations that proximal markers or conventional haplotype names do not fully describe (Table 3; Fig. 4a). Several of them were confined to or enriched in AFR haplotypes, the most diverse superpopulation of the study set. This matters for marker-based interpretation: besides the exchanges between the subtelomeres described above, recombination between D4Z4 and more distant linked markers at 4q35 has been reported [12].

#### Proximal markers did not always correspond to a previously described haplotype sequence

Eleven 4q35 alleles in the restricted census, all in AFR haplotypes (11 of 114 versus 0 of 283 elsewhere; corrected *P* = 3.8 × 10⁻⁵), carried the same previously unreported combination of proximal markers. We call it the P10 window: its D4F104S1 marker sequence matches that reported for 4B163 and 10B161T, whereas its SSLP measures 159 bp, one CT repeat shorter than the SSLP of 10B161T. All 11 alleles carried 4-type arrays. The nine with an assembled distal end had a permissive distal configuration and arrays of 17–40 units. The D4F104S1 sequence alone therefore does not uniquely identify the chromosome carrying an array: it occurs here with 4-type arrays at 4q35 and also in 10B161T alleles carrying 4-type arrays at 10q26. This distribution is compatible with previously described exchanges between the subtelomeres [18, 20, 43], although these assemblies do not establish when an exchange occurred.

P10 accounts for 8 of the 27 AFR ends whose proximal window differed from the published sequence of their name (restricted census; a second denominator is given in Additional file 1: Supplementary Note 4). A recognizable name therefore does not always imply the proximal sequence originally associated with it.

#### Some chromosome ends had an unexpected location

Eight individuals (nine haplotypes), all AFR, carried a 10q26-type end joined to the short arm of an acrocentric chromosome. These ends shared the same junction, and in each haplotype the 10q26 end was also assembled separately (Additional file 3: Data S11). The acrocentric-associated end therefore represents additional terminal material rather than the only observed 10q26 end of that haplotype. To our knowledge, this arrangement has not previously been resolved at sequence level. Cytogenetics has described related configurations: acrocentric satellite material on the end of 10q [45], and acrocentric material joined to the end of chromosome 4 with loss of distal 4q35 [46].

#### Distal-end labels did not always predict the PAS configuration

Twenty-two 4qA alleles lacked a PAS at the canonical pLAM position. Non-permissive 4qA variants with ATCAAA at that position or without the pLAM region have been described [9]. Six of the 22 were the known long variant 4A161L. In these assemblies, their ATTAAA motif lay 245 bp downstream of the stop codon of a shorter reading frame, outside the canonical position scored here. These six should therefore be distinguished from alleles lacking a nearby strong PAS: 4A161L is a reported PAS-bearing variant capable of producing full-length DUX4 transcripts [47].

The other 16 4qA alleles had no strong-tier polyadenylation hexamer (AATAAA or ATTAAA) within 1 kb of the stop codon; seven carried ATCAAA at the pLAM position. Nevertheless, ten received haplotype names conventionally considered permissive: four 4A161, four 4A159 with arrays *in cis*, and two 4A166H. Nine of these ten occurred in AFR haplotypes (Additional file 3: Data S9 and S12). Conversely, one 4qB allele, HG00544_pat, had a full-length *DUX4* open reading frame in its terminal unit and an AATAAA motif 989 bp downstream of the stop codon, outside pLAM (Table 4). These are sequence configurations: the presence of an open reading frame and a candidate PAS does not by itself demonstrate production of a stable transcript.

**Table 4.**
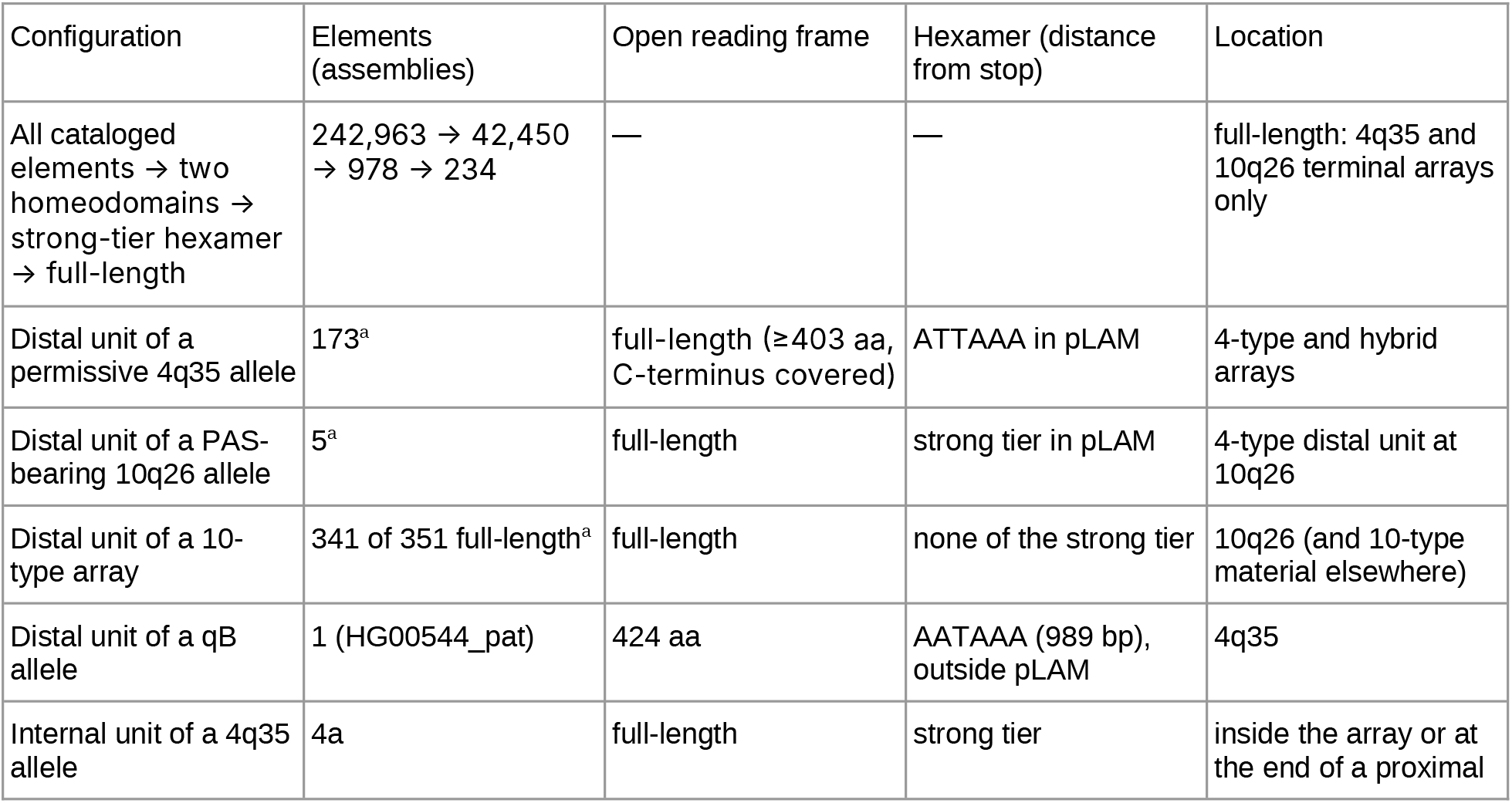
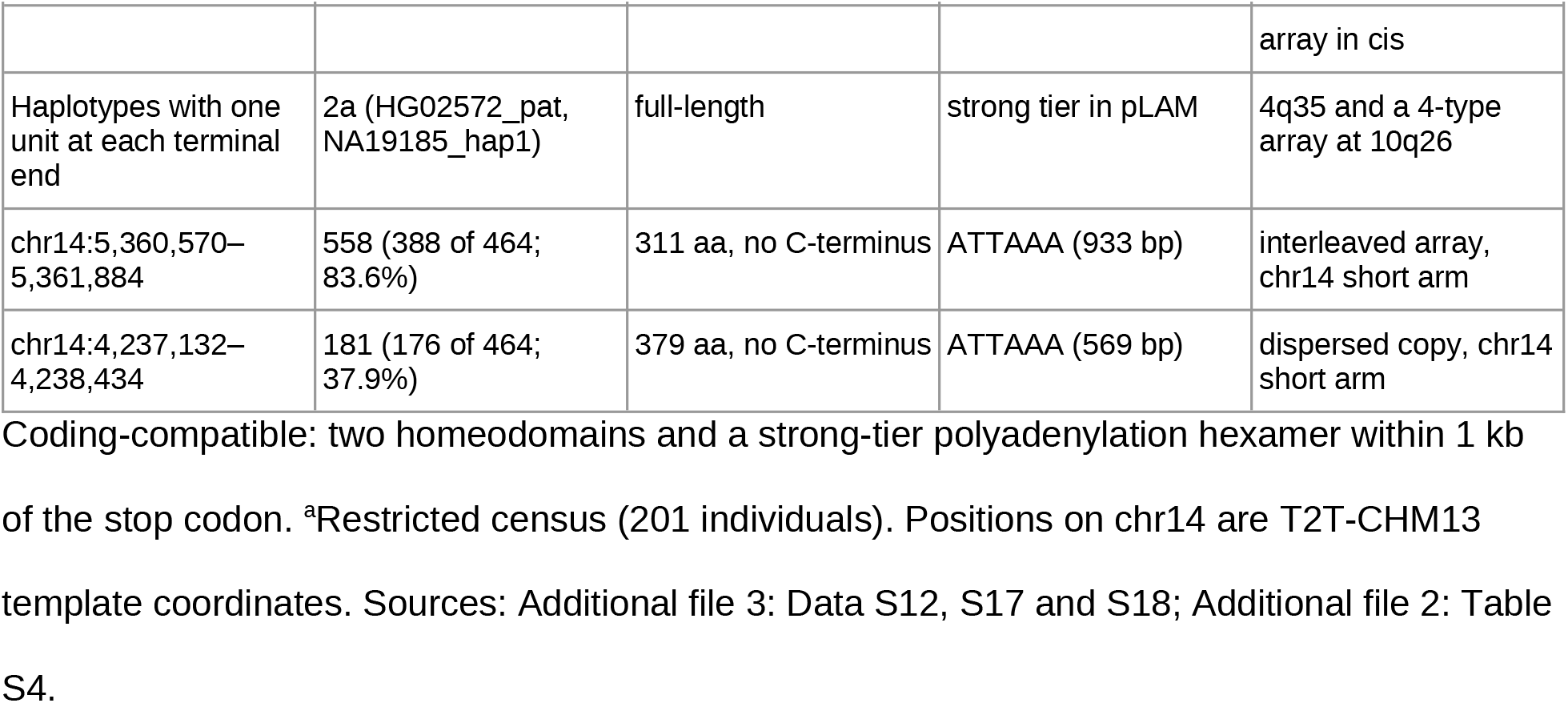
Configurations compatible with DUX4 coding across the human catalog.

| Configuration | Elements (assemblies) | Open reading frame | Hexamer (distance from stop) | Location |
|---|---|---|---|---|
| All cataloged elements → two homeodomains → strong-tier hexamer → full-length | 242,963 → 42,450 → 978 → 234 | — | — | full-length: 4q35 and 10q26 terminal arrays only |
| Distal unit of a permissive 4q35 allele | 173<sup>a</sup> | full-length (≥403 aa, C-terminus covered) | ATTAAA in pLAM | 4-type and hybrid arrays |
| Distal unit of a PAS-bearing 10q26 allele | 5<sup>a</sup> | full-length | strong tier in pLAM | 4-type distal unit at 10q26 |
| Distal unit of a 10-type array | 341 of 351 full-length<sup>a</sup> | full-length | none of the strong tier | 10q26 (and 10-type material elsewhere) |
| Distal unit of a qB allele | 1 (HG00544_pat) | 424 aa | AATAAA (989 bp), outside pLAM | 4q35 |
| Internal unit of a 4q35 allele | 4a | full-length | strong tier | inside the array or at the end of a proximal array in cis |
| Haplotypes with one unit at each terminal end | 2a (HG02572_pat, NA19185_hap1) | full-length | strong tier in pLAM | 4q35 and a 4-type array at 10q26 |
| chr14:5,360,570–5,361,884 | 558 (388 of 464; 83.6%) | 311 aa, no C-terminus | ATTAAA (933 bp) | interleaved array, chr14 short arm |
| chr14:4,237,132–4,238,434 | 181 (176 of 464; 37.9%) | 379 aa, no C-terminus | ATTAAA (569 bp) | dispersed copy, chr14 short arm |

Coding-compatible: two homeodomains and a strong-tier polyadenylation hexamer within 1 kb of the stop codon. <sup>a</sup>Restricted census (201 individuals). Positions on chr14 are T2T-CHM13 template coordinates. Sources: Additional file 3: Data S12, S17 and S18; Additional file 2: Table S4.

Multiple arrays *in cis* added a further structural exception. Such alleles were more frequent in AFR haplotypes at both loci (restricted census), although neither enrichment remained significant after correction. At each locus, arrays *in cis* shared a recurrent spacer—15.7 kb at 4q35 and 19.4 kb at 10q26. The spacers were assembled without gaps in some individuals and recurred with the same junction in others, supporting recurrent configurations at the loci. However, 12 of the 24 complete ends classified as having arrays *in cis* contained an assembly gap at the junction. Their observed frequency should therefore be regarded as an upper bound until those junctions are independently resolved (Fig. 3b; Additional file 1: Supplementary Note 3; Additional file 3: Data S13).

### Array length and short permissive alleles

We next examined array length using single-array alleles assembled on one contig in the restricted census, so that the repeat count was exact. Arrays of ten or fewer units occurred in 6 of 138 permissive alleles at 4q35 (4.3%), 11 of 155 qB alleles at 4q35 (7.1%) and 62 of 281 alleles at 10q26 (22.1%; Fig. 3c). Relative to 10q26, short arrays were less frequent among both permissive alleles (Fisher’s exact test, odds ratio (OR) = 0.16, *P* = 9.2 × 10⁻⁷) and qB alleles (OR = 0.27, *P* = 4.5 × 10⁻⁵). The two 4q35 groups did not differ detectably from each other (*P* = 0.45). The lower frequency of short arrays among permissive 4q35 alleles had the same direction in all five superpopulations, with no evidence that its magnitude differed among them (Mantel–Haenszel OR = 0.19, *P* = 8.9 × 10⁻⁵; Breslow–Day *P* = 0.50). It also held when “short” was defined as eight or six units (Additional file 1: Supplementary Note 5; Figs. S5 and S6).

The overall distribution of array lengths nevertheless varied among superpopulations at both 4q35 (Kruskal–Wallis test, ε² = 0.12, *P* = 9.2 × 10⁻⁸) and 10q26 (ε² = 0.13, *P* = 2.4 × 10⁻⁸; restricted-census alleles of exact size). EAS alleles had the smallest medians at both loci, 19 units at 4q35 and 15.5 at 10q26. The median 4q35 allele was longer than the median 10q26 allele in every superpopulation except AFR, where both medians were 26 units (Additional file 1: Supplementary Note 5; Additional file 3: Data S6). Variation in these length distributions is consistent with the difference in juxtaposed-copy number per individual reported above; it does not contradict the observation that short arrays were more frequent at 10q26 within each superpopulation.

Six alleles combined a permissive distal configuration with an array of ten or fewer units, the genetic configuration associated with FSHD1. All six had eight to ten units, were completely assembled chromosome ends and carried a full-length *DUX4* open reading frame in the distal repeat unit (Table 4). They occurred in 3.0% of the 201 individuals in the restricted census (95% CI 1.4–6.4%), or up to 4.0% (2.0–7.7%) if two additional permissive alleles whose repeat counts are only lower bounds are included. Previous studies likewise found short permissive alleles among unaffected individuals: 1.3% carried a 4–8-unit allele on the permissive 4A161 haplotype [13], and 1–3% of Europeans carried an 8–10-unit array on a permissive haplotype [47]. Our estimate for alleles of eight to ten units is of the same order. These assemblies add the sequenced configuration of each allele, not a revised frequency, and do not establish whether their carriers had FSHD: the individuals were sampled from populations and were not clinically assessed for the disease in this analysis.

### Configurations compatible with DUX4 coding are confined to the terminal arrays, and shorter two-homeodomain frames recur on chromosome 14

Having reconstructed the 4q35 and 10q26 terminal arrays, we screened the entire D4Z4-like catalog to determine whether elements elsewhere in the genome combine a full-length *DUX4* open reading frame (ORF) with a nearby polyadenylation signal. We first identified ORFs containing two homeodomains aligned to non-overlapping segments [48] and a strong-tier polyadenylation hexamer (*AATAAA* or *ATTAAA*) within 1 kb of the stop codon. We then classified an ORF as full-length if it encoded at least 403 amino acids, corresponding to 95% of the 424-aa reference, and covered the C-terminal region required for transcriptional activation, including residues 327–424 and 405–424 [49–51] (Methods).

These criteria identify sequence configurations with coding potential; they do not establish that an RNA or protein is produced.

Of the 242,963 cataloged elements, 42,450 contained an ORF with two homeodomains. Only 978 of these also had a strong-tier hexamer within 1 kb of the stop codon, and 234 met the full-length ORF criterion (233 in HPRC assemblies and one in T2T-CHM13; Table 4; Additional file 3: Data S17). Nevertheless, full-length ORFs occurred in distal units even when the canonical pLAM signal was absent: they were found in 393 of 407 10-type distal units and 190 of 194 4q35 qB distal units in the full census (Additional file 3: Data S12 and S17).

Full-length ORFs also occurred outside terminal-array material, but without the accompanying signal. On contigs carrying no terminal-array material, we found 559 such elements on 555 contigs. All belonged to lineages other than L01, predominantly L06 (289 elements) and L07 (268), and none had a strong-tier hexamer within 1 kb of its stop codon (Additional file 3: Data S17). Thus, all 234 elements combining a full-length ORF with a strong-tier hexamer occurred in terminal-array material: 210 in alleles assigned to 4q35 or 10q26, 23 in terminal-array fragments that could not be assigned to an allele, and one in T2T-CHM13 (Additional file 3: Data S17).

### The downstream signal distinguishes the configurations of terminal alleles

In the restricted census, 201 of the 233 HPRC elements combined a full-length ORF with a strong-tier hexamer. Of these, 178 were distal repeat units of PAS-bearing alleles: 173 at 4q35 and five at 10q26. The remaining 23 candidates comprised one qB distal unit (HG00544_pat), four internal units of 4q35 alleles, and 18 units in terminal-array material whose assignment to an allele remained ambiguous. Two of the four internal units were the last units of proximal arrays in alleles with multiple arrays *in cis*. Two haplotypes, HG02572_pat and NA19185_hap1, each carried a PAS-bearing full-length distal unit at both 4q35 and 10q26; in each case, the 10q26 unit belonged to a 4-type array (Additional file 1: Fig. S7; Additional file 3: Data S12).

The 10-type arrays show why the ORF and the downstream signal must be considered separately. Of the 351 ends in the restricted census whose distal array was 10-type, 341 had a distal unit with a full-length ORF and complete C-terminal coverage. None, however, carried a strong-tier hexamer in pLAM or elsewhere within 1 kb of the stop codon. Across the catalog, a strong-tier hexamer occurred in only one of 10,499 L01.s01 elements with two homeodomains, compared with 222 of 12,364 elements in the other L01 sub-lineages. That single L01.s01 element was the 422-aa distal unit of a permissive hybrid array at 4q35 (NA19700_hap2, 4A166H): its repeat-unit sequence was assigned to L01.s01, and carried the BlnI site but not the XapI site, the 10-type restriction pattern, while its downstream pLAM carried the 4-type *ATTAAA* hexamer. Conversely, each of the five PAS-bearing 10q26 ends of the restricted census (six in the full census) terminated in a unit from a 4-type sub-lineage, one within a hybrid array (Additional file 3: Data S12). The sequence class of a repeat unit therefore does not, by itself, establish whether its downstream region supplies a PAS.

Our screen did not require the hexamer to occupy the canonical position in pLAM. Nevertheless, among the 184 PAS-bearing ends of the restricted census (179 at 4q35 and five at 10q26), it lay within the pLAM interval in 183 and only 4 bp proximal to that interval in the remaining end. The sequence-based screen thus agreed with the permissivity assignments used in genotyping without revealing a substantial additional group of signals at other positions. Neither the screen nor its alternative-tier extension recovered DUX4c, by design (Additional file 1: Supplementary Note 6). The inverted copy proximal to each 4q35 array contains an ORF for a 374-aa protein identical to DUX4 over its first 342 residues, including both homeodomains [40], but none of its 442 copies had a qualifying strong- or alternative-tier hexamer within 1 kb of the stop codon (Additional file 3: Data S18). *DUX4c* mRNAs appear to be polyadenylated without a canonical signal [40].

### Shorter two-homeodomain ORFs with a hexamer recur on chromosome 14

The absence of a full-length candidate outside terminal-array material does not mean that other D4Z4-like loci lack both homeodomains or a nearby hexamer. Among the 978 D4Z4-like elements with two homeodomains and a nearby strong-tier hexamer, 234 met our full-length *DUX4* ORF criterion as described above. The other 744 had shorter ORFs. Four of these 744 placed on the chromosome 4 terminal array of the T2T-CHM13 template (Additional file 1: Supplementary Note 6); the remaining 740 were assigned to three positions on the chromosome 14 short arm (Table 4; Additional file 3: Data S18).

Of these 740 chr14 elements, 558 were assigned to chr14:5,360,570–5,361,884, a position within an interleaved array. They occurred in 388 of the 464 assemblies (83.6%). The modal ORF length was 311 aa, and the most frequent hexamer configuration was *ATTAAA* 933 bp downstream of the stop codon. Another 181 elements were assigned to a dispersed-copy position at chr14:4,237,132–4,238,434. They occurred in 176 assemblies (37.9%), had a modal ORF length of 379 aa, and most frequently carried *ATTAAA* 569 bp downstream of the stop codon. A third position, within an interleaved array, held a single element.

These coordinates are positions on the T2T-CHM13 template used to group corresponding elements from different assemblies, so per-individual copy number at them is not measured; ORF lengths and hexamers are the most frequent values in each group. The chr14 ORFs contain both homeodomains but lack the C-terminal region required for full-length DUX4 transcriptional activation. They could represent shorter members of the wider DUX family [33], although their sequences alone do not establish that they are expressed (Additional file 1: Supplementary Note 6; Fig. S8).

### D4Z4-like array architecture and chromosome location across primates Two array architectures recur across apes

In humans, D4Z4-like copies form *juxtaposed* arrays, whose repeat units are closely adjacent, and *interleaved* arrays, whose units are separated by longer intervening sequences. To examine whether this arrangement is exclusive to our species, we compared T2T-CHM13 [28] with 24 assemblies representing 13 non-human primate species and the Philippine colugo (*Cynocephalus volans*), a non-primate outgroup. The comparison included haplotype-resolved genomes of six ape species [37] (Fig. 5).

**Figure 5.**
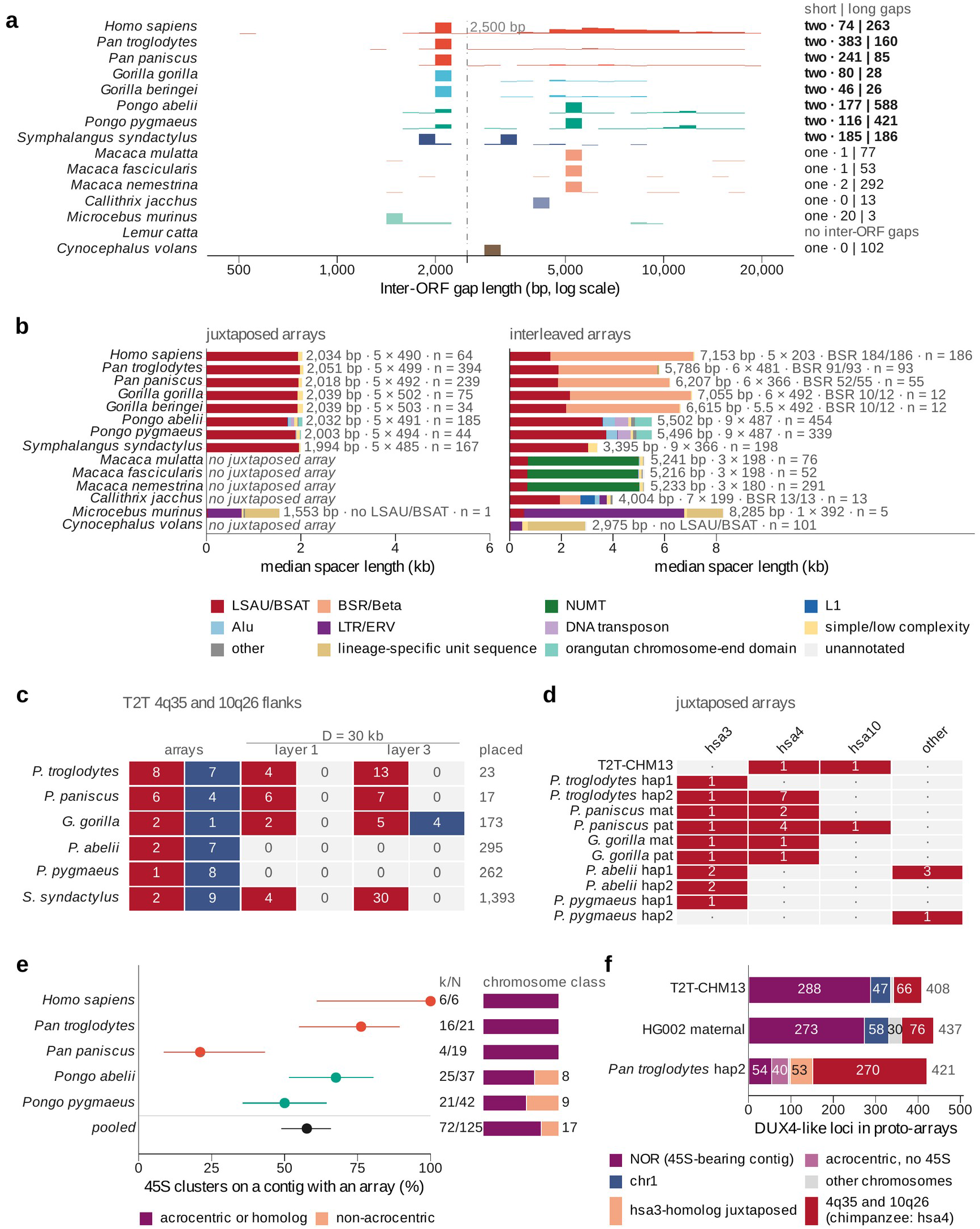
D4Z4-like array architectures across primates and their location on rDNA-bearing chromosomes. **(a) Inter-ORF gaps (between consecutive DUX4-like ORFs) within arrays**, per species, on a log axis; each row is scaled to its maximum. Dashed line, 2,500 bp. At right, the number of spacing components (Table 6) and the gaps at or below | above 2,500 bp. **(b)** Median inter-ORF spacer length in juxtaposed (left) and interleaved (right) arrays. Segments: base-pair share of each annotation component (three-layer annotation; Methods). Labels: median spacer length; median LSAU/BSAT units per spacer × median unit length; spacers with a BSR/Beta element (k/n); number of spacers (n). **(c)** Projection of the 30-kb flanks of the T2T chr4 and chr10 arrays onto one assembly per ape species, in the human-to-ape direction only. Left: juxtaposed (red) and interleaved (blue) arrays in that assembly. Middle: placements at vicinity distance D = 30 kb, by reach layer and array class. In layer 1 an array lies between the projected flanks and both flanks are within D of it; in layer 3 only one flank is within D. Right: all placements. Other values of D are in Additional file 3: Data S19. **(d)** Juxtaposed arrays by human-homolog chromosome in T2T-CHM13 and in each great-ape haplotype whose contigs carry a homolog name. **(e)** Percentage of candidate 45S clusters on contigs of at least 10 Mb that share a contig with a classified array, with Wilson 95% confidence intervals and k/N; co-occurring clusters are split by chromosome class (acrocentric or homolog of a human acrocentric vs other chromosomes; Additional file 3: Data S20). Species passing the three filters of Methods are shown; the association is positional only. **(f)** DUX4-like loci in proto-arrays by chromosome class in T2T-CHM13, the HG002 maternal haplotype and chimpanzee haplotype 2. Totals at bar ends. rDNA contact of D4Z4 districts is shown in Additional file 1: Fig. S11.

The repeat lengths and spacing thresholds defined in humans might not apply directly to other species. We therefore measured the inter-ORF gaps, the distances between consecutive DUX4-like ORFs, and classified an array as juxtaposed when at least half of these gaps were 2,500 bp or shorter. This cross-species rule recovered the classification of every human array (Methods). Two spacing regimes were present in all eight ape taxa examined, including humans; each species outside the apes showed only one regime (Fig. 5a; Additional file 2: Table S5). In non-human apes, distances in the shorter regime were most often 2,000–2,099 bp, matching the medians of the T2T-CHM13 juxtaposed arrays at chr4 (2,022 bp) and chr10 (2,041 bp); we therefore treated this regime as the counterpart of the human juxtaposed architecture.

Repeat orientation provided a second distinction between the architectures. All copies lay on the same strand in each of the 1,157 juxtaposed HPRC arrays, whereas most interleaved arrays carried copies on both strands (Additional file 3: Data S3). Across species, no juxtaposed array contained an inverted DUX4-like ORF (0 of 43), against 12 of 118 interleaved arrays (Additional file 1: Supplementary Note 7; Fig. S9).

We next asked whether arrays with similar spacing also shared the sequence between consecutive ORFs, the inter-ORF spacer. In all eight ape taxa, the inter-ORF spacer associated with the juxtaposed regime measured approximately 2.0 kb and contained five annotated LSAU/BSAT units of 485–503 bp (LSAU/BSAT and BSR/Beta are repeat families of the Dfam library; Methods). None of its 1,202 copies contained a BSR/Beta element (Fig. 5b; Additional file 1: Supplementary Note 7; Additional file 2: Table S6). Short spacing alone did occur outside apes: the gray mouse lemur (*Microcebus murinus*) had arrays meeting the juxtaposed spacing criterion. Their spacers, however, almost never contained an LSAU/BSAT unit (1 of 15 spacers). Thus, it was the combination of spacing and spacer composition that distinguished the ape arrays. The inter-ORF spacers of interleaved arrays showed a different evolutionary pattern. They retained an LSAU/BSAT component, while their other sequences differed among lineages. In the Sumatran orangutan (*Pongo abelii*), Bornean orangutan (*P. pygmaeus*) and siamang (*Symphalangus syndactylus*), an interleaved spacer contained nine LSAU/BSAT units. In humans and other African apes, BSR/Beta predominated; it was present in 184 of 186 human spacers. In macaques (*Macaca nemestrina*, *M. mulatta* and *M. fascicularis*), much of the spacer consisted of inserted mitochondrial DNA. Nevertheless, every interleaved spacer examined in humans, other apes, macaques and the common marmoset (*Callithrix jacchus*) contained at least one LSAU/BSAT unit.

To ask whether the juxtaposed arrays also occupied corresponding genomic regions, we mapped the 30-kb flanks of the T2T-CHM13 chr4 and chr10 arrays onto one assembly from each of six ape species (Methods). Of 2,163 flank placements, 16 placed the flanks on opposite sides of a juxtaposed array in chimpanzee (*Pan troglodytes*), bonobo (*Pan paniscus*), western lowland gorilla (*Gorilla gorilla gorilla*) or siamang. None enclosed an interleaved array, although those assemblies contained 36 interleaved arrays and 21 juxtaposed arrays (Fig. 5c; Additional file 1: Supplementary Note 8; Additional file 3: Data S19). In bonobo, chimpanzee and western lowland gorilla, the best placements of both flank pairs enclosed a juxtaposed array; in siamang, only lower-ranked placements did. In the two orangutans, an array was associated with the flanks only when the allowed distance was extended to 100 kb.

Corresponding genomic context did not mean that every array position had been retained in humans. A juxtaposed array lay on the homolog of human chromosome 3 in all five great-ape taxa examined, whereas human chr3 had no such array (Fig. 5d). T2T-CHM13 chr3 retained two isolated, complete D4Z4-like copies. The bonobo chr3-homolog array mapped to a human chr3 interval (75,645,855–75,729,202) containing one of those copies, consistent with loss of the array in the human lineage. Together, spacing, spacer composition and flanking context are three separable lines of evidence against an independent origin of the juxtaposed architecture in each ape lineage. They establish corresponding architecture and genomic context, but not one-to-one orthology of every array; the chr3 comparison suggests that individual array locations have changed.

### Interleaved D4Z4-like arrays occur on rDNA-bearing chromosomes in apes

In humans, interleaved arrays are concentrated on the short arms of acrocentric chromosomes, which carry the ribosomal DNA (rDNA), although some also occur on chr1 at the pericentromeric heterochromatin. We asked whether interleaved arrays are associated with rDNA-bearing chromosomes in other apes. To make the comparison, we annotated 45S rDNA *de novo* in each assembly and counted how often an rDNA cluster and a classified D4Z4-like array occurred on the same contig. We restricted this analysis to five species with at least five candidate 45S clusters on contigs of 10 Mb or longer and at least five classified arrays (Methods).

The association was found in each of these species, although its frequency varied. A D4Z4-like array shared a contig with 6 of 6 rDNA clusters in humans, 16 of 21 in chimpanzee, 25 of 37 in Sumatran orangutan and 21 of 42 in Bornean orangutan. In bonobo, the number was 4 of 19; most of its acrocentric homologs carried no classified array (Fig. 5e; Additional file 3: Data S20). These counts describe co-occurrence on a contig; they do not measure the distance between an array and an rDNA cluster or whether the two regions contact one another in the nucleus.

T2T-CHM13 shows which human arrays contribute to this association. In this comparison, arrays are built from DUX4-like ORFs, which gives 28 interleaved and 2 juxtaposed arrays in T2T-CHM13, against 36 and 2 arrays of D4Z4-like copies (Methods). All 24 interleaved arrays on acrocentric chromosomes were on chromosomes carrying a detected 45S rDNA cluster. The four interleaved arrays on chr1 and the two juxtaposed arrays on chr4 and chr10 were on chromosomes without a detected 45S cluster (Additional file 1: Fig. S10). The human association therefore concerns the interleaved arrays on rDNA-bearing acrocentric chromosomes, rather than every interleaved array.

The orangutans show why the rDNA-bearing chromosome is more informative here than the acrocentric chromosome. Of the 46 rDNA clusters sharing a contig with a D4Z4-like array in the two orangutans, 17 lay on homologs of human chromosomes 2a, 2b, 9, 18 or Y. This distribution agrees with cytogenetic evidence that orangutan rDNA occupies more chromosome pairs than in African apes, including homologs of human chromosomes 2, 9 and 18 [52] (Fig. 5e). Across the apes examined, interleaved arrays therefore follow the chromosomes that carry nucleolar organizer regions (NORs), even when those chromosomes are not the counterparts of human acrocentrics.

### rDNA contact patterns differ among regions containing D4Z4-like arrays

Finding interleaved D4Z4-like arrays on rDNA-bearing chromosomes does not establish whether those arrays contact rDNA in the nucleus. The question has a history: the proximity of acrocentric D4Z4-like repeats to rDNA led to the proposal that 4q35 might associate with the nucleolus [25]. Subsequent imaging instead placed 4q35 predominantly at the nuclear periphery, while reporting nucleolar associations for 10q26 and many D4Z4 signals outside 4q35. The 1q12 region has also been observed near nucleoli, although its D4Z4-like arrays were not examined individually [53–56]. In the assemblies analyzed here, the median distance from a 45S rDNA cluster to the nearest D4Z4-like array was 385 kb in humans, but 1.9–9.8 Mb in the other apes. Loci that are close in the genome contact each other more often, so arrays that share a chromosome with a 45S cluster are expected to contact rDNA. We therefore asked whether the arrays also differ in their spatial contact with rDNA, using public chromatin-contact data from human and chimpanzee cell lines. We measured contacts for each array together with its flanking region, so the results describe the array-containing region, rather than contacts made specifically by the repeat sequence (Methods; Additional file 1: Supplementary Note 9; Fig. S11; Additional file 3: Data S21).

In HG002 Pore-C data, regions containing interleaved arrays on NOR-bearing short arms showed 7.8- to 8.0-fold more rDNA contacts than the chromosome-wide background (FDR < 0.001). They did not contact rDNA detectably more often than other regions on the same short arms (Mann–Whitney *P* = 0.11). Thus, their elevated contact frequency appeared to reflect the behavior of the NOR-bearing arms on which they lie. Regions containing the interleaved arrays on chr1 also showed elevated rDNA contacts (4.1- to 5.2-fold over the chr1 background; FDR < 0.001). The 4q35 and 10q26 terminal-array regions showed a much smaller enrichment, 1.29-fold over their respective chromosome backgrounds (FDR = 0.025), detected in Pore-C data only. This weak signal is consistent with previous imaging observations [53, 57] and allows both terminal loci to be compared quantitatively with the interleaved-array regions.

The broad contrast was also present in chimpanzee data. Regions containing interleaved arrays on NOR-bearing chromosomes showed 5.1-fold enrichment for rDNA contacts (FDR < 0.001), compared with 1.7-fold for juxtaposed arrays on the homolog of human chromosome 4 (FDR = 0.032). One juxtaposed-array region stood out: the array on the homolog of human chromosome 3, which is chimpanzee chr2 and has been lost as an array in humans (Fig. 5d), showed 3.1-fold enrichment (FDR = 0.022). Array architecture therefore did not appear to determine contact frequency on its own, suggesting that chromosomal context may also contribute.

Most D4Z4-like sequence in T2T-CHM13 belongs to the interleaved class on NOR-bearing arms: of 408 DUX4-like loci within arrays, 288 lie on these short arms, against 66 in the 4q35 and 10q26 arrays, 47 on chr1 and 7 elsewhere(Fig. 5f). The contact data therefore describe most of the family. In both human and chimpanzee, regions containing these interleaved arrays were strongly enriched for rDNA contacts, but no more than the surrounding short arms. This pattern is compatible with proximity to nucleoli; the current data cannot establish whether the D4Z4-like arrays themselves make those contacts or locate them precisely within the nucleus. Resolving contacts made by the repeats will require data that can distinguish whole arrays from their flanking sequences.

## Discussion

For more than three decades, the genetics of FSHD has rested on the analysis of the two subtelomeric regions at 4q35 and 10q26. Progressively, indirect measurements of the D4Z4 repeat number obtained from restriction fragment sizing, usage of markers in the proximal region and, more recently, from reads anchored to a reference [11, 20, 23] constituted the basis for FSHD diagnostics. Over the years this approach has revealed several inconsistencies: people with FSHD without a short D4Z4 array at 4q35, reduced penetrance of contracted alleles, and marked clinical heterogeneity within FSHD families, including non-FSHD phenotypes [13]. In this context, analysis of healthy subjects from the general population has shown that the configuration regarded as diagnostic, a 1–10-unit D4Z4 array on a 4qA haplotype with the pLAM PAS, is frequent [13, 47]. Short permissive alleles are carried by 1–3% of healthy individuals [13, 47], whereas FSHD affects 4–12 per 100,000 [1, 2]: the 4q35 sequence configuration regarded as causal is roughly 80 to 750 times more common than the disease. Explaining this gap requires reading the locus in larger and more diverse populations, which the HPRC assemblies now allow at sequence level.

Here we used 464 human assemblies, the 463 HPRC haplotypes and T2T-CHM13, together with near-complete primate genomes, to describe D4Z4 as a family and to read the two loci within it. To our knowledge, this is the first analysis to reconstruct the 4q35 and 10q26 loci at sequence level in every haplotype of a population panel, 920 terminal alleles in all. Four observations emerge:

- First, the 4q35 and 10q26 arrays hold only a minority of the D4Z4-like copies of a human haplotype, yet differ from all other D4Z4-like arrays in unit type, inter-ORF sequence and compositional homogeneity (Table 1; Fig. 5b).

- Second, the configurations assumed by current D4Z4 genotyping held for 93–97% of complete single-array ends, but with exceptions, and neither these nor allele size were uniform across populations (Tables 2–5; Fig. 4).

**Table 5.** Assumptions of current D4Z4 genotyping and what the pangenome assemblies show.

| Assumption | Evidence here | Alleles affected | Consequence |
|---|---|---|---|
| Reads or fragments containing D4Z4 derive from 4q35 or 10q26 | Median haplotype: 400 interleaved against 53 juxtaposed copies; in the control assemblies, 900 of 1,083 core-spanning copies lie outside 4q35 and 10q26 (Table 1) | All samples | Selection by D4Z4 content alone draws mostly on other loci; locus-specific anchors are required |
| The repeat type identifies the chromosome | 27 4-type arrays at 10q26; 1 10-type array at 4q35; 18 hybrid arrays (Table 3) | 47 of 920 placed ends carry material of the other locus (Table 2) | Typing by repeat type or restriction sites assigns these arrays to the other locus |
| The proximal window identifies a published haplotype | P10 window on 4q35 4-type arrays, all AFR (13 ends; Table 3); window differing from the published sequence of its name in 27 of 173 AFR ends against 8 of 494 elsewhere (restricted census; P = 9.6 × 10<sup>-11</sup>) | 13 P10 ends (11 in the restricted census), all AFR; 36 ends with a differing window (27 AFR) | Window-based names may stand for unpublished configurations, mostly in AFR haplotypes |
| One array per subtelomere | 24 complete ends with arrays in cis (12 assembled, 12 across a gap); 10q26-type ends on acrocentric short arms in 8 individuals (Table 3) | 24 ends; 10 contigs | Array size read as a single array may combine or split arrays; in-cis frequency is an upper bound |
| All 4qA ends carry the pLAM PAS [8, 9] | 22 4qA ends without the canonical pLAM PAS, 6 of them the 4A161L variant [47] (Table 2) | 22 ends | A qA call does not by itself establish permissivity |
| Only qA ends carry a PAS-bearing full-length unit | qB allele HG00544_pat: full-length frame with AATAAA 989 bp past the stop, outside pLAM (Table 4) | 1 end | Sequence observation; functional relevance untested |
| 10q26 alleles are non-permissive | Confirmed for 10-type distal units at 10q26 (no strong-tier PAS; ATCAAA in 308 of 314 complete single-array 10-type ends); all 6 PAS-bearing 10q26 ends end in a 4-type distal unit (Table 2) | 6 ends | Permissivity follows the distal end, not the unit type or the chromosome |
| Each D4Z4 unit encodes DUX4 [6] | Full-length frames with a strong-tier hexamer only at the terminal arrays (234 of 42,450 two-homeodomain elements); recurrent shorter frames on chr14 (Table 4) | Family-wide | Holds for the L01 terminal arrays, not for the repeat family |

Counts are for the full census of 463 HPRC haplotypes unless stated. Table 5 summarizes Tables 2–4; it reports no new analysis.

- Third, configurations compatible with full-length DUX4 were confined to the terminal arrays, and a recurrent chr14 position combines two homeodomains with a polyadenylation signal (Table 4).

- Fourth, the juxtaposed architecture is shared by apes, and the interleaved class lies on the chromosomes that carry the rDNA (Fig. 5).

The D4Z4-like material of a human haplotype is dominated by copies that the FSHD literature rarely considers: the median haplotype carries 400 copies in interleaved arrays against 53 in juxtaposed arrays, and the interleaved count ranges from 177 to 632 (Table 1; Fig. 2c). Such variation had been anticipated in 86 haplotypes [27] and is consistent with the dispersed nature of the repeat [24, 26], but had not been measured across a population at sequence resolution. Yet copy-number differences between superpopulations are robust only in the juxtaposed arrays (Fig. 2d); interleaved counts change with assembly completeness (Additional file 1: Fig. S3), so we read them as a description of diversity rather than a complete inventory.

Similarly, compositional homogeneity is a property of the terminal arrays, not of D4Z4 arrays in general (Figs. 1 and 2). In our view this might be consistent with different modes of turnover: exchange between abutting units of one sub-lineage would keep a juxtaposed array homogeneous, as observed for the arrays dominated by L01.s01, 95.4% of which contain that sub-lineage alone (Fig. 2f), whereas interleaved arrays mix lineages that each span several chromosomes, consistent with exchange between heterologous acrocentric short arms [31].

Until now, the configuration of the two loci in the general population could only be inferred from restriction fragments, hybridization probes and proximal markers. Reassuringly, without using restriction data, the HPRC assemblies reproduce what three decades of molecular studies had established: the frequency of exchanged 4q/10q material [43, 44] and of specific haplotypes [20], the restriction sites that distinguish 4q-type from 10q-type units [11, 19, 41], the arrangement of in cis duplications [14, 15], and a frequency of short permissive alleles (3.0% of individuals in the restricted census) similar to that reported in healthy individuals (1–3%) [13, 47]. Two positions in the proximal window, which predicted the array type at all 772 ends on which they were selected, could replace the restriction step that distinguishes the two unit types in genotyping assays, once validated experimentally on an independent panel (Additional file 1: Supplementary Note 4; Fig. S4; Additional file 2: Tables S7 and S8). The assemblies also show the pitfalls of rules that current D4Z4 genotyping states without exceptions (Table 5). The repeat type does not always identify the chromosome: 4-type arrays occur at 10q26 (27 arrays), a 10-type array at 4q35, and hybrid arrays at both loci. Some alleles carry two or more arrays *in cis*, and in eight individuals a 10q26-type end is joined to the short arm of an acrocentric chromosome, a configuration not previously described at sequence level. A haplotype name does not guarantee the published sequence: a new proximal marker combination occurs on permissive 4q35 alleles, and a known name can stand for a different proximal sequence. Nor does a qA call establish permissivity: 22 4qA alleles lack the canonical polyadenylation signal, ten of them with names given to permissive haplotypes, whereas six 10q26 ends carry the signal, each in a 4-type distal unit. Several of these exceptions are concentrated in African-ancestry haplotypes, 4-type arrays at 10q26 are enriched in South Asian ones, and allele size differs between superpopulations, with the shortest alleles in EAS; rules and thresholds derived largely from European samples [13, 47] therefore need validation in each population. As in earlier studies of healthy individuals [13, 47], permissive configurations are common in a population sample and should not be read as predictive of disease on their own; the HPRC donors were not assessed for FSHD.

The clinical implications of these findings extend beyond nomenclature. Adding further exceptional haplotype names would not solve the underlying problem: permissivity is inferred from features that must be assessed in the allele itself, in its chromosomal context. When one haplotype name covers alleles with different distal sequences or array structures, individuals with the same genotype may carry alleles that are not equivalent at molecular level. This heterogeneity can blur penetrance estimates and genotype–severity correlations at the population level, and can mislead prognosis for an individual patient. Sequence alone is also not enough: a full-length DUX4 ORF with a polyadenylation signal does not show whether, or how much, DUX4-FL is expressed in muscle, and assays targeting shared D4Z4 sequence may not reveal which locus a transcript came from [4, 26]. Future studies should therefore determine how often alleles labelled permissive actually carry the relevant distal sequence, whether they express DUX4-FL, and how these molecular features relate to longitudinal clinical outcomes. The diagnosis should be based on clinical findings that clearly indicate the presence of the classic phenotype attributable to FSHD, such as category A of the Comprehensive Clinical Evaluation Form [58]. From a clinical standpoint, the interpretation of molecular results should follow the “phenotype first” principle, and not the other way around. Until then, repeat length and haplotype designation alone cannot provide a reliable prediction of an individual’s disease course.Assemblies provide a sequence-level test of the assumptions used to interpret D4Z4 alleles. Southern blotting directly measures restriction-fragment size, but a qA call does not establish whether a given allele carries the canonical pLAM polyadenylation signal [11]. By resolving array size, distal sequence and configuration together, the assemblies show that 206 of 422 4q35 ends with an assembled distal end (48.8%) have a sequence-defined permissive configuration; this figure describes allele sequence, not DUX4 expression or disease risk. In this view genome assemblies might provide a refinement for complex cases rather than a first-line test. However, genome assemblies also have intrinsic limitations: an assembled array is a consensus of its reads, so mosaic alleles and collapsed arrays can go undetected or be assembled incorrectly, and fragmented assemblies leave some ends unresolved: 28 of the 463 haplotype reconstructions remained ambiguous, and 31 individuals were set aside for possible assembly or phasing errors. Read-based methods genotype 4q and 10q alleles from long reads [22, 23], avoid assembly errors and scale to clinical series, but often rest on the same assumptions (Table 5), and not every read spans the locus from the proximal marker to the distal end. The two approaches are complementary: assemblies provide reference configurations, a benchmark set of exceptions and a classification that can be applied as is to new assemblies with the released code (Table 5), and reads provide the depth and per-sample resolution needed in the clinic. To this end, we release d4z4call, a prototype command-line tool that applies the pipeline used here (copy detection, lineage calls, arrays and placement of the 4q35 and 10q26 ends, the reading of their proximal window and the haplotype names it supports, and the DUX4 coding screen) to new haplotype-resolved human assemblies, together with the census of all 242,963 D4Z4-like copies, with their lineage, array and allele assignments, as a reference for such comparisons (Methods, Software and code availability). For a patient whose molecular result is discordant with the phenotype, or whose allele carries a hybrid array, arrays in cis or a translocated array, a phased assembly of the two loci may become worth its cost as sequencing prices fall.

Current models of FSHD assume that stable DUX4 mRNA is produced from the distal unit of a permissive 4q35 array, whose pLAM supplies the polyadenylation signal, whereas 10q26 arrays lack the signal and are not a source [7, 9]. To test this at sequence level across the pangenome, we screened all 42,450 cataloged elements with two homeodomains for the configuration the model requires, a full-length DUX4 frame followed by a strong-tier polyadenylation hexamer. This configuration occurred only in terminal-array material, mostly in the distal unit of permissive 4q35 alleles (Table 4). The ORF alone is not limiting, being present in most distal units at both loci and in hundreds of elements elsewhere; what sets permissive alleles apart is the PAS. No distal unit of a 10-type array carries it, and nearly all complete single-array 10q26 ends with a 10-type array (308 of 314) have ATCAAA at that position, a single base from the permissive signal.

However, the rule has exceptions. A coding-compatible configuration also occurs in the 4-type distal unit of each of the six PAS-bearing 10q26 ends, in internal units of some 4q35 alleles, and in one qB allele. Conversely, the only 10-type unit with the hexamer is the distal unit of a hybrid 4q35 array (NA19700_hap2), and the pLAM that follows it carries the 4-type ATTAAA. Apart from the qB allele, every exception at a distal unit thus carries the 4-type hexamer in its pLAM: the potential to make stable DUX4 mRNA follows the distal end rather than the unit type or the chromosome, and calls based on chromosome and qA/qB alone would misclassify these ends. Outside the terminal array, no element combines a full length ORF with a PAS, but two-homeodomain ORFs followed by a strong-tier hexamer recur at two positions on the chr14 short arm, 2.6 and 1.5 Mb centromeric of the 45S rDNA cluster in T2T-CHM13 (Additional file 3: Data S18 and S20). The first is localized within an interleaved array and is present in 388 of 464 assemblies (modal ORF size 311 aa; PAS ATTAAA); the second is found in a dispersed copy, and occurs in 176 assemblies (modal ORF size 379 aa; PAS ATTAAA). Both ORFs are not copies of full-length DUX4 according to the current definition: their frames stop short of the C-terminal region required for transcriptional activation [49, 50], and their architecture resembles that of DUX4-S, DUX4c and DUXA, which can limit DUX4 activity [49, 59, 60]. They deserve further investigation because they are common (the first in 84% of assemblies), they carry the signal that 10-type distal units lack, and they lie among D4Z4-like copies amplified by primers commonly used to study DUX4 [26]. Whether they are transcribed and translated, or exchange sequence with the terminal arrays, cannot be addressed with assemblies; it would require long-read transcripts assigned to the chr14 positions, ideally in muscle cells, and per-individual copy number from reads spanning the arrays, which we did not measure.

The comparison with other primates indicates that the architecture of the human terminal arrays is not a human innovation. In all eight ape taxa, human included, the ORFs of juxtaposed arrays are separated by an inter-ORF spacer of about 2.0 kb composed of five LSAU/BSAT units. In four ape species, the sequences that flank the human arrays also flank a juxtaposed array (Fig. 5c). Given this shared context and the similar size and inter-ORF spacer composition of the arrays, independent origins are unlikely: the juxtaposed arrangement most parsimoniously arose once, before the living apes diverged. No comparable array was found outside apes. The macaque arrays are interleaved, with an inter-ORF spacer made largely of inserted mitochondrial DNA (Fig. 5a, b), and the single short-spaced array of mouse lemur has a spacer of different composition. Since interleaved arrays occur in Old World monkeys as well as in apes, including humans, the interleaved architecture is probably the older one, and a single origin of the juxtaposed arrangement in the ape ancestor requires fewer events than its repeated loss elsewhere. This remains a hypothesis to be tested with denser sampling of primate genomes and analyses designed to establish orthology between arrays. Humans appear to have lost part of the juxtaposed architecture: all five great-ape taxa assessed carry a juxtaposed array on the homolog of chromosome 3, whereas human chr3 retains two isolated complete copies, one within the interval onto which the bonobo array projects (Fig. 5d). Across apes, the interleaved arrays occur on the chromosomes that carry the rDNA, including non-acrocentric homologs in the orangutans, in which rDNA lies on more chromosome pairs than in African apes [52] (Fig. 5e).

In exploratory contact data from human and chimpanzee cells, the interleaved arrays contacted rDNA often, but no more often than the rest of the short arms that carry them, suggesting that their contact reflects their position near the NORs rather than a property of the arrays. The FSHD loci contacted rDNA at most weakly: tested together, 4q35 and 10q26 were marginally above background, in Pore-C data only, in line with the lack of nucleolar association reported at 4q35 [25]; the chimpanzee counterpart of 4q35 was likewise only marginally above background (Additional file 1: Fig. S11; Supplementary Note 9). The D4Z4-like sequence on the NOR-bearing chromosomes is thus the interleaved class, not the 4q/10q type associated with FSHD (Fig. 5f); whether these arrays lie within the NOR or at the nucleolar periphery will require reads spanning whole arrays. Together with exchange between heterologous short arms [31] and the apparent loss of the chr3 array in humans, this places D4Z4-like arrays in regions that have been repeatedly remodeled, as reported for the 4q subtelomere [36]; whether the arrays drove these changes cannot be tested with our data.

### Limitations

Our study has limitations. First, the sample is small for the question that matters most for FSHD, the frequency of short permissive alleles. Their depletion relative to 10q26 rests on all permissive alleles and is well supported, but their frequency rests on only six alleles in 201 individuals, so its confidence interval is wide (3.0%; 95% CI 1.4–6.4%). Split among the five superpopulations, the six become three in AFR, two in EAS, one in SAS and none in AMR or EUR; each per-population interval extends to 9–15%, so differences between populations cannot be assessed. Frequencies per ancestry will require larger samples, balanced across superpopulations. Second, HPRC assemblies derive from lymphoblastoid cell lines [30]. An assembly therefore describes the cell line rather than the donor: clonal selection during culture can remove or enrich a somatic variant, and rearrangements arising in culture cannot be distinguished from constitutional ones. Somatic mosaicism of the D4Z4 array, documented in FSHD families [61], thus cannot be assessed, and the 31 individuals whose assemblies carry additional terminal material, which may reflect mosaicism, a mixed cell population, or assembly or phasing errors, were excluded from the restricted census. Third, a 10q26 end is placed by the interstitial chr10 locus, about 92 Mb proximal to the array, or otherwise by elimination. The locus was found on 335 of the 350 complete 10q26 ends: four contigs do not reach it, and eleven lack it although the whole arm is assembled. All 27 4-type arrays at 10q26 were placed by the landmark itself; a 4-type array on a 10q26 end without it could be placed only by elimination, not in the 28 haplotypes whose reconstruction remained ambiguous, so the 27 are a lower bound. In addition, positions on the acrocentric short arms, such as the recurrent chr14 positions, are defined on one reference, T2T-CHM13. Because these arms exchange sequence with one another [31], the same position might not lie on the same acrocentric chromosome in every individual. Fourth, one assembly was available per non-human species, so absences cannot be distinguished from incomplete representation; rDNA co-occurrence was scored in five species; and contact data, from human and chimpanzee only, cannot separate an array from its neighborhood. Fifth, by design the PAS hexamer rule does not detect DUX4c, which is transcribed and whose mRNAs appear to be polyadenylated without a canonical signal [40], so elements without a strong-tier hexamer cannot be excluded as sources of protein. Finally, reading frames, homeodomains and polyadenylation signals are sequence evidence, not evidence of expression, and none of our structural calls is a diagnosis.

## Conclusions

The HPRC panel, drawn largely from 1000 Genomes samples selected for genetic diversity, allows us to examine D4Z4 variation across the populations represented in the study. This census does more than list D4Z4 alleles. It measures how frequently different configurations occur in population genomes and reveals when the markers used to classify an allele predict its resolved sequence and structure, and when they do not. Among completely assembled chromosome ends carrying one array, repeat type matched chromosomal location in 97% of 4q35 ends and 93% of 10q26 ends, supporting established molecular methods. The remaining alleles show where those inferences fail and allow such discrepancies to be measured across populations rather than treated as isolated exceptions.

This matters for molecular diagnosis and prognosis: alleles grouped under one name may differ in distal sequence or array structure, potentially obscuring estimates of penetrance and genotype-phenotype relationships. The genome-wide atlas places these alleles within the larger D4Z4-like family and provides the sequence context needed to assess whether assays and DUX4-directed reagents distinguish their intended targets from related copies. Together, the atlas and allele census provide a basis for interpreting D4Z4 variation across populations and an approach that can be applied to other repeat-associated disorders.

## Methods

Thresholds are listed in Table 6; full procedures are given in Additional file 1: Supplementary Methods SM1–SM10.

**Table 6.**
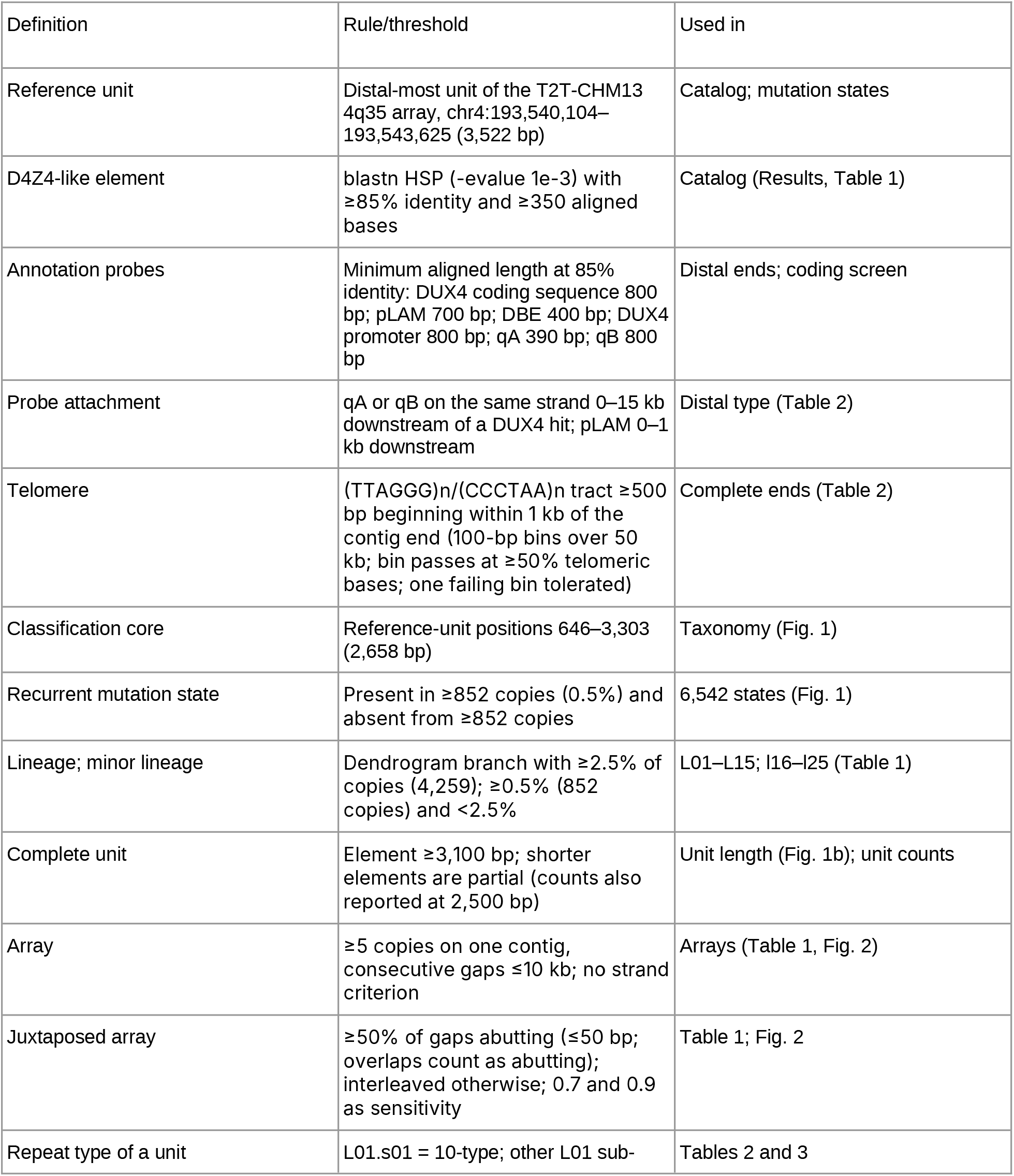
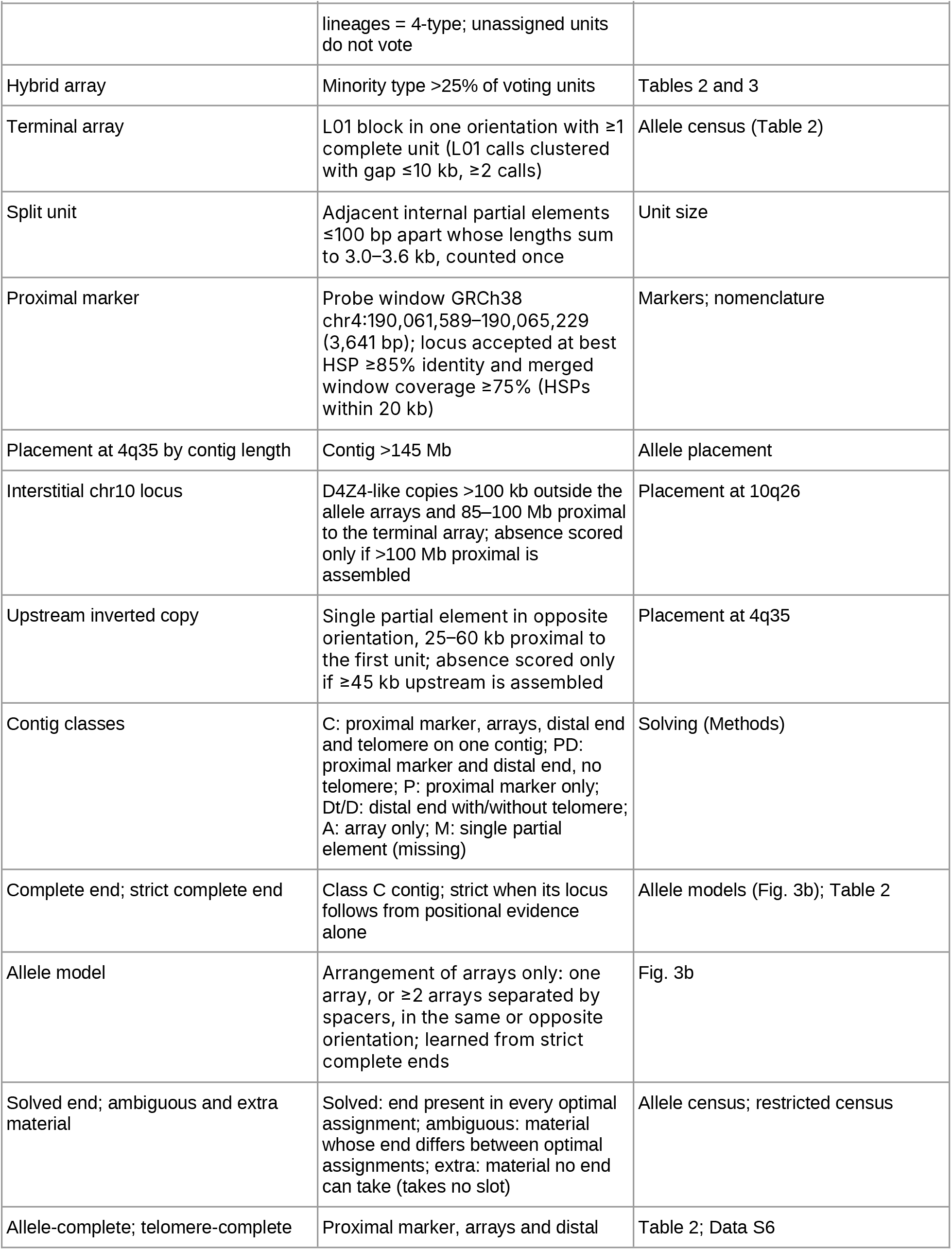
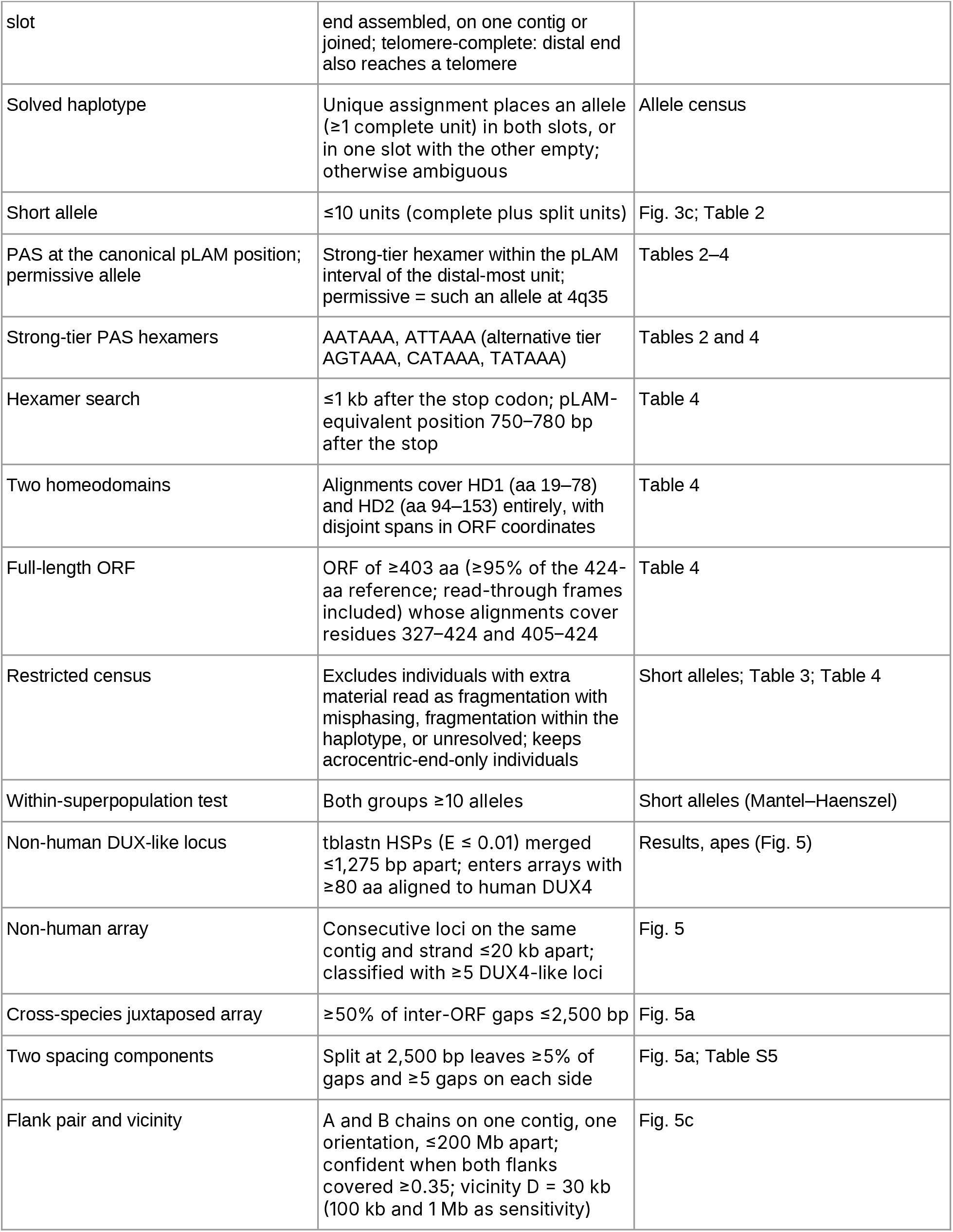
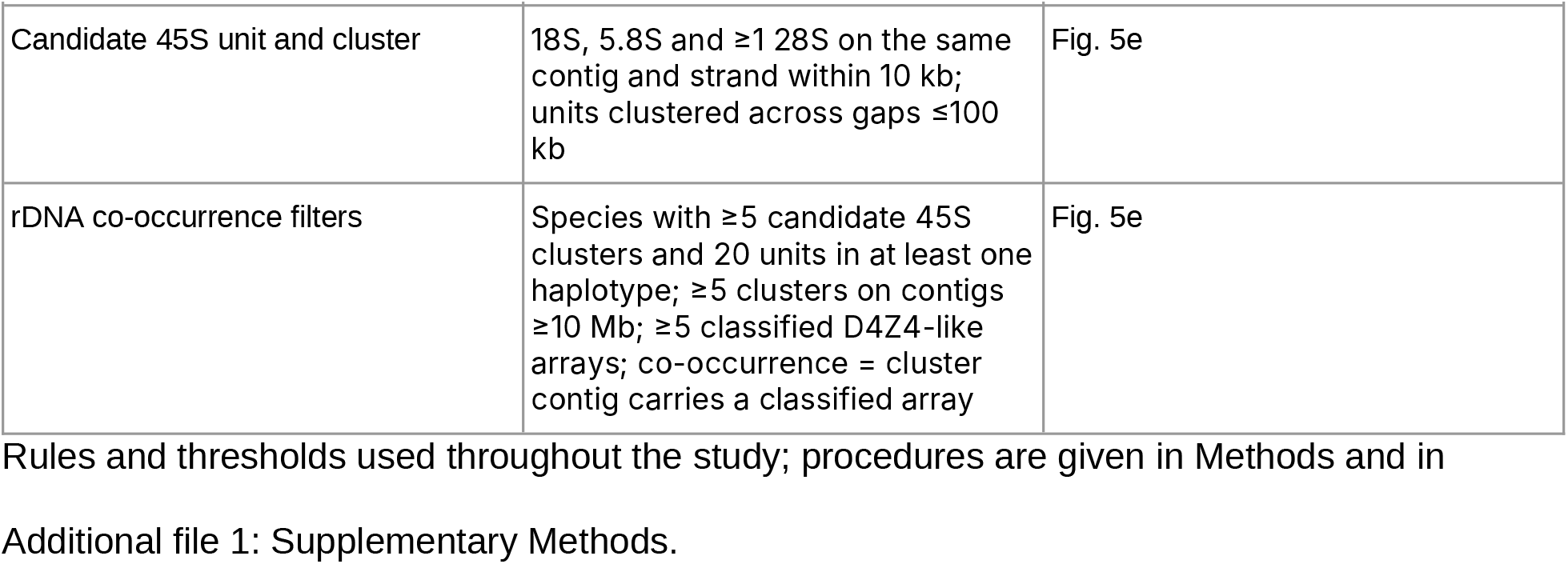
Definitions and thresholds.

### Data

#### Human assemblies

The study set comprised the 463 haplotype assemblies of HPRC Release 2 from 232 individuals: 231 diploid individuals and the haploid maternal assembly of HG02056 [30] (provenance in Additional file 1: Supplementary Methods SM1). The T2T-CHM13 v2.0 reference [28] was processed in the same way and served, with the two HG002 haplotypes, as a chromosome-resolved control; it is described but never counted in the census, so the human catalog covers 464 assemblies. Superpopulation (1000 Genomes) and sex were taken from the HPRC sample metadata; labels cover 230 of the 233 sample identifiers (AFR 70, AMR 44, EAS 50, EUR 30, SAS 36), and the unlabeled T2T-CHM13, HG002 and HG005 were excluded from superpopulation comparisons.

#### Non-human assemblies

Twenty-four assemblies of 14 non-human primate and outgroup species were analyzed, including the haplotype-resolved assemblies of six ape species [37] and the complete rhesus macaque reference T2T-MMU8 v2.0 [62] (Supplementary Methods SM1; Additional file 2: Table S9). Chromosomes were assigned only from explicit record labels, assembly reports or descriptions.

#### Contiguity

Contig lengths were read from the FASTA index of every assembly (samtools faidx), and N50 and N90 were computed with a custom script.

### D4Z4 catalog, probes and telomeres

D4Z4-like elements were identified as described previously [27], with two changes: the reference unit was taken from T2T-CHM13 instead of hg38, and the minimum alignment length was 350 instead of 300 bases. The reference unit is the distal-most unit of the 4q35 array of T2T-CHM13 (chr4:193,540,104–193,543,625, 3,522 bp). It was searched against every assembly with blastn (-task blastn, -evalue 1e-3) [63]. Every HSP with at least 85% identity and at least 350 aligned bases was recorded as one D4Z4-like element and extracted in the orientation of the reference unit (bedtools getfasta -s). These thresholds are those of our previous analyses of D4Z4 repeats in pangenome assemblies [26, 27].

Six further sequences annotate the elements, each with its own minimum aligned length at 85% identity: the DUX4 coding sequence, pLAM, the DBE, the DUX4 promoter, and the qA and qB probes used in the genotyping of D4Z4 repeats at 4q and 10q (Table 6; sources in Supplementary Methods SM1). A qA or qB hit was attached to a DUX4 hit on the same strand 0–15 kb downstream, and a pLAM hit 0–1 kb downstream. A telomere was called at a contig end when a (TTAGGG)n/(CCCTAA)n tract of at least 500 bp began within 1 kb of the end.

### Repeat classification

#### Mutation states

Each element was aligned to the reference unit with nucmer (-l 9 --maxmatch -c 50), and differences were called with show-snps (-Clr) from MUMmer 3.23 [64]. Repeats were classified on a core spanning positions 646–3,303 of the reference unit (2,658 bp), spanned by 170,368 copies. The 6,542 states present in at least 852 copies (0.5%) and absent from at least 852 were retained, and each copy was encoded as the presence/absence vector of these states (Supplementary Methods SM2).

#### Lineages

After exclusion of 23 divergent copies, profiles were clustered by Hamming distance with complete linkage (Supplementary Methods SM2). The dendrogram was read from one reference branch, the smallest branch containing all core-spanning copies of the 4q35 and 10q26 arrays of the control assemblies (T2T-CHM13 and the two HG002 haplotypes). Branches leaving the path to the reference branch were split only if both sub-branches held at least 2.5% of the copies (4,259). Branches with at least 2.5% of the copies are lineages (L01, the reference branch, and L02–L15 by size), and branches with 0.5% (852 copies) to 2.5% minor lineages (l16–l25). Sub-lineages were defined by reclustering the non-consensus states of each lineage (Supplementary Methods SM2).

#### Classifier

Core-spanning repeats were assigned by a custom-developed two-pass naive Bayes classifier trained on the 25 lineages and minor lineages, which keeps every lineage not rejected against the best-scoring one by an empirical likelihood-ratio test with Holm–Bonferroni correction and then scores sub-lineages within each retained lineage (Supplementary Methods SM2). Only copies with a unique lineage and sub-lineage call were used in sub-lineage-specific analyses. Copies that do not span the core (72,595) were labelled by a presence-only projection over the same states, which scores only the states present in a copy; 281 copies carrying none of them were left unlabelled (Supplementary Methods SM2). Projected labels were used only within the terminal L01 arrays, to group partial elements with the complete units and in the repeat-type vote and its comparison with the restriction pattern; every lineage count, composition and homogeneity measure reported refers to core-spanning copies.

#### Evaluation on control assemblies and unit size

The chromosome composition of each lineage, and of every internal node of the dendrogram, was computed over the control assemblies (Additional file 2: Table S2; Additional file 3: Data S2). Unit length was summarized per lineage over the core-spanning copies (Additional file 2: Table S3). The L01 length distribution has two modes separated by a valley at 2,850–3,299 bp; an element of at least 3,100 bp is a complete unit and a shorter one a partial element.

### Arrays and architectures

D4Z4-like copies were grouped into arrays within each assembly and contig. Consecutive copies stayed in one array when the gap from the end of the previous copy was at most 10 kb, and an array required at least 5 copies; no strand criterion was applied. Gaps were measured from the running maximum end of the preceding copies, and overlaps counted as abutting. An array was juxtaposed when at least half of its gaps were abutting (50 bp or shorter) and interleaved otherwise; thresholds of 0.7 and 0.9 were sensitivity analyses (Additional file 1: Supplementary Note 10). For each array we recorded the dominant lineage or sub-lineage (plurality of its assigned units) and its fraction, the mean identity of the units to the array consensus and the base pairs per unit, and, in the three chromosome-level control haplotypes, its distance from the chromosome start and end. The number of arrays pure for a single lineage was compared with a permutation null that preserves the global label totals and all array boundaries (100,000 permutations; Supplementary Methods SM3).

### Allele reconstruction

#### Scope

The terminal 4q35 and 10q26 alleles were reconstructed from the L01 arrays of the 463 HPRC haplotype assemblies in five steps, detailed below and in Additional file 1: Supplementary Methods SM4 and SM5: marker search, classing of contigs, learning of allele models from completely assembled chromosome ends, solving of each haplotype, and placement. Only completeness, markers and topology were used; repeat type was recorded for every allele and never used to build, solve or place it. With a 4q35 and a 10q26 slot per haplotype, the denominator is 926 slots, from which nothing was subtracted; T2T-CHM13 was described but not counted. Terms and thresholds are listed in Table 6.

#### Alleles and units

L01 elements were grouped within each contig (maximum gap 10 kb, at least two L01 calls); a terminal array is such a block in one orientation, holding at least one complete unit, and a contig whose only array material is a single partial element was recorded as missing. Units were counted between the proximal marker and the distal end, so that the upstream inverted copy lies outside the allele. The unit size follows the clinical convention, complete plus split units (adjacent partial elements no more than 100 bp apart whose lengths sum to 3.0–3.6 kb), summed over the arrays of the allele; it is exact for an anchored allele, one whose proximal marker and distal end (its two anchors; below) lie on the same contig as its arrays, and a lower bound otherwise, for example when the allele is joined from pieces. An allele is short at 10 or fewer units.

#### Repeat type

Each L01 unit with an assigned sub-lineage voted for a type, L01.s01 for 10-type and every other sub-lineage for 4-type. The majority typed the array, and a minority above 25% of the votes made it hybrid; an allele with several arrays is of one type, of different type or hybrid accordingly. Type was compared with the in silico restriction pattern: the BlnI/AvrII site CCTAGG between unit positions 2,700 and 3,100 and the XapI/ApoI site RAATTY between 1,350 and 1,550 of every complete unit (Supplementary Methods SM4).

#### Markers

The proximal marker is the 3,641-bp upstream-probe window (GRCh38 chr4:190,061,589–190,065,229), which carries the D4F104S1 positions and the SSLP of the published 4q/10q haplotype system [20, 38] and ends where the D4Z4 read-extraction interval of a published long-read method begins [23]. It was searched in every assembly with blastn (-task blastn -evalue 1e-3); HSPs on the same contig and strand within 20 kb were grouped, and a locus was accepted when its best HSP had at least 85% identity and the merged HSPs covered at least 75% of the window. The distal marker is a qA or qB hit on the distal-most unit of the array, and the third marker is the telomere, both called as described above.

#### Complete ends and allele models

Each contig carrying a terminal array was classified by its markers: complete (C; proximal marker, one or more arrays, distal end and telomere on one contig), proximal marker and distal end without telomere (PD), proximal marker only (P), distal end with (Dt) or without (D) a telomere, array only (A), or missing (M). A complete end is strict complete when its chromosome follows from positional evidence alone. Allele models were learned from the strict complete ends only and are defined by the arrangement of arrays alone: one array, or two or more arrays separated by spacers, in the same or in opposite orientation. Two arrays on one scaffolded contig separated by an assembly gap were counted as arrays in cis and flagged (Additional file 3: Data S13).

#### Positional evidence

Three features of the sequence outside the array place an allele; all three were read from the FASTA index and the D4Z4 catalog of each assembly. A contig longer than 145 Mb places it at 4q35, since only chromosome 4 reaches that length. The interstitial chr10 locus, D4Z4-like copies lying more than 100 kb outside the allele arrays and 85–100 Mb proximal to the terminal array (the pericentromeric chr10 copies at 42.5–43.0 Mb in T2T-CHM13), places it at 10q26. The upstream inverted copy, which encodes DUX4c [40], a single D4Z4 partial element in the opposite orientation to the array, searched 25–60 kb proximal to the first unit, places it at 4q35. Where two features were present they were required to agree; a disagreement was reported and never resolved. Absence of a feature supported only placement by elimination, and only where the region was assembled.

#### Solving

All terminal material of a haplotype entered the solve. For each haplotype, every assignment of its contigs to at most two chromosome ends was enumerated exhaustively with a custom script under five rules: a C contig is a finished end; an end takes at most one proximal start (C, PD or P) and one distal piece (C, PD, Dt or D) in consistent orientation, with A pieces used only when nothing else is left for them; a contig with positional evidence is tied to its locus; a proximal start and a telomeric piece join only when they are the single candidates for that end; and a PD contig and a telomeric piece form an inferred multi-array allele only when the piece has no other possible end. Optimal assignments minimize, in order, unassigned material carrying positional evidence, unassigned C, PD and M contigs, all unassigned material, and use of the multi-array inference. An end present in every optimal assignment is solved, material whose end differs between optimal assignments is ambiguous, and material that no end can take is extra material. Repeat type was not used to choose between assignments, and no contig was joined or edited. Contigs joining a 10q26-type segment to acrocentric short-arm sequence entered the solve like any other; their junctions were characterized by alignment with minimap2 2.28 (-x asm20 -c --eqx) to T2T-CHM13 v2.0 and to the 4q35 and 10q26 contigs of the same individual.

#### Placement and completeness

Solved ends were placed by positional evidence first and then by elimination within the haplotype: when one of the two solved ends of a haplotype was placed and the other was not, the second took the remaining slot. A slot is allele-complete when its proximal marker, arrays and distal end are assembled, on one contig or joined, and telomere-complete when its distal end also reaches a telomere. A haplotype is solved when a unique assignment places an allele (an end with at least one complete unit) in both slots, or in one slot with the other empty, and ambiguous otherwise.

#### Distal ends and permissive alleles

A unit carries a PAS at the canonical pLAM position when a strong-tier hexamer (AATAAA or ATTAAA) lies within its pLAM interval. The distal type of an allele was read from its distal-most unit: a PAS made it qA, otherwise a qB hit made it qB, otherwise qA. An allele at 4q35 whose distal-most unit carries a PAS is permissive; neither the distal type nor the locus enters the definition of the PAS. A qA allele whose hexamer lies beyond the pLAM interval, such as the 4A161L variant [47], is thus qA without the canonical pLAM PAS.

#### Restricted census

Extra material was compared with the placed alleles of its individual and read in a fixed order, from the end of an acrocentric short arm to unresolved, without read data (Supplementary Methods SM5). Individuals carrying a piece read as misphasing, fragmentation within the haplotype or unresolved were removed from the population and coding analyses of the terminal alleles, forming the restricted census; individuals whose only extra material is the end of an acrocentric short arm, a placement and not an assembly error, were kept.

### Standing 4q/10q nomenclature

Probe loci were extracted from all 464 assemblies, oriented as the probe, and aligned back to it with nucmer (-l 9 --maxmatch -c 50) and show-snps (-Clr). The SSLP was read as the product of the published primers [8], and the 15 D4F104S1 positions (AF117653 4409–4796) were read through the alignment (Supplementary Methods SM6). Two layers were scored.

#### Window reading

For a window with a complete SSLP product and all 15 positions observed, the reading is the set of published names whose SSLP size and D4F104S1 sequence equal those of the window [20]: one name, several names or no published sequence. A reading was scored only for the claim it makes: a single distal letter against the assembled distal end, and a single chromosome against the locus and the repeat type of the array.

#### Complete name

For every end with a probe window, a complete SSLP product and an assembled distal end, the name was built as in the nomenclature from the locus (4 or 10), the distal end (B with a qB hit, otherwise A), the SSLP size and the restriction structure of the array [20]; the D4F104S1 positions do not enter the name. The restriction structure (standard, H or Hi at 4q35; standard, H or T at 10q26) was read in silico at the BlnI and XapI sites of the published assay (AF117653 5,660 and 7,512 [20]) in every unit (Supplementary Methods SM6). Alleles with arrays in cis were named with the class left open. A name was published when it appears in the published haplotype tables [8, 20], and the window of a published name was compared with each published sequence of that name [20].

#### Repeat type from the window

The 4-type or 10-type call of the proximal segment was predicted from two window positions, probe positions 2,373 and 2,989, and compared with the repeat type of the array and with the locus; neither comparator is an independent chromosome assay. The rule, the selection of the two positions and the in silico S/L PCR of the 4qA distal end [47] are described in Supplementary Methods SM6.

### Coding-compatible configurations

The reference protein was DUX4-FL, 424 aa (UniProt Q9UBX2 isoform 1; MANE Select ENST00000565211.1, NM_001306068.3, NP_001292997.1). The homeodomains are HD1, aa 19–78, and HD2, aa 94–153 (UniProt DNA-binding features [48]). Two C-terminal intervals were also used: residues 327–424, required for the EP300/CREBBP interaction and target-gene activation [50], and residues 405–424, important for transcriptional activation [51].

Every element of the catalog carrying a DUX4 coding-sequence hit was screened. The ORF was translated from the start codon projected from the hit to the first in-frame stop and aligned to DUX4-FL by BLASTP [63] (Supplementary Methods SM7). An ORF had two homeodomains when its alignments covered HD1 and HD2 entirely with spans disjoint in ORF coordinates, since one homeodomain can align to both. ORFs of at least 403 aa (95% of the reference; longer read-through frames included) were full-length when their alignments also covered both C-terminal intervals. The 1 kb after the end of the best DUX4 coding-sequence alignment (the query includes the stop codon; for all 234 full-length candidates this end is the ORF stop) was scanned for polyadenylation-signal hexamers [9], AATAAA and ATTAAA forming the strong tier (broader tiers in Additional file 1: Supplementary Note 6); a hexamer 750–780 bp after the stop lies at the pLAM-equivalent position. An element was coding-compatible when its ORF had two homeodomains and a strong-tier hexamer lay within 1 kb of the stop codon. The position of each element relative to the terminal alleles was taken from the reconstruction, not from the reference. Selected coding sequences were placed on T2T-CHM13 (Supplementary Methods SM7); these are placements on a template and do not measure copy number per individual. PAS calls are sequence evidence only and do not establish cleavage, polyadenylation or expression.

### Population analyses

All tests compare superpopulations over labeled sample identifiers; T2T-CHM13 is not compared, although unlabeled identifiers, T2T-CHM13 included, remain in the copy denominators of the sub-lineage permutation tests (Additional file 1: Supplementary Methods SM8). Population, allele-size and coding analyses of the terminal alleles use the restricted census, which is labeled wherever it is used; all other allele counts refer to the full census of 463 haplotypes.

#### Array composition

Sub-lineage enrichment was tested by permutation of the superpopulation labels (Supplementary Methods SM8). Overall composition, the within-haplotype proportions of the recurrent sub-lineages of each labeled haplotype, was tested by Bray–Curtis PERMANOVA [65], with the two haplotypes of an individual relabeled jointly.

#### Array type

Dosage of the two architectures was tested per individual, the two haplotypes summed, on three metrics: the number of interleaved copies, the total intervening sequence of interleaved arrays (sequence between consecutive D4Z4-like copies) and the number of juxtaposed copies. The five superpopulations were compared by Kruskal–Wallis tests with permutation *P* values and effect size *ε*² = *H*(*n* + 1)/(*n*² − 1). Six controls for assembly contiguity and sample composition were applied, among them restriction to arrays on contigs of at least 10 Mb and rank residuals on mean haplotype N50 (Supplementary Methods SM8).

#### Terminal alleles

The configuration of each placed end (a single homogeneous array of the locus type, a 4-type array at 10q26, a 10-type array at 4q35, a hybrid array, or arrays in cis) and its distal type were compared between each superpopulation and the other four by two-sided Fisher’s exact test per haplotype. Short-allele frequencies of permissive and non-permissive alleles at 4q35 and of alleles at 10q26 were compared on single-array alleles of the locus type with exact size, by Fisher’s exact tests and, stratified by superpopulation, by the Mantel–Haenszel common odds ratio (continuity-corrected Mantel–Haenszel test) and the Breslow–Day test of homogeneity. Short permissive alleles were counted over decidable alleles (exact, lower bound above 10 units, or missing), and alleles of at most 10 units only as a lower bound were reported separately. For the nomenclature, windows without a published sequence, published names whose window differs from every published sequence of the name and unpublished names were compared between AFR and the other superpopulations, and 10B161T and 10A176T windows with the panel in which they were defined [20], by Fisher’s exact tests.

### Non-human DUX-like loci, inter-ORF spacing and spacers, flank projection

#### DUX-like loci and arrays

DUX-like loci were reconstructed from protein seeds independently of the DNA calls: tblastn HSPs of a human DUX4 protein query were merged on the same contig and strand when at most 1,275 bp apart, ORFs were called with EMBOSS getorf, and a locus entered the arrays when its ORF had at least 80 aa aligned to human DUX4 (Supplementary Methods SM9). T2T-CHM13 was processed in the same way. Proto-arrays were built from consecutive loci on the same contig and strand at most 20 kb apart, and arrays with at least 5 loci were classified. Every DUX4-like ORF between the first and the last member of an array was then examined on either strand to record inversions. Because human size classes cannot be assumed in other species, an array was juxtaposed when at least half of its inter-ORF gaps were 2,500 bp or shorter; a species had two spacing components when a split at 2,500 bp left at least 5% of its gaps and at least 5 gaps on each side.

#### Spacers

Repeats in the inter-ORF spacers were annotated base by base in three layers: curated Dfam families (RepeatMasker 4.2.4 [66]; Dfam [67, 68]), uncurated Dfam families on the remaining bases, and a manual layer for recurrent uncurated families and residual sequence (Additional file 1: Supplementary Methods SM9). LSAU/BSAT and BSR/Beta subunits were counted in element units of the curated layer. The ring-tailed lemur assembly had no RepeatMasker run. Insertions of mitochondrial DNA in the inter-ORF spacers were identified by blastn against mitochondrial genomes (Supplementary Methods SM9).

#### Flank projection

The two 30-kb windows adjacent to the chr4 and chr10 arrays of T2T-CHM13 were used as anchors, searched against one assembly of each of six ape species with masked megablast and chained on the same contig and strand. An A chain and a B chain on one contig, in one orientation, in compatible order and at most 200 Mb apart formed a placement, ranked by a joint score (Supplementary Methods SM9). A placement brackets an array when the array lies between the projected flanks and both flanks are within D bases of it; other placements were classed by whether both, one or neither flank lies within D of an array. D was 30 kb, the length of one human flank, with 100 kb and 1 Mb as sensitivity (Additional file 3: Data S19; Additional file 1: Supplementary Note 8). The bonobo hsa3 array was projected onto human chr3 in the reverse direction; reciprocity is supporting evidence, and orthology was not inferred from it.

### rDNA annotation and co-occurrence

rDNA was annotated with Barrnap [69] (--kingdom euk) on records without a usable annotation. A candidate 45S unit had an 18S, a 5.8S and at least one 28S prediction on the same contig and strand within 10 kb (“complete” refers to the three components, not to an intact rDNA repeat), and units were clustered across gaps of at most 100 kb (5S calls in Supplementary Methods SM9). Co-occurrence was tested only in species passing three filters: at least 5 candidate 45S clusters and 20 units in at least one haplotype; at least 5 clusters on contigs of at least 10 Mb; and at least 5 classified D4Z4-like arrays. These filters exclude assemblies whose rDNA arrays are incompletely assembled or annotated, as described for the T2T ape assemblies [37]. An rDNA cluster co-occurred with D4Z4 when its contig also carried a classified array, and the distance to the nearest array was recorded.

### Chromatin-contact analysis

Contacts with rDNA were analyzed in public Pore-C, Omni-C and Hi-C data from HG002, CHM13hTERT and a chimpanzee cell line, with all alignments kept. In each assembly, rDNA-like sequence was hard-masked (1-kb windows of the 45S consensus KY962518.1 aligned with minimap2 -x asm20; hits of at least 800 bp and 85% identity) and KY962518.1 was appended as a separate contig, so that a contact with rDNA is assigned to the rDNA family as a whole. Hi-C and Omni-C reads were mapped with bwa-mem2 2.3 (mem -5SP -a) and Pore-C reads with minimap2 2.31 (-x map-ont --secondary=yes -N 50), and equally good placements of a read end or fragment were weighted 1/N. Weights were summed in 10-kb bins, and the rDNA-contact rate of a bin was its rDNA-contacting weight divided by its total weight; for Pore-C, a fragment contacted rDNA when its read carried an rDNA fragment. The counting setting and the mappability filter (GenMap 1.3.0, K = 150, E = 2) were fixed per dataset before any D4Z4 value was computed, as the combination that best separated the NOR-bearing short arms and published nucleolus-associated domains from the rest of the genome; pericentromeric satellites and the 300 kb distal to each 45S cluster were held out as checks. Because an array cannot be separated from its neighborhood at this resolution, each array was analyzed as a district, the array with its flanks (50 kb on each side; for 4q35 and 10q26, 40–90 kb proximal, beyond the sequence shared by the two loci), and compared with ordinary sequence of the same chromosome, excluding rDNA, DUX4-like loci, satellites, acrocentric short arms and nucleolus-associated domains (negative control, the floor), and with the NOR-bearing short arms (positive control, the ceiling). The ratio S = log(fold of the district over its floor)/log(fold of the short arms over their floor) places a district between the floor (0) and the short arms (1). Enrichment was tested with regioneR 1.42.0 permTest, drawing 10,000 sets of runs of consecutive bins from the floor sequence of the same chromosome (one-sided), and the false discovery rate (FDR) was controlled across the 29 tests with the Benjamini–Hochberg procedure. Full details are given in Additional file 1: Supplementary Methods SM10, and the complete results in Supplementary Note 9.

### Statistics

Proportions are given with Wilson 95% confidence intervals. Fisher’s exact tests were two-sided (scipy.stats.fisher_exact, or an exact implementation in the Python standard library for the restricted-census analyses). Fisher’s exact tests also compared the L01 sub-lineages between chr4 and chr10 in the control assemblies (with Benjamini–Hochberg correction) and between 4q35 and 10q26 complete ends. The short-allele comparisons between loci address three pre-specified comparisons and were not corrected; their Bonferroni-adjusted values are given in the Results. Superpopulation comparisons of the allele configurations were Bonferroni-corrected over the comparisons of each table. Within a superpopulation, groups were compared only when both held at least 10 alleles; the stratified tests combined the superpopulations in which both groups had alleles, and for permissive 4q35 against 10q26 alleles every superpopulation held at least 10 alleles per group. Permutation *P* values are (*b* + 1)/(*B* + 1). PERMANOVA used 9,999 sample-constrained permutations. Kruskal–Wallis tests of dosage used 9,999 sample-level permutations, with Benjamini–Hochberg correction within each family of tests (Supplementary Methods SM8). The population permutation tests used the seed 20260915 and the array permutation nulls the seed 20260917. No inferential test was applied to the cross-species architectures. Significance was set at *P* < 0.05 after the stated correction. Further tests are described in Supplementary Methods SM8.

### Software and code availability

Custom Python, Perl and R scripts were used throughout, with BLAST+ 2.17.0 (2.13.0 for the non-human protein seed search), MUMmer 3.23 (nucmer, show-snps), minimap2 2.28, samtools 1.23.1, BEDTools 2.31.1, EMBOSS 6.6.0, Barrnap 0.9, Biopython 1.87, RepeatMasker 4.2.4 with rmblast and nhmmscan 3.4 (FamDB HMM-Dfam 4.0), TRF 4.10.0rc2, together with NumPy, pandas, SciPy and statsmodels; the analyses used Perl 5.32 and, for repeat annotation, Python 3.12. The chromatin-contact analysis ran in two separate environments, with bwa-mem2 2.3, minimap2 2.31, samtools 1.24, pairtools 1.1.3, cooler 0.10.4, GenMap 1.3.0, R 4.5.3 with regioneR 1.42.0, and Python 3.11.16. Figures were drawn with R 4.5.3 and ggplot2 4.0.3. The analysis environment ran Python 3.14.6 (free-threaded build), as recorded in the job logs; versions not listed here are those installed in the analysis environments. The conda environment files of the figure code and of d4z4call, the plotting scripts and the plot tables behind every main and supplementary figure, and the download links for every assembly and dataset used are available in the code repository [70] and archived at Zenodo [71]. The census of all 242,963 D4Z4-like copies and the d4z4call reference data are archived in the same Zenodo record. The repository also contains a prototype command-line tool, d4z4call 0.3.0, that applies the frozen pipeline (copy detection, lineage calls, arrays and placed 4q35 and 10q26 ends, the reading of their proximal window with the haplotype name it supports, and the DUX4 open-reading-frame and polyadenylation-signal screen) to new human haplotype assemblies; on 14 HPRC haplotypes it reproduces every compared value of the tables reported here, and it has not been evaluated on assemblies outside the HPRC set. The code is released under the MIT license and the data tables under CC BY 4.0.

### Use of large language models

An AI research assistant based on a large language model (Claude Opus 5.5, Anthropic) was used throughout the study, under the direction of the authors, to write and run analysis and plotting code, to build the supplementary tables and figures, to check numbers and statements against the code repository and the supplementary material, and to draft and edit the text. The authors decided the questions, the analyses and their interpretation, reviewed all code, results and text, and take full responsibility for the content of the article.

## Data Availability

Code, plot tables and dataset links are available at https://github.com/matteo14c/d4z4-pangenome and archived at Zenodo under 10.5281/zenodo.24794904

https://doi.org/10.5281/zenodo.24794904

## Declarations

### Availability of data and materials

The human assemblies are HPRC Release 2 haplotype assemblies [30]. The release labels in the file names used were r2 v1.0.1 for 453 assemblies and r2 v1.1.0 for 6. The remaining files were the GenBank version 1.0 HG06807 assemblies and the HG002 version 1.1 assemblies [29]. The reference was T2T-CHM13 v2.0 [28]. The assemblies are available through the HPRC Release 2 data page (https://humanpangenome.org/hprc-data-release-2/), whose release index (https://github.com/human-pangenomics/hprc_intermediate_assembly, data_tables) lists the GenBank accession of each assembly. Six of the 27 cross-species records carry a GenBank assembly accession in the project records: mountain gorilla haplotype 1, GCA_049640585.1, and haplotype 2, GCA_049640605.1; rhesus macaque, GCA_049350105.2 (T2T-MMU8v2.0); cynomolgus macaque, GCA_037993035.2 (T2T-MFA8v1.1); and mouse lemur maternal, GCA_040939455.2, and paternal, GCA_040939475.2. The other records are curated assembly releases identified by name and date: chimpanzee mPanTro3, bonobo mPanPan1 and western gorilla mGorGor1 (2023-11-22); Sumatran orangutan mPonAbe1 (2023-12-05); Bornean orangutan mPonPyg2 (2023-11-22); siamang mSymSyn1 (2024-05-14); pig-tailed macaque mMacNem1 (2024-06-10); marmoset mCalJac1 (maternal 2020-02-12, paternal 2021-04-25); ring-tailed lemur mLemCat1 (2021-07-16); and colugo mCynVol1 (2022-05-20). The ape assemblies are the T2T Primates releases (https://github.com/marbl/Primates) [37], and the other curated primate and outgroup assemblies were obtained from GenomeArk (https://www.genomeark.org/). The accession or source path and the version of every assembly file used, for both haplotypes where available, are listed in Additional file 2: Table S1 and in the code repository (data/sources.tsv). The reference protein sequence is UniProt Q9UBX2 (RefSeq NP_001292997.1; MANE v1.5, retrieved 2026-08-13). Per-assembly contiguity features (Data S1), D4Z4-dominated short contigs (Data S22) and the lineage tables (Tables S2 and S3; Data S2) are provided as additional files, together with the frozen allele table. Code, plot tables and dataset links are available at https://github.com/matteo14c/d4z4-pangenome [70] and archived at Zenodo under 10.5281/zenodo.24794904 [71] (Methods, Software and code availability).

### Ethics approval and consent to participate

Not applicable. This study analyzed only publicly available, de-identified genome assemblies and chromatin-contact datasets released by the Human Pangenome Reference Consortium, the Telomere-to-Telomere Consortium and other public projects under their own consent and data-use terms; no new samples were collected and no participants were recruited.

### Consent for publication

Not applicable.

### Authors’ contributions

VS and SP critically revised the results and wrote the manuscript. AC and CM performed computational analyses and wrote code. DSH and GP supervised the work and provided critical insights. RT supervised and guided the study. MC performed computational analyses, wrote code and supervised the study. All authors read and approved the final manuscript.

## Acknowledgements

We thank the Human Pangenome Reference Consortium, the Telomere-to-Telomere Consortium and the Vertebrate Genomes Project (GenomeArk) for making their assemblies and data publicly available. AC and CM are PhD students within the European School of Molecular Medicine (SEMM), Milan, Italy.

**Additional files Additional file 1** (PDF). Supplementary Figures S1–S19, Supplementary Notes 1–10 and Supplementary Methods, numbered in order of first citation. **Additional file 2** (XLSX). Supplementary Tables S1–S14, one sheet per table, with a README sheet, numbered in order of first citation. **Additional file 3** (data files). Supplementary Data S1–S27, one file per item, with a README listing the files and describing their columns, numbered in order of first citation.

## References

1. Mostacciuolo ML, Pastorello E, Vazza G, et al. Facioscapulohumeral muscular dystrophy: epidemiological and molecular study in a north-east Italian population sample. Clin Genet. 2009;75:550–5. doi:10.1111/j.1399-0004.2009.01158.x

2. Deenen JCW, Arnts H, van der Maarel SM, et al. Population-based incidence and prevalence of facioscapulohumeral dystrophy. Neurology. 2014;83:1056–9. doi:10.1212/wnl.0000000000000797

3. Snider L, Asawachaicharn A, Tyler AE, et al. RNA transcripts, miRNA-sized fragments and proteins produced from D4Z4 units: new candidates for the pathophysiology of facioscapulohumeral dystrophy. Hum Mol Genet. 2009;18:2414–2430. doi:10.1093/hmg/ddp180

4. Salsi V, Losi F, Salani M, et al. Posttranscriptional RNA stabilization of telomeric RNAs FRG2, DBE-T, D4Z4 at human 4q35 in response to genotoxic stress and D4Z4 macrosatellite repeat length. Clin Epigenetics. 2025;17:73. doi:10.1186/s13148-025-01881-5

5. Salsi V, Losi F, Fosso B, et al. Nucleolar FRG2 lncRNAs inhibit rRNA transcription and cytoplasmic translation, linking FSHD to dysregulation of muscle-specific protein synthesis. Nucleic Acids Res. 2025;53:gkaf643. doi:10.1093/nar/gkaf643

6. Gabriëls J, Beckers MC, Ding H, et al. Nucleotide sequence of the partially deleted D4Z4 locus in a patient with FSHD identifies a putative gene within each 3.3 kb element. Gene. 1999;236:25–32. doi:10.1016/s0378-1119(99)00267-x

7. Snider L, Geng LN, Lemmers RJLF, et al. Facioscapulohumeral dystrophy: incomplete suppression of a retrotransposed gene. PLoS Genet. 2010;6:e1001181. doi:10.1371/journal.pgen.1001181

8. Lemmers RJLF, Wohlgemuth M, van der Gaag KJ, et al. Specific sequence variations within the 4q35 region are associated with facioscapulohumeral muscular dystrophy. Am J Hum Genet. 2007;81:884–94. doi:10.1086/521986

9. Lemmers RJLF, van der Vliet PJ, Klooster R, et al. A unifying genetic model for facioscapulohumeral muscular dystrophy. Science. 2010;329:1650–3. doi:10.1126/science.1189044

10. Tihaya MS, Mul K, Balog J, et al. Facioscapulohumeral muscular dystrophy: the road to targeted therapies. Nat Rev Neurol. 2023;19:91–108. doi:10.1038/s41582-022-00762-2

11. Giardina E, Camaño P, Burton-Jones S, et al. Best practice guidelines on genetic diagnostics of facioscapulohumeral muscular dystrophy: Update of the 2012 guidelines. Clin Genet. 2024;106:13–26. doi:10.1111/cge.14533

12. Pini S, Napoli FM, Tagliafico E, et al. De novo variants and recombination at 4q35: Hints for preimplantation genetic testing in facioscapulohumeral muscular dystrophy. Clin Genet. 2023;103:242–246. doi:10.1111/cge.14250

13. Scionti I, Greco F, Ricci G, et al. Large-scale population analysis challenges the current criteria for the molecular diagnosis of fascioscapulohumeral muscular dystrophy. Am J Hum Genet. 2012;90:628–35. doi:10.1016/j.ajhg.2012.02.019

14. Lemmers RJLF, van der Vliet PJ, Vreijling JP, et al. Cis D4Z4 repeat duplications associated with facioscapulohumeral muscular dystrophy type 2. Hum Mol Genet. 2018;27:3488–3497. doi:10.1093/hmg/ddy236

15. Lemmers RJLF, Butterfield R, van der Vliet PJ, et al. Autosomal dominant in cis D4Z4 repeat array duplication alleles in facioscapulohumeral dystrophy. Brain. 2024;147:414–426. doi:10.1093/brain/awad312

16. Lemmers RJLF, van der Vliet PJ, Granado DSL, et al. High-resolution breakpoint junction mapping of proximally extended D4Z4 deletions in FSHD1 reveals evidence for a founder effect. Hum Mol Genet. 2022;31:748–760. doi:10.1093/hmg/ddab250

17. Lemmers RJLF, van der Vliet PJ, Blatnik A, et al. Chromosome 10q-linked FSHD identifies DUX4 as principal disease gene. J Med Genet. 2022;59:180–188. doi:10.1136/jmedgenet-2020-107041

18. Ma Y, Schwager Karpukhina A, Dib C, et al. Exchange of subtelomeric regions between chromosomes 4q and 10q reverts the FSHD genotype and phenotype. Sci Adv. 2024;10:eadl1922. doi:10.1126/sciadv.adl1922

19. Lemmers RJLF, de Kievit P, van Geel M, et al. Complete allele information in the diagnosis of facioscapulohumeral muscular dystrophy by triple DNA analysis. Ann Neurol. 2001;50:816–9. doi:10.1002/ana.10057

20. Lemmers RJLF, van der Vliet PJ, van der Gaag KJ, et al. Worldwide population analysis of the 4q and 10q subtelomeres identifies only four discrete interchromosomal sequence transfers in human evolution. Am J Hum Genet. 2010;86:364–77. doi:10.1016/j.ajhg.2010.01.035

21. Nguyen K, Broucqsault N, Chaix C, et al. Deciphering the complexity of the 4q and 10q subtelomeres by molecular combing in healthy individuals and patients with facioscapulohumeral dystrophy. J Med Genet. 2019;56:590–601. doi:10.1136/jmedgenet-2018-105949

22. Xiao LC, Semwal A, St John B, et al. Complete genetic and epigenetic architecture of D4Z4 macrosatellites in FSHD, BAMS, and reference cohorts with D4Z4End2End. Genome Res. 2026;36:827–848. doi:10.1101/gr.280907.125

23. Chen X, Lemmers RJLF, Kronenberg Z, et al. Resolution of the D4Z4 repeat responsible for facioscapulohumeral muscular dystrophy with HiFi sequencing. openRxiv. 2026. doi:10.64898/2026.04.10.717730

24. Lyle R, Wright TJ, Clark LN, et al. The FSHD-associated repeat, D4Z4, is a member of a dispersed family of homeobox-containing repeats, subsets of which are clustered on the short arms of the acrocentric chromosomes. Genomics. 1995;28:389–97. doi:10.1006/geno.1995.1166

25. Winokur ST, Bengtsson U, Vargas JC, et al. The evolutionary distribution and structural organization of the homeobox-containing repeat D4Z4 indicates a functional role for the ancestral copy in the FSHD region. Hum Mol Genet. 1996;5:1567–75. doi:10.1093/hmg/5.10.1567

26. Salsi V, Losi F, Pini S, et al. Rethinking genomics of facioscapulohumeral muscular dystrophy in the telomere-to-telomere era: pitfalls in the hidden landscape of D4Z4 repeats. Eur J Hum Genet. 2026;34:357–367. doi:10.1038/s41431-025-02000-x

27. Salsi V, Chiara M, Pini S, et al. A human pan-genomic analysis reconfigures the genetic and epigenetic make up of facioscapulohumeral muscular dystrophy. medRxiv. 2023. doi:10.1101/2023.06.13.23291337

28. Nurk S, Koren S, Rhie A, et al. The complete sequence of a human genome. Science. 2022;376:44–53. doi:10.1126/science.abj6987

29. Hansen NF, Dwarshuis N, Ji HJ, et al. A complete diploid human genome benchmark for personalized genomics. Cell. 2026;189:4857–4875.e31. doi:10.1016/j.cell.2026.06.016

30. Lucas JK, Hebbar P, Liao WW, et al. HPRC2: A human pangenome reference with near-complete coverage of common genetic variation. openRxiv. 2026. doi:10.64898/2026.07.21.739710

31. Guarracino A, Buonaiuto S, de Lima LG, et al. Recombination between heterologous human acrocentric chromosomes. Nature. 2023;617:335–343. doi:10.1038/s41586-023-05976-y

32. Clapp J, Mitchell LM, Bolland DJ, et al. Evolutionary conservation of a coding function for D4Z4, the tandem DNA repeat mutated in facioscapulohumeral muscular dystrophy. Am J Hum Genet. 2007;81:264–79. doi:10.1086/519311

33. Leidenroth A, Hewitt JE. A family history of DUX4: phylogenetic analysis of DUXA, B, C and Duxbl reveals the ancestral DUX gene. BMC Evol Biol. 2010;10:364. doi:10.1186/1471-2148-10-364

34. Leidenroth A, Clapp J, Mitchell LM, et al. Evolution of DUX gene macrosatellites in placental mammals. Chromosoma. 2012;121:489–97. doi:10.1007/s00412-012-0380-y

35. Clark LN, Koehler U, Ward DC, et al. Analysis of the organisation and localisation of the FSHD-associated tandem array in primates: implications for the origin and evolution of the 3.3 kb repeat family. Chromosoma. 1996;105:180–9. doi:10.1007/bf02509499

36. Bodega B, Cardone MF, Müller S, et al. Evolutionary genomic remodelling of the human 4q subtelomere (4q35.2). BMC Evol Biol. 2007;7:39. doi:10.1186/1471-2148-7-39

37. Yoo D, Rhie A, Hebbar P, et al. Complete sequencing of ape genomes. Nature. 2025;641:401–418. doi:10.1038/s41586-025-08816-3

38. Bakker E, Wijmenga C, Vossen RH, et al. The FSHD-linked locus D4F104S1 (p13E-11) on 4q35 has a homologue on 10qter. Muscle Nerve Suppl. 1995:S39–44.

39. van Geel M, Dickson MC, Beck AF, et al. Genomic analysis of human chromosome 10q and 4q telomeres suggests a common origin. Genomics. 2002;79:210–7. doi:10.1006/geno.2002.6690

40. Ansseau E, Laoudj-Chenivesse D, Marcowycz A, et al. DUX4c is up-regulated in FSHD. It induces the MYF5 protein and human myoblast proliferation. PLoS One. 2009;4:e7482. doi:10.1371/journal.pone.0007482

41. Rossi M, Ricci E, Colantoni L, et al. The Facioscapulohumeral muscular dystrophy region on 4qter and the homologous locus on 10qter evolved independently under different evolutionary pressure. BMC Med Genet. 2007;8:8. doi:10.1186/1471-2350-8-8

42. Lemmers RJ, van der Maarel SM, van Deutekom JC, et al. Inter- and intrachromosomal sub-telomeric rearrangements on 4q35: implications for facioscapulohumeral muscular dystrophy (FSHD) aetiology and diagnosis. Hum Mol Genet. 1998;7:1207–14. doi:10.1093/hmg/7.8.1207

43. van Overveld PG, Lemmers RJ, Deidda G, et al. Interchromosomal repeat array interactions between chromosomes 4 and 10: a model for subtelomeric plasticity. Hum Mol Genet. 2000;9:2879–84. doi:10.1093/hmg/9.19.2879

44. Matsumura T, Goto K, Yamanaka G, et al. Chromosome 4q;10q translocations; comparison with different ethnic populations and FSHD patients. BMC Neurol. 2002;2:7. doi:10.1186/1471-2377-2-7

45. Sarri C, Douzgou S, Gyftodimou Y, et al. Complex distal 10q rearrangement in a girl with mild intellectual disability: follow up of the patient and review of the literature of non-acrocentric satellited chromosomes. Am J Med Genet A. 2011;155A:2841–54. doi:10.1002/ajmg.a.34259

46. Tupler R, Berardinelli A, Barbierato L, et al. Monosomy of distal 4q does not cause facioscapulohumeral muscular dystrophy. J Med Genet. 1996;33:366–370. doi:10.1136/jmg.33.5.366

47. Lemmers RJLF, van der Vliet PJ, Balog J, et al. Deep characterization of a common D4Z4 variant identifies biallelic DUX4 expression as a modifier for disease penetrance in FSHD2. Eur J Hum Genet. 2018;26:94–106. doi:10.1038/s41431-017-0015-0

48. Lee JK, Bosnakovski D, Toso EA, et al. Crystal Structure of the Double Homeodomain of DUX4 in Complex with DNA. Cell Rep. 2018;25:2955–2962.e3. doi:10.1016/j.celrep.2018.11.060

49. Geng LN, Yao Z, Snider L, et al. DUX4 activates germline genes, retroelements, and immune mediators: implications for facioscapulohumeral dystrophy. Dev Cell. 2012;22:38–51. doi:10.1016/j.devcel.2011.11.013

50. Choi SH, Gearhart MD, Cui Z, et al. DUX4 recruits p300/CBP through its C-terminus and induces global H3K27 acetylation changes. Nucleic Acids Res. 2016;44:5161–73. doi:10.1093/nar/gkw141

51. Mitsuhashi H, Ishimaru S, Homma S, et al. Functional domains of the FSHD-associated DUX4 protein. Biol Open. 2018;7. doi:10.1242/bio.033977

52. Henderson AS, Warburton D, Megraw-Ripley S, Atwood KC. The chromosomal location of rDNA in the Sumatran orangutan, Pongo pygmaeus albei. Cytogenet Cell Genet. 1979;23:213–6. doi:10.1159/000131328

53. Tam R, Smith KP, Lawrence JB. The 4q subtelomere harboring the FSHD locus is specifically anchored with peripheral heterochromatin unlike most human telomeres. J Cell Biol. 2004;167:269–279. doi:10.1083/jcb.200403128

54. Bodega B, Ramirez GDC, Grasser F, et al. Remodeling of the chromatin structure of the facioscapulohumeral muscular dystrophy (FSHD) locus and upregulation of FSHD-related gene 1 (FRG1) expression during human myogenic differentiation. BMC Biol. 2009;7:41. doi:10.1186/1741-7007-7-41

55. Gaillard MC, Broucqsault N, Morere J, et al. Analysis of the 4q35 chromatin organization reveals distinct long-range interactions in patients affected with Facio-Scapulo-Humeral Dystrophy. Sci Rep. 2019;9:10327. doi:10.1038/s41598-019-46861-x

56. Léger I, Guillaud M, Krief B, et al. Interactive computer-assisted analysis of chromosome 1 colocalization with nucleoli. Cytometry. 1994;16:313–323. doi:10.1002/cyto.990160405

57. Smith CL, Matheson TD, Trombly DJ, et al. A separable domain of the p150 subunit of human chromatin assembly factor-1 promotes protein and chromosome associations with nucleoli. Mol Biol Cell. 2014;25:2866–2881. doi:10.1091/mbc.E14-05-1029

58. Ricci G, Ruggiero L, Vercelli L, et al. A novel clinical tool to classify facioscapulohumeral muscular dystrophy phenotypes. J Neurol. 2016;263:1204–14. doi:10.1007/s00415-016-8123-2.

59. Ganassi M, Figeac N, Reynaud M, et al. Antagonism between DUX4 and DUX4c highlights a pathomechanism operating through β-catenin in facioscapulohumeral muscular dystrophy. Front Cell Dev Biol. 2022;10:802573. doi:10.3389/fcell.2022.802573

60. Bosnakovski D, Toso EA, Ener ET, et al. Antagonism among DUX family members evolved from an ancestral toxic single homeodomain protein. iScience. 2023;26:107823. doi:10.1016/j.isci.2023.107823

61. van der Maarel SM, Deidda G, Lemmers RJLF, et al. De novo facioscapulohumeral muscular dystrophy: frequent somatic mosaicism, sex-dependent phenotype, and the role of mitotic transchromosomal repeat interaction between chromosomes 4 and 10. Am J Hum Genet. 2000;66:26–35. doi:10.1086/302730

62. Zhang S, Xu N, Lu Y, et al. Complex subtelomeric architectures in a complete rhesus macaque reference genome. Cell. 2026;189:4909–21.e15. doi:10.1016/j.cell.2026.02.018

63. Camacho C, Coulouris G, Avagyan V, et al. BLAST+: architecture and applications. BMC Bioinformatics. 2009;10:421. doi:10.1186/1471-2105-10-421

64. Kurtz S, Phillippy A, Delcher AL, et al. Versatile and open software for comparing large genomes. Genome Biol. 2004;5:R12. doi:10.1186/gb-2004-5-2-r12

65. Anderson MJ. A new method for non-parametric multivariate analysis of variance. Austral Ecol. 2001;26:32–46. doi:10.1111/j.1442-9993.2001.01070.pp.x

66. Smit AFA, Hubley R, Green P. RepeatMasker Open-4.0. 2013–2015. http://www.repeatmasker.org. Accessed 3 Dec 2026.

67. Eddy SR. Accelerated profile HMM searches. PLoS Comput Biol. 2011;7:e1002195. doi:10.1371/journal.pcbi.1002195

68. Storer J, Hubley R, Rosen J, et al. The Dfam community resource of transposable element families, sequence models, and genome annotations. Mob DNA. 2021;12:2. doi:10.1186/s13100-020-00230-y

69. Seemann T. Barrnap: BAsic Rapid Ribosomal RNA Predictor. https://github.com/tseemann/barrnap. Accessed 3 Dec 2026.

70. Chiara M. d4z4-pangenome: tool, figure code, plot tables and dataset links for the D4Z4 pangenome study. GitHub. 2026. https://github.com/matteo14c/d4z4-pangenome. Accessed 3 Dec 2026.

71. Chiara M. d4z4-pangenome, release msv9-submission. Zenodo. 2026. 10.5281/zenodo.24794904.

