## Supplemental Data 1 for "The D4Z4 repeat family across the human pangenome and apes refines the model of the FSHD locus"

### Additional file 1. Supplementary Figures, Supplementary Notes and Supplementary Methods

This file contains Supplementary Figures S1–S19, Supplementary Notes 1–10 and Supplementary Methods SM1–SM10. Supplementary Tables S1–S14 are provided in Additional file 2 and Supplementary Data S1–S27 in Additional file 3. Figure and table numbers without a prefix refer to the main text (Fig. 1–5, Tables 1–6). References are numbered within this file, in order of first citation, and listed at its end.

### Additional file 1. Supplementary Figures S1–S19

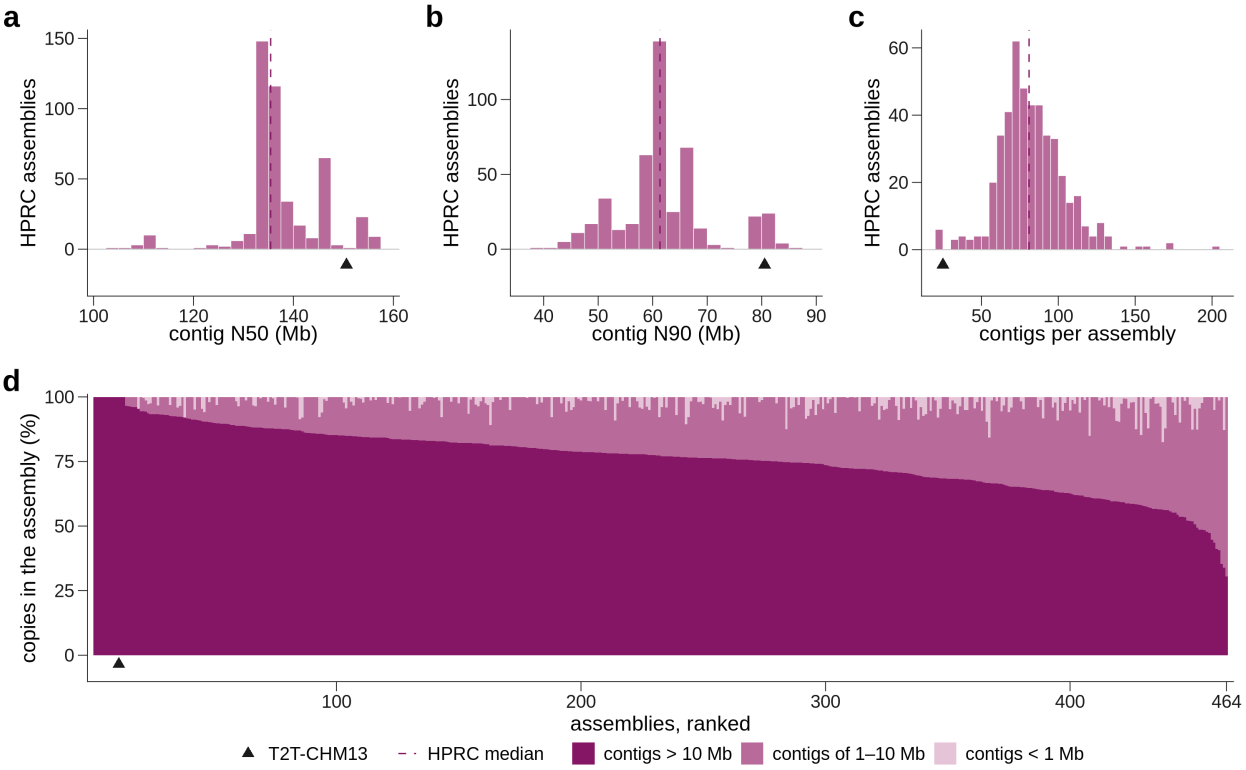


**Fig. S1. Assembly features of the 463 HPRC haplotype assemblies and T2T-CHM13: contig N50 and N90, contig counts and the distribution of D4Z4-like copies by contig length.** (a–c) Contig N50 (a), contig N90 (b) and number of contigs (c) of the 463 HPRC Release 2 haplotype assemblies, as histograms (bins of 2.5 Mb in a and b and of 5 contigs in c). Dashed lines, HPRC medians. Triangles, T2T-CHM13, which is not included in the histograms or the medians. (d) Share of the D4Z4-like copies of each of the 464 assemblies (463 HPRC and T2T-CHM13) that lie on contigs longer than 10 Mb, of 1–10 Mb and shorter than 1 Mb; one column per assembly, assemblies ranked by the share on contigs longer than 10 Mb. The triangle marks T2T-CHM13. Contig statistics and copies per contig-length class per assembly are in Additional file 3: Data S1.

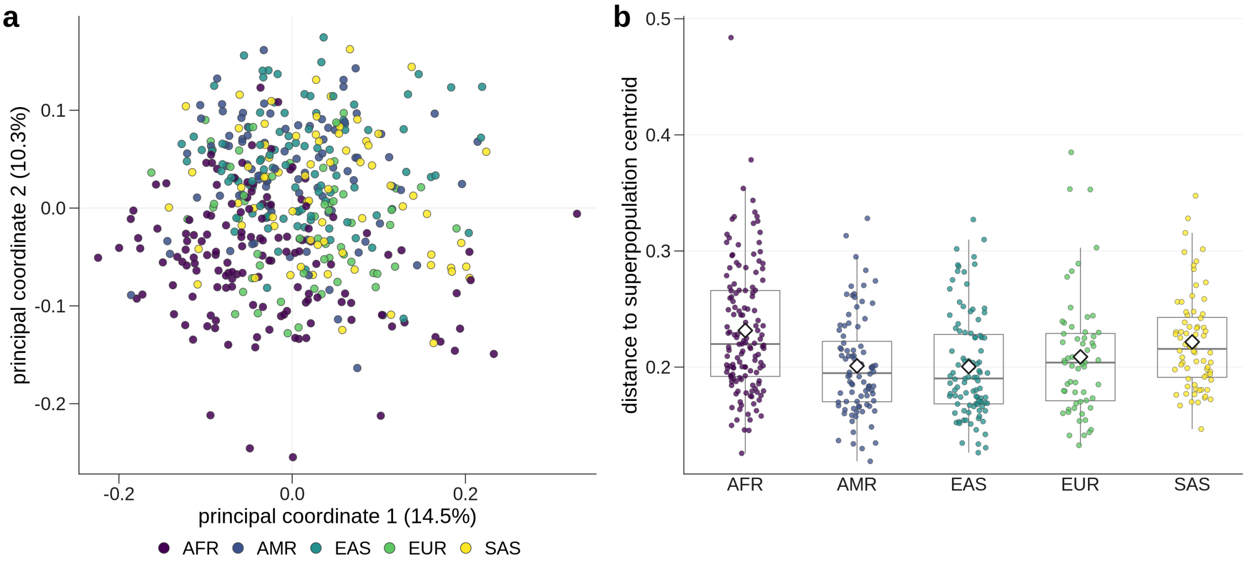


**Fig. S2. Population structure of sub-lineage composition: principal coordinates of within-haplotype sub-lineage proportions colored by superpopulation, and per-group dispersion.** (a) First two principal coordinates of the Bray-Curtis distances between the within-haplotype proportions of the 149 sub-lineages, for the 459 haplotypes of the 230 HPRC individuals carrying a superpopulation label, colored by superpopulation (AFR 140 haplotypes of 70 individuals, AMR 88 of 44, EAS 99 of 50, EUR 60 of 30, SAS 72 of 36; HG02056 contributes one haplotype). Axis percentages are of the sum of the positive eigenvalues. (b) Distance of each haplotype to the centroid of its superpopulation in the space of the positive principal coordinates (PERMDISP). Points, haplotypes; boxes, median and quartiles, with whiskers to 1.5 times the interquartile range; diamonds, group means. Tests: PERMANOVA (a) and PERMDISP (b), with superpopulation labels permuted among individuals (9,999 permutations). HG002, HG005 and T2T-CHM13 carry no superpopulation label and are not included.

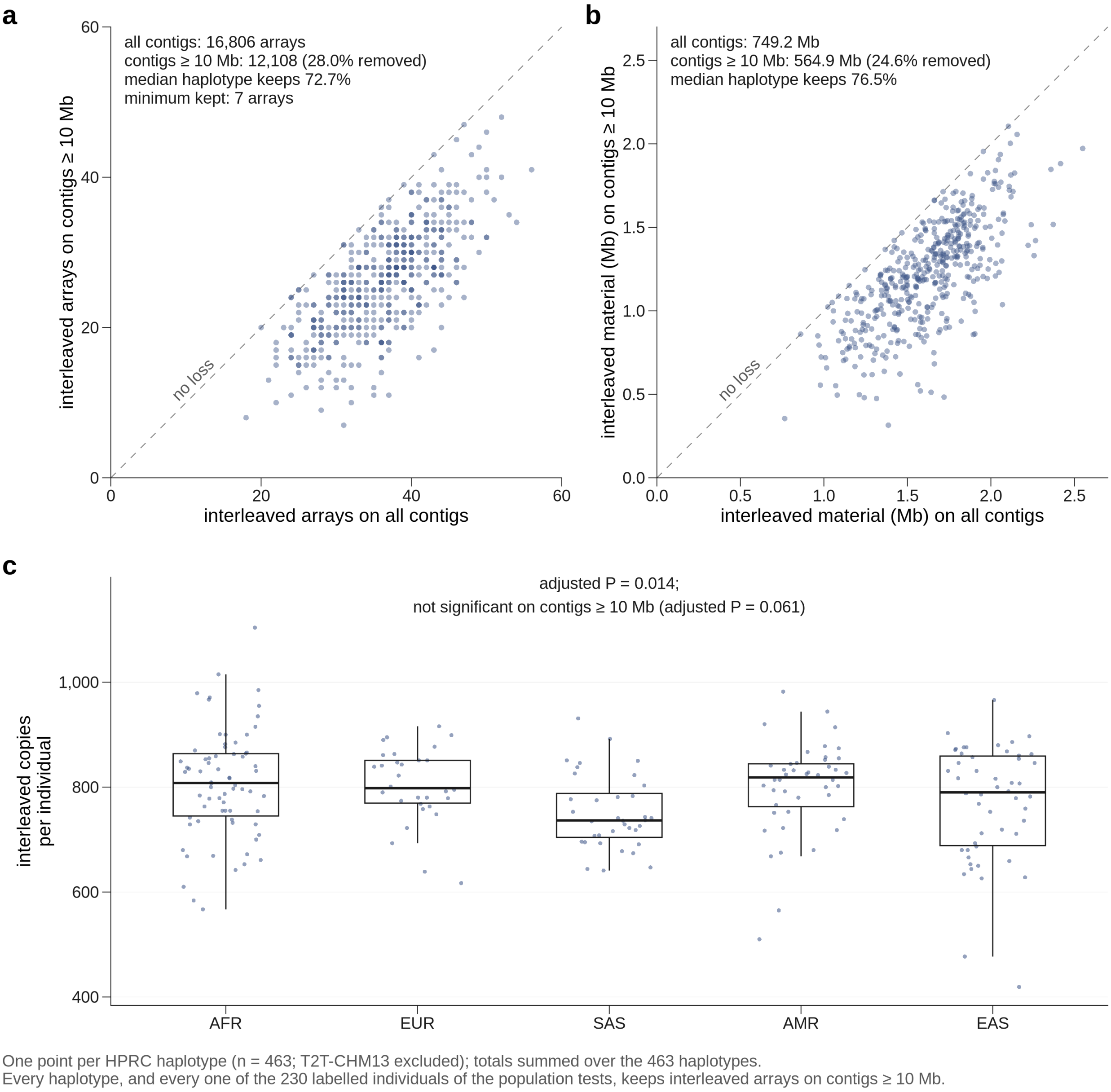


**Fig. S3. Interleaved arrays retained on contigs of at least 10 Mb, and interleaved copies per individual by superpopulation.** (a) Number of interleaved arrays per HPRC haplotype, counted on all contigs (x axis) and on contigs of at least 10 Mb only (y axis). (b) Total sequence between consecutive D4Z4-like copies of the interleaved arrays of each haplotype (summed intervening sequence; Additional file 3: Data S3, column intervening_bp; not the span of the arrays or their D4Z4-like content), in Mb, counted on all contigs (x axis) and on contigs of at least 10 Mb only (y axis). In a and b, one point per haplotype (n = 463; T2T-CHM13 excluded) and interleaved arrays as defined for Fig. 2; dashed line, y = x (no loss). The 10-Mb restriction is one of the confound controls (Methods; Supplementary Methods SM8). (c) Number of interleaved D4Z4-like copies per individual (y axis), both haplotypes summed, by superpopulation (x axis) (AFR n = 70, EUR 30, SAS 36, AMR 44, EAS 50). Boxes, median and interquartile range (IQR); whiskers, 1.5 × IQR; the adjusted P values of the Kruskal–Wallis test on all contigs and on contigs of at least 10 Mb are shown (Supplementary Note 2).

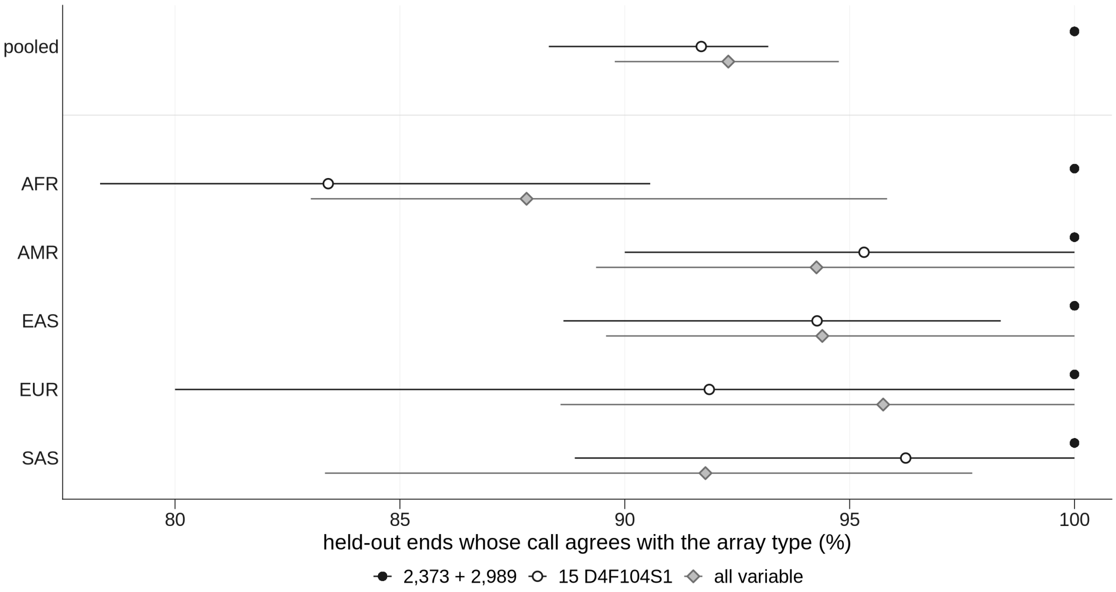


**Fig. S4. Agreement of the two proposed upstream positions, of the 15 published D4F104S1 positions and of all variable positions with the array type of the reconstructed ends, held out by individual, per superpopulation.** Agreement is the share of held-out ends whose call agrees with the array type, for the 772 placed ends of the restricted census (201 individuals) that carry a probe window and a 4-type or 10-type array; scoring over 20 random splits by individual is described in Supplementary Methods SM6. Points, mean over the 20 splits; bars, lowest to highest split. Filled circles, positions 2,373 and 2,989 (proposed). Open circles, the 15 D4F104S1 positions of the published nomenclature [1, 2]. Gray diamonds, a lookup over all 142 positions of the probe window that vary among these ends. Superpopulations from the 230-label manifest: AFR 210 ends (57 individuals), AMR 154 (39), EAS 174 (45), EUR 91 (24), SAS 135 (34); the pooled row also includes the 8 ends of HG002 and HG005, which carry no label. In-sample fits are in Additional file 2: Table S8.

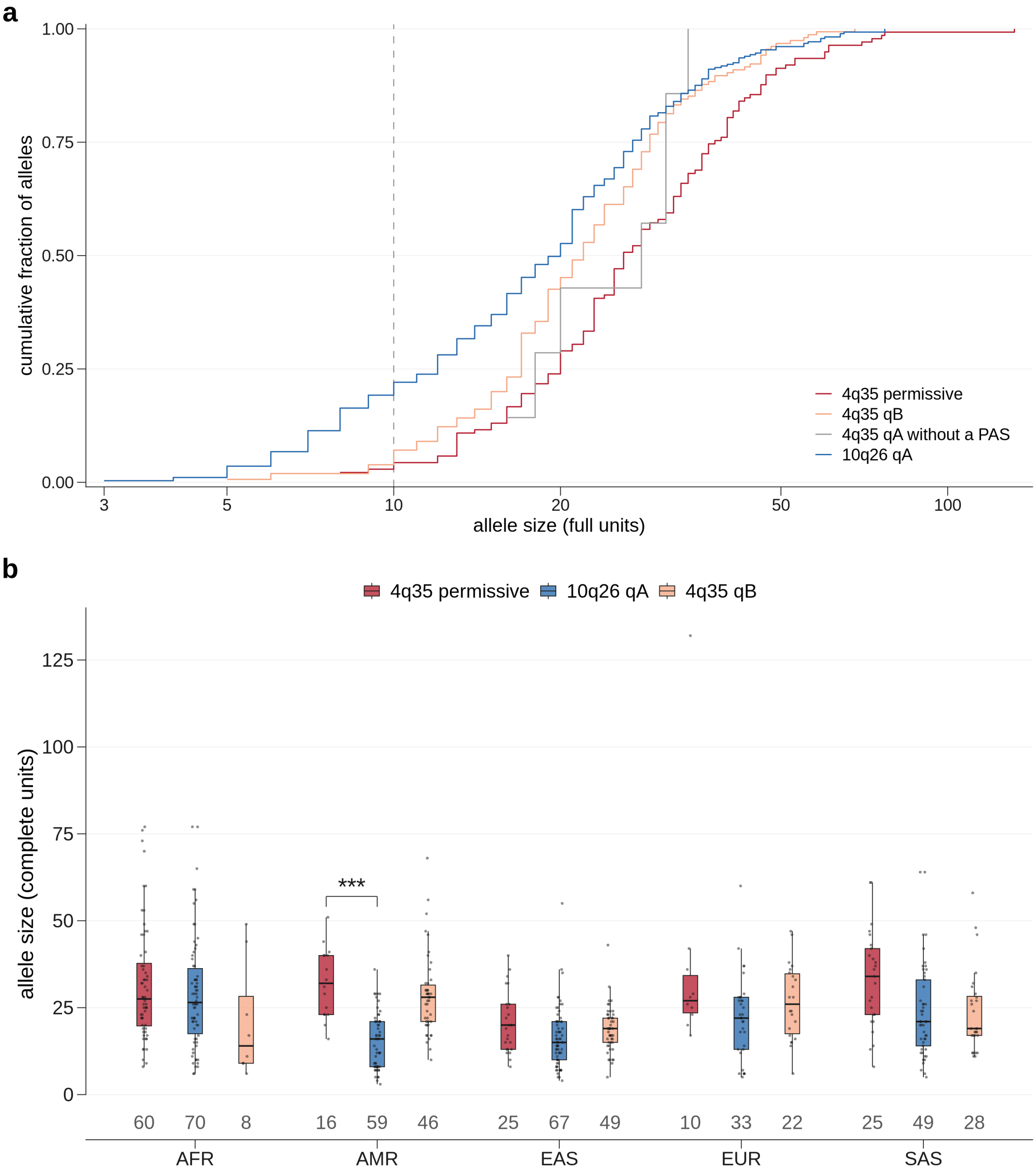


**Fig. S5. Allele-size distributions by allele class and by superpopulation on the restricted census.** (a) Empirical cumulative distribution of allele size, in full units (complete units of at least 3,100 bp plus split merges; log scale), for the alleles of the restricted census in the one-array model that are assembled on one contig, so that their size is exact, and whose array type matches the locus, by class: 4q35 permissive (permissive alleles at 4q35: 4-type array, qA end and a PAS at the pLAM position; $n = 138$), 4q35 qB (155), 4q35 qA without the canonical pLAM polyadenylation signal (PAS; 7; this class includes the 4A161L variant, Supplementary Note 4) and 10q26 qA (281). Dashed line, the short-allele threshold of 10 units. (b) Allele size by superpopulation for the alleles of (a), in three classes: 4q35 permissive, 10q26 qA and 4q35 qB. n is given below each box; boxes, median and interquartile range (IQR); whiskers, 1.5 × IQR. Not shown: 4q35 qA alleles without the canonical pLAM PAS, and alleles without a superpopulation label. Test: two-sided Mann–Whitney test of permissive against 10q26 qA alleles within each superpopulation, Bonferroni-corrected for 13 comparisons (Additional file 3: Data S25). Only groups of at least 10 alleles were tested. ***, $P < 0.001$ (Supplementary Note 5).

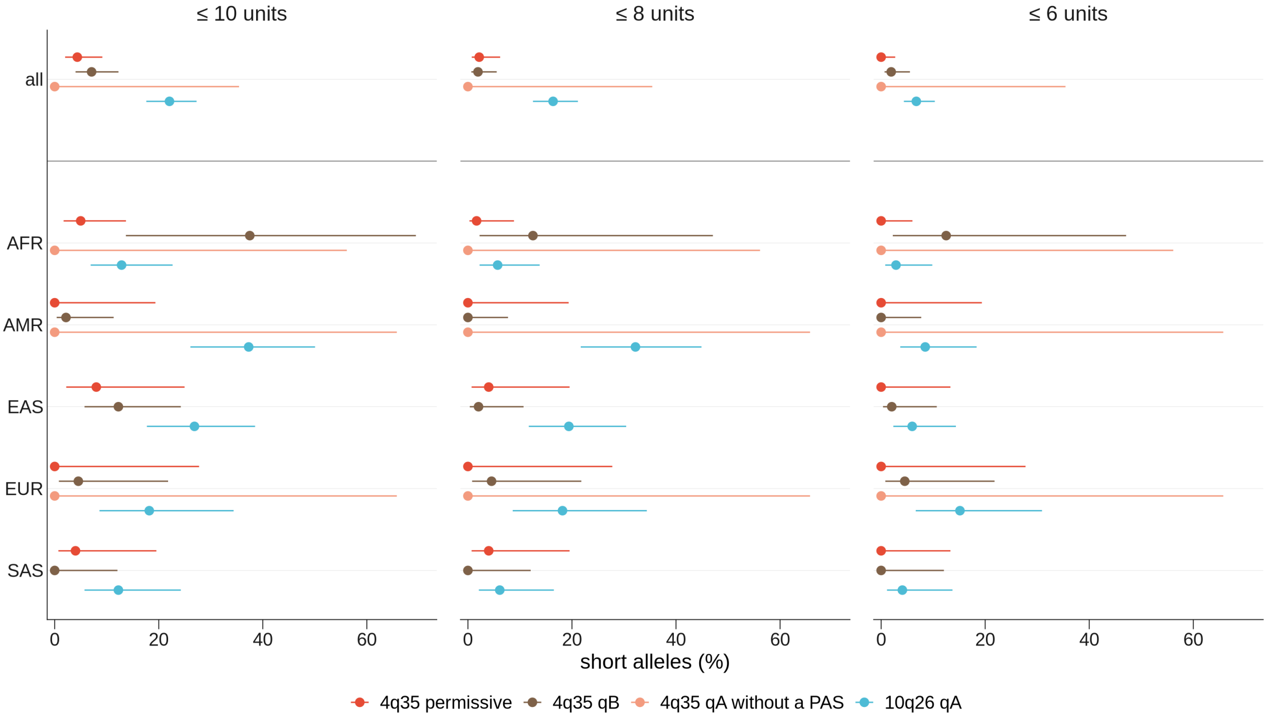


**Fig. S6. Fraction of short alleles at thresholds of 10, 8 and 6 full units, by superpopulation.** Fraction of alleles with at most 10, 8 and 6 full units (columns) per superpopulation and allele class, for the alleles and classes of Fig. S5a (restricted census, one-array model, assembled on one contig, array type matching the locus), with superpopulations from the 230-label manifest; points, fractions; bars, Wilson 95% confidence intervals. The pooled row (all) includes the alleles of haplotypes without a superpopulation label and is therefore not the sum of the five. Counts per class, superpopulation and threshold are in Additional file 3: Data S14 (Supplementary Note 5).

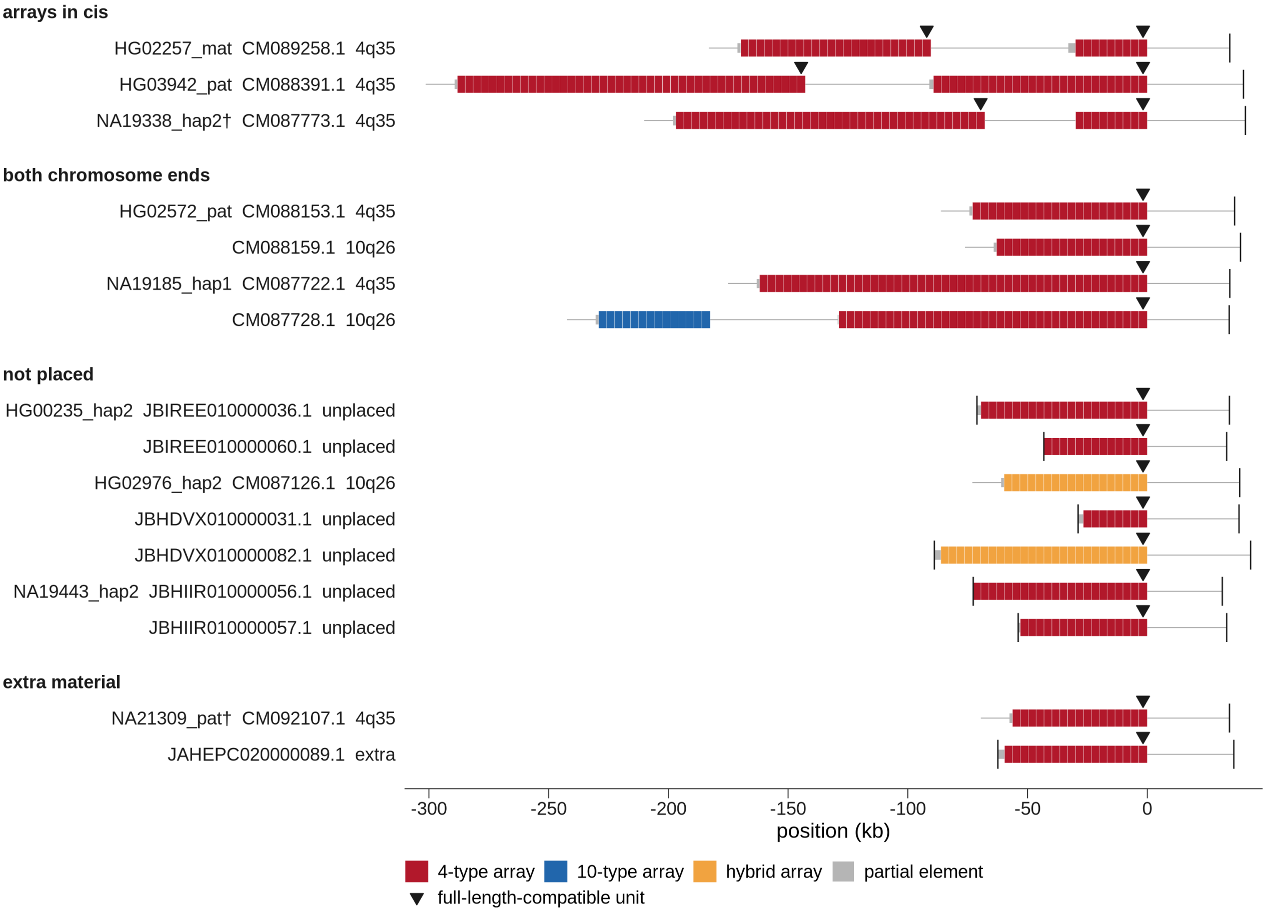


**Fig. S7. Units compatible with full-length DUX4 in cis and at both chromosome ends: genome tracks of every HPRC haplotype carrying two or more such units.** Each row is a contig carrying a unit compatible with full-length DUX4 (triangle; criteria in Supplementary Methods SM7), labeled with the haplotype, the contig accession and the place of the contig on the allele reconstruction (4q35 or 10q26 allele, unplaced terminal-array material, or extra material). Complete units (at least 3,100 bp) are colored by the type of the terminal array that holds them (4-type, 10-type, hybrid); gray, partial elements. Position, in kb, is measured from the end of the most distal such unit on the contig, in the contig’s own orientation; each contig is drawn from 12 kb before its first terminal array, or from its start, to its distal end, and vertical bars mark contig ends (chromosome-scale contigs continue beyond the left end of the row). Rows are grouped by the place of the units on the reconstruction: arrays in cis on one 4q35 allele, both chromosome ends, terminal-array material not placed, and extra material (Supplementary Note 6). Dagger, individual outside the restricted census (Supplementary Note 3).

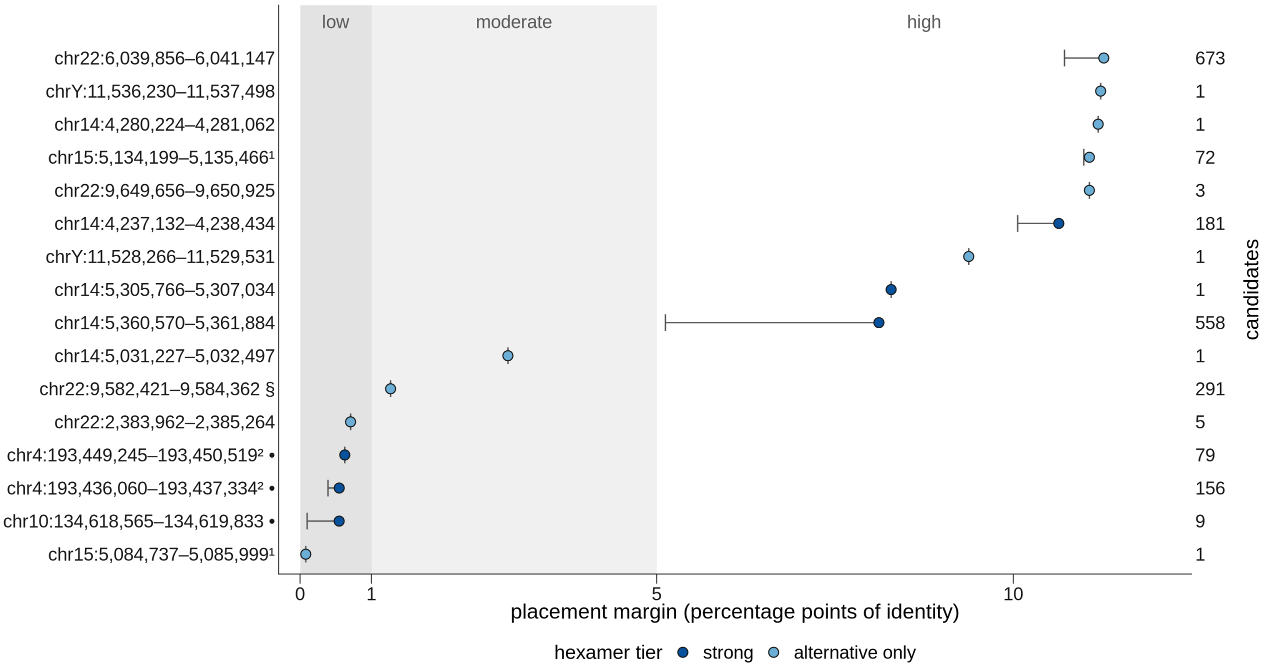


**Fig. S8. Placement margins of the candidates on T2T-CHM13 (difference in percent identity between the best placement and the best placement on another chromosome).** For each T2T-CHM13 placement locus of the 2,033 stratum (a) candidates (Supplementary Note 6), the median (dot) and the minimum (tick) of the margin by which the best placement exceeds the best placement on a different chromosome, in percentage points of identity; the segment joins them and is not an interval, and no maximum is recorded. Right axis, number of candidates at the locus. Shading, margin bands: low (less than 1), moderate (1–5) and high (more than 5 percentage points). Dark blue, loci carrying strong-tier candidates (AATAAA, ATTAAA); light blue, alternative tier only (AGTAAA, CATAAA, TATAAA). The 16 loci form 14 positions: superscripts 1 and 2 mark the two loci of one chr15 position and of the chr4 position. Bullets, the 4q35 and 10q26 terminal arrays, where the allele reconstruction supersedes placement. Section sign, the chr22 position whose margin requires a placement-confidence caveat (Supplementary Note 6). Rows are positions on the reference template, not loci of an individual. Counts include T2T-CHM13.

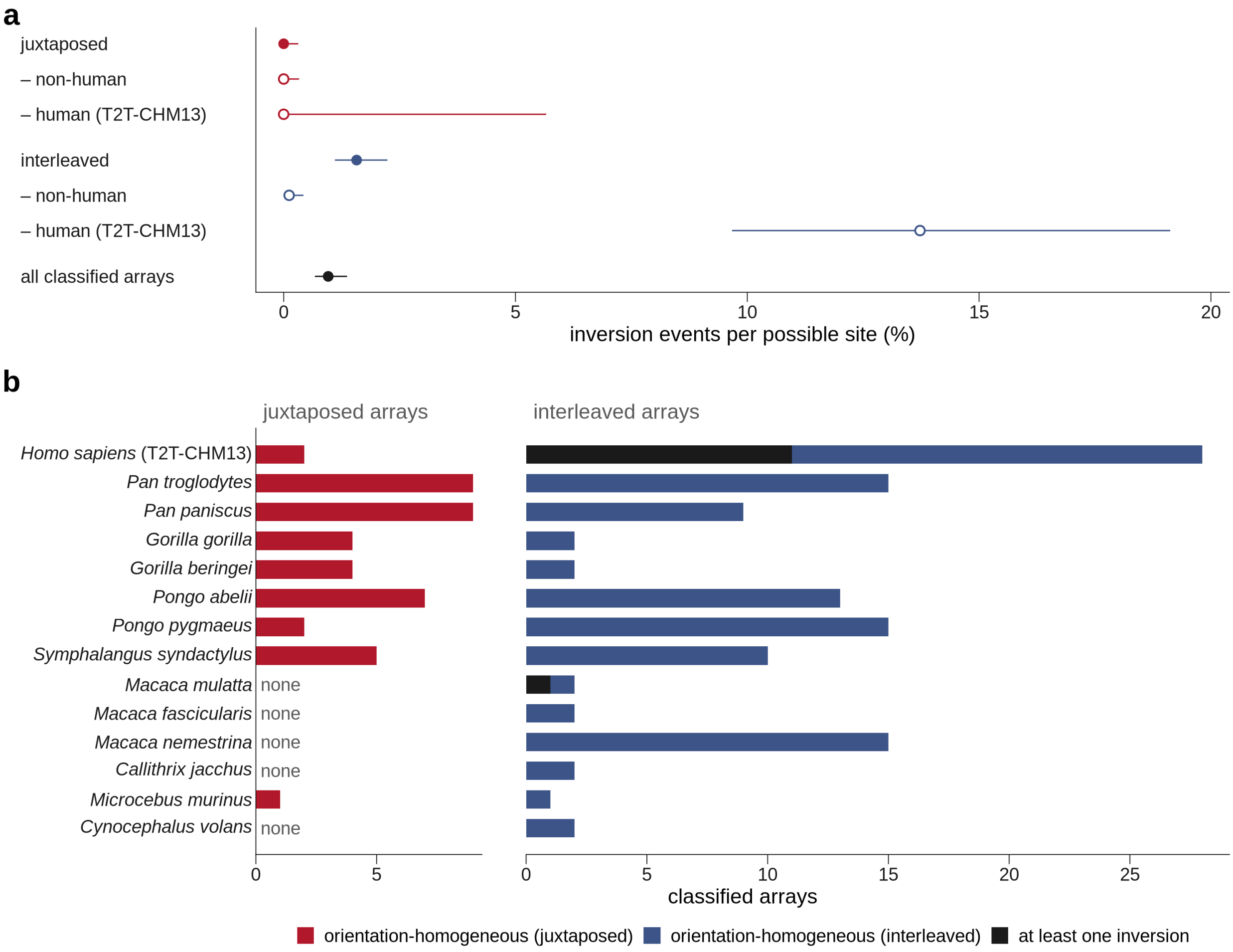


**Fig. S9. Orientation of DUX4-like open reading frames within arrays: inversion events per possible site, juxtaposed against interleaved, human and non-human.** Arrays are the classified cross-species arrays of Fig. 5 (161 arrays in 14 species; human, T2T-CHM13; Lemur catta has no proto-array). (a) Inversion events (changes of strand) per possible site (junction between adjacent DUX4-like open reading frames within an array; Supplementary Methods SM9), with Wilson 95% intervals; filled points, all juxtaposed arrays, all interleaved arrays and all classified arrays; open points, their non-human and human (T2T-CHM13) subsets; red, juxtaposed; blue, interleaved; black, all classified arrays. The intervals treat sites as independent and therefore understate the uncertainty. (b) Classified arrays per species and architecture; bar length, number of arrays; black, arrays with at least one inversion; none, no classified array of that architecture. Counts by species and architecture are given in Supplementary Note 7.

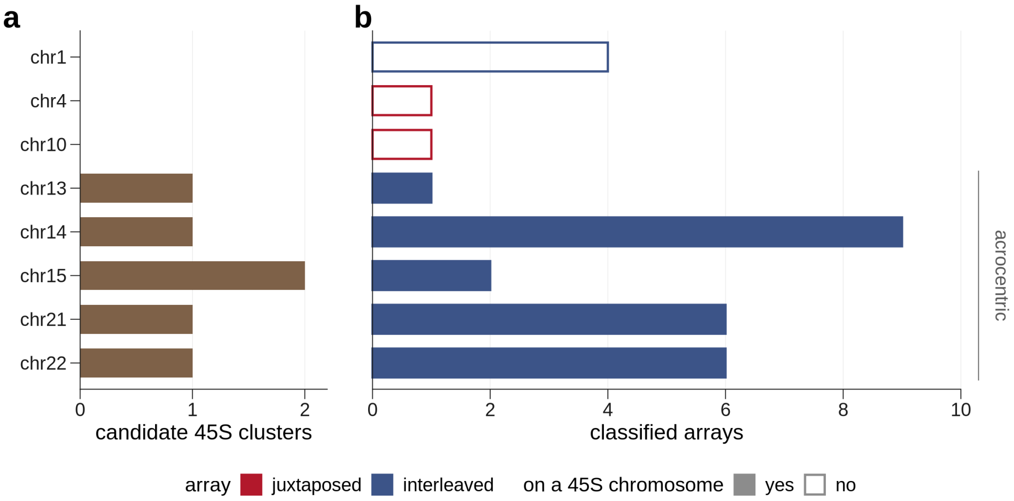


**Fig. S10. T2T-CHM13 chromosome partition of classified arrays and candidate 45S clusters**. (a) Number of candidate 45S rDNA clusters on each T2T-CHM13 chromosome that carries a classified array or a cluster. (b) Number of classified arrays on the same chromosomes by architecture (red, juxtaposed; blue, interleaved); filled bars, arrays on a chromosome carrying a candidate 45S cluster; open bars, arrays on a chromosome without one. In T2T-CHM13 each contig is a whole chromosome, so sharing a contig means lying on the same chromosome. Arrays are the classified arrays of Fig. 5 (Methods; 30 classified arrays in T2T-CHM13: 28 interleaved and 2 juxtaposed); they are defined on DUX4-like loci and are not the arrays of D4Z4-like copies of Fig. 2.

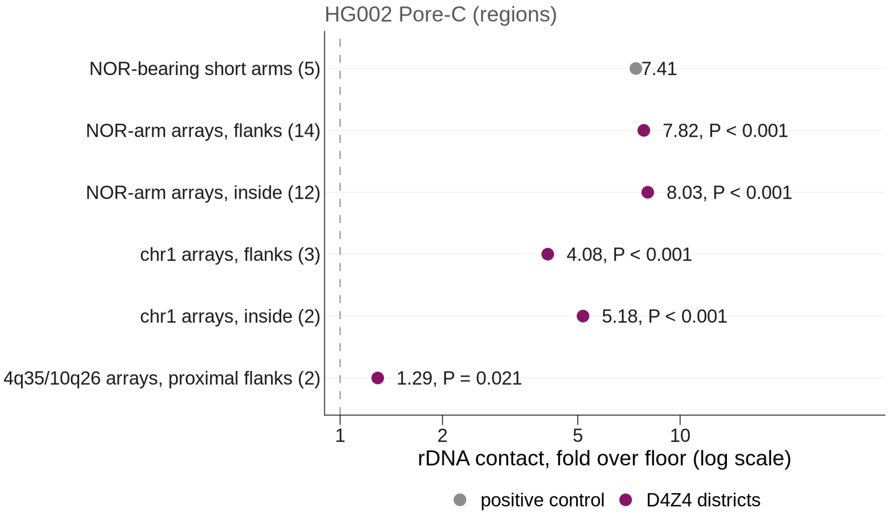


**Fig. S11. rDNA contact of D4Z4 districts in HG002 Pore-C.** Fold over the floor of the rDNA-contact rate of D4Z4 districts, HG002 Pore-C on the haploid reference. The floor is the pooled contact rate of ordinary sequence on the same chromosome (Supplementary Methods SM10); regions are given in brackets. Gray: NOR-bearing short arms (positive control). Purple: D4Z4 districts. Dashed line: the floor. P: one-sided run test (10,000 permutations; nominal P values). Other datasets are in Additional file 3: Data S21. District = array with flanks; contact of the array cannot be separated from that of its neighborhood (Supplementary Note 9).

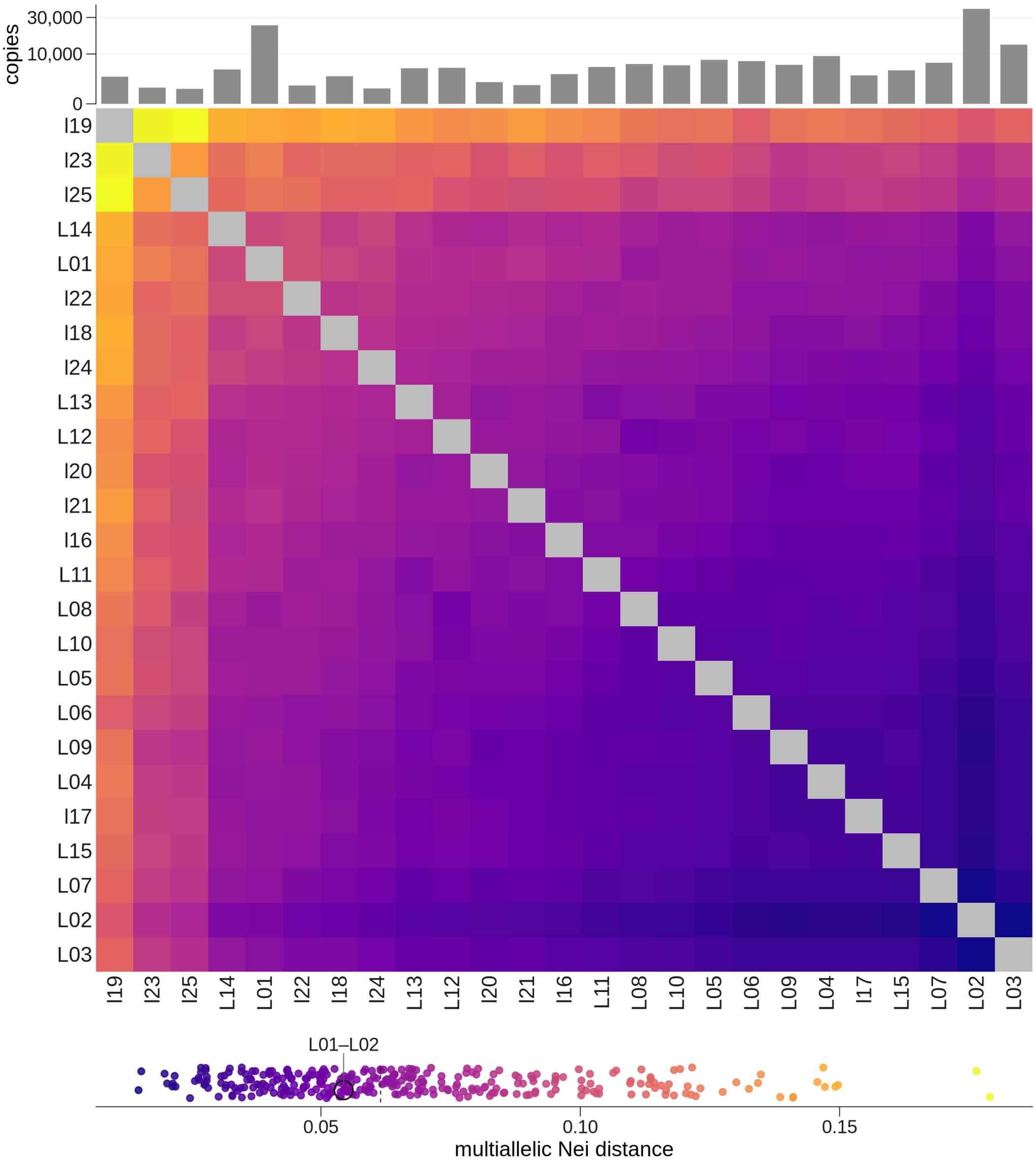


**Fig. S12. Multiallelic Nei distances between the 25 lineages. Multiallelic Nei distance between the 25 lineages (L01–L15 and minor lineages l16–l25) over the 2,658-position shared core.** Rows and columns are ordered by UPGMA clustering, for display only. Gray diagonal, self-comparisons. Top: copies per lineage, on a square-root axis. Bottom: all 300 lineage pairs on the matrix color scale, with vertical jitter. Dashed line, median; circle, the L01–L02 pair. Counts and distances include T2T-CHM13. See Supplementary Note 1 and Supplementary Methods, SM2.

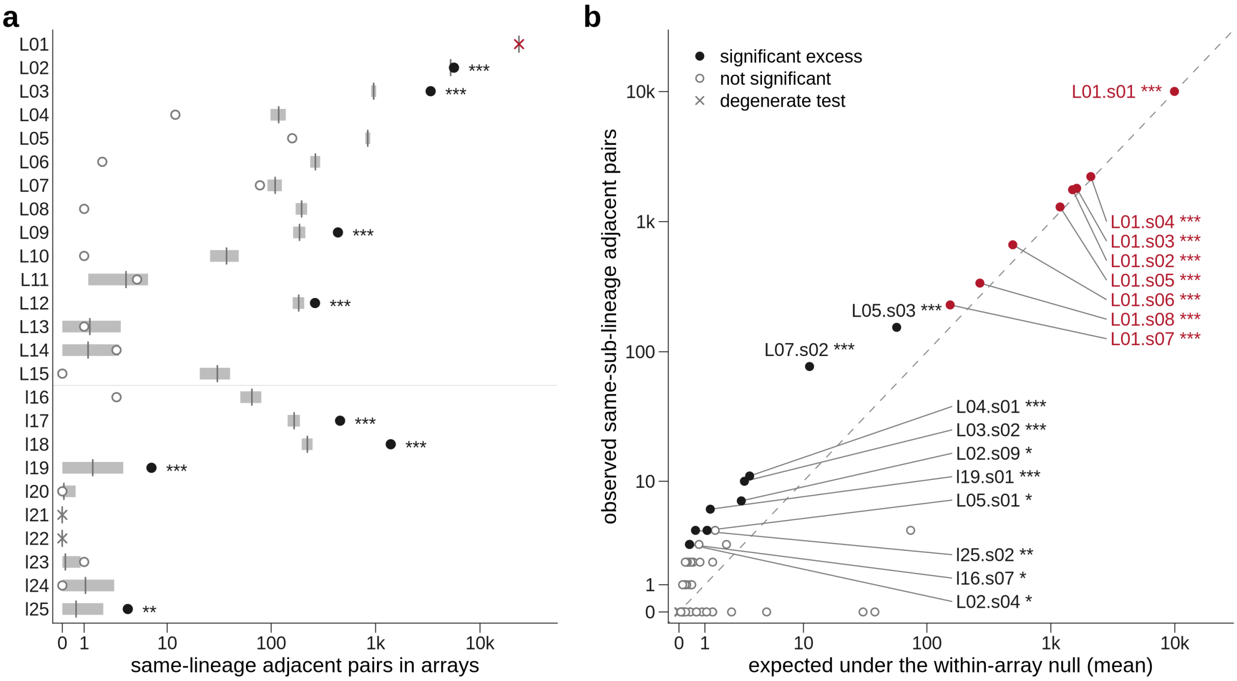



**Fig. S13. Within-array ordering excess by lineage and sub-lineage: observed same-lineage adjacencies against the within-array permutation null.** Number of adjacent pairs of units of the same lineage (a) or sub-lineage (b) inside the 18,001 arrays of the full catalog (17,963 HPRC, 38 T2T-CHM13), against the within-array permutation null (100,000 permutations; Supplementary Methods SM3). (a) The 15 lineages and 10 minor lineages: gray bars, null mean ± 2 SD (truncated at 0); vertical ticks, null mean; circles, observed. (b) The 147 sub-lineages with at least one labeled unit in an array (L15.s02 and l21.s02 have none), observed against the null mean; dashed line, equality; red, the eight L01 sub-lineages. Filled circles and asterisks mark an excess under the one-sided test, Benjamini–Hochberg-corrected (Supplementary Methods SM3): * FDR < 0.05, ** FDR < 0.01, *** FDR < 0.001. Open circles, not significant. Crosses, degenerate tests (null SD 0), in which permutation cannot change the count: L01, l21 and l22 in (a); in (b), 76 sub-lineages with no same-sub-lineage pair in either the observed or any permuted array, all at the origin. Axes are pseudo-logarithmic so that zero counts can be shown.

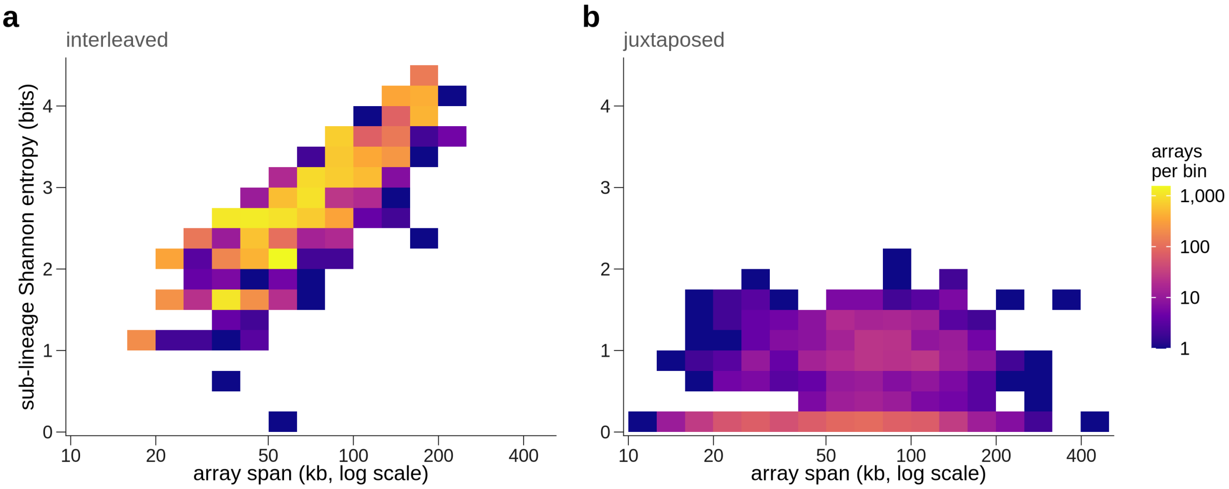


**Fig. S14. Array span against sub-lineage entropy in interleaved and juxtaposed arrays.** Genomic span against the Shannon entropy of the sub-lineage composition (bits; units with a unique sub-lineage call) for the 18,001 arrays of the full catalog (T2T-CHM13 included), as numbers of arrays per bin (0.1 log10 units of span by 0.25 bit; logarithmic color scale). Panels show separately (a) the 16,842 interleaved arrays (36 of them in T2T-CHM13) and (b) the 1,159 juxtaposed arrays (2 in T2T-CHM13; 1,156 dominated by L01); architecture is assigned at an abutting fraction of 0.5. Spearman correlations are given in Supplementary Note 2; P values are two-sided, descriptive and unadjusted (Supplementary Methods SM3).

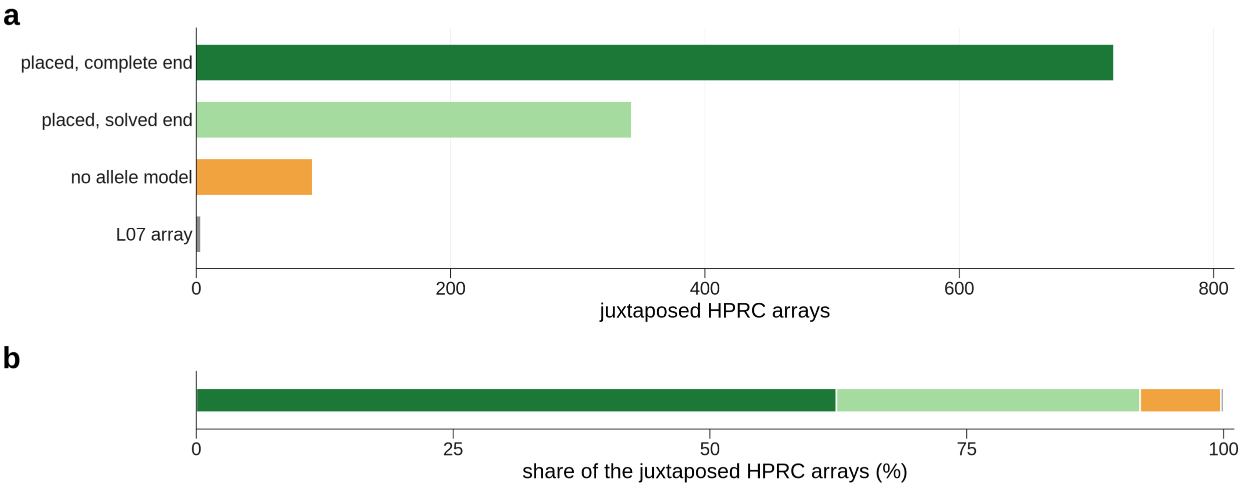


**Fig. S15. Juxtaposed HPRC arrays against the reconstructed 4q35 and 10q26 alleles.** The 1,157 juxtaposed HPRC arrays by their position in the allele reconstruction, as numbers of arrays (a) and as shares of all 1,157 (b; colors as in a, in the same order). Placed, complete end: arrays of a placed terminal allele at a completely assembled chromosome end, an end counting as completely assembled when its allele status is complete. Placed, solved end: arrays of a placed terminal allele at an end solved from fragments or without an assembled telomere. No allele model: arrays on terminal-array material that no allele model could take. L07 array: the recurrent L07 array, which is not a terminal array. T2T-CHM13 is not included.

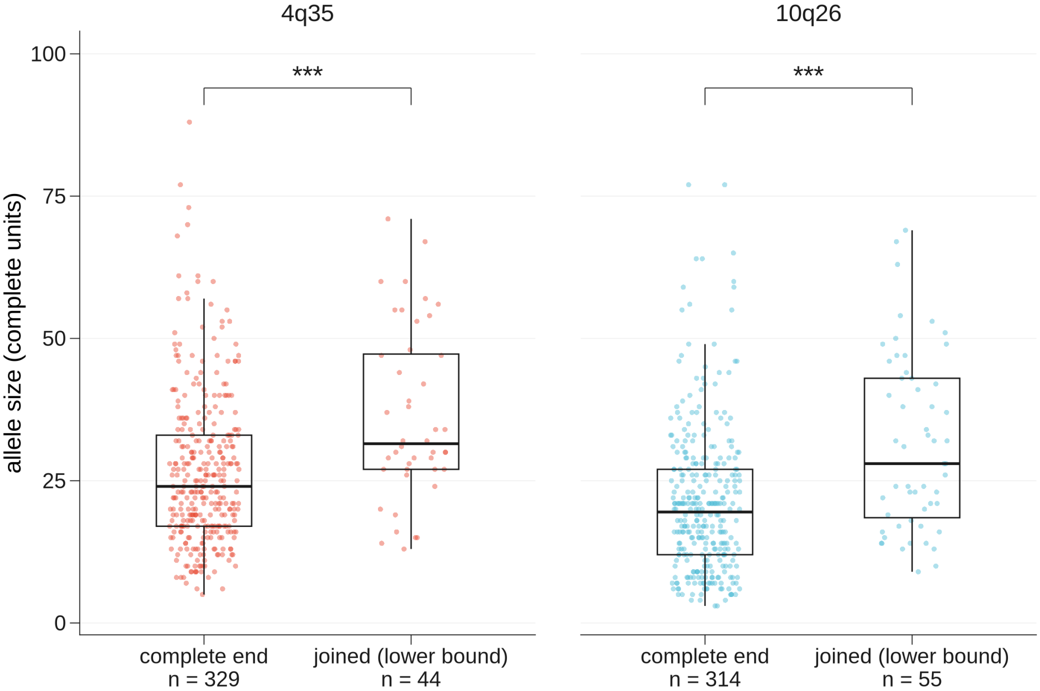


**Fig. S16. Allele size of complete chromosome ends against alleles joined from two or more contigs.** Allele size, in units, of single-array alleles whose composition matches the locus. Complete ends are compared with alleles joined from two or more contigs (lower bound). n, alleles; boxes, median and IQR; whiskers, 1.5 × IQR; points, alleles (jittered). Two-sided Mann–Whitney test: ***, $P < 0.001$. See Supplementary Note 3 and Additional file 3: Data S24.

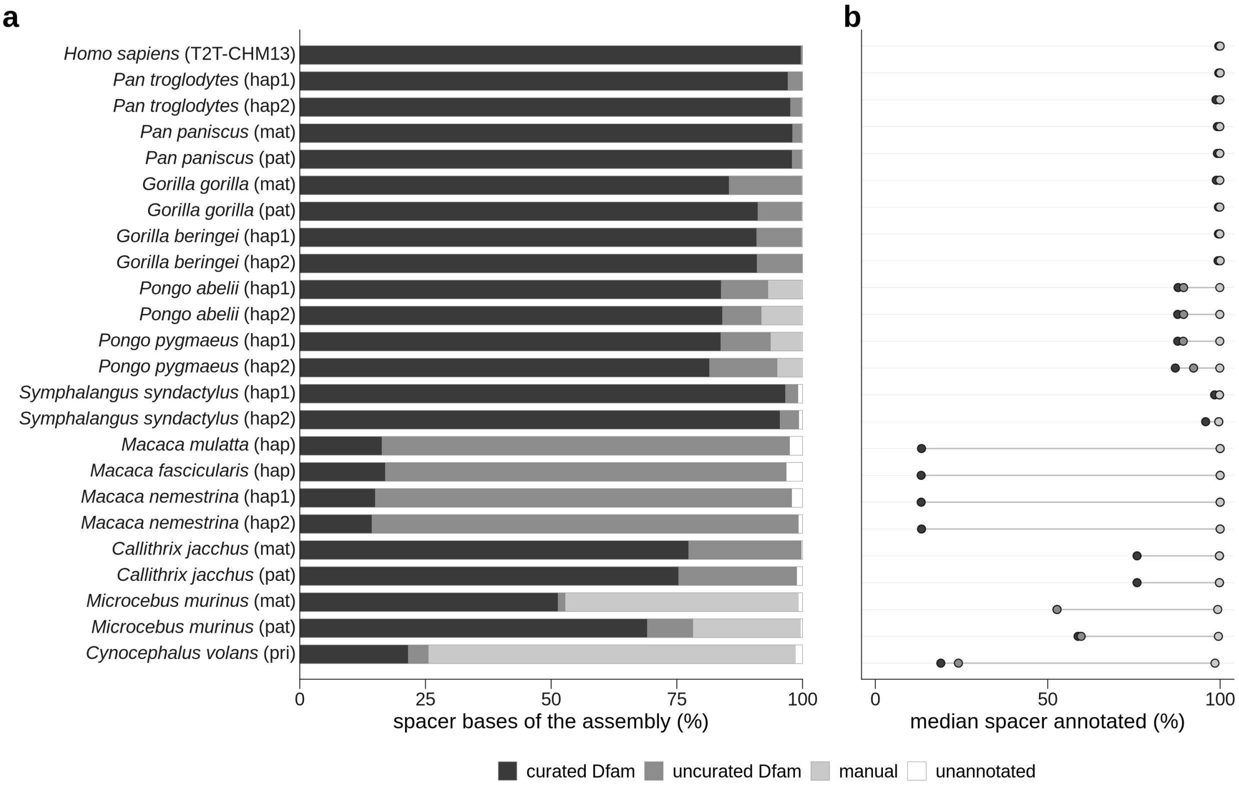


**Fig. S17. Annotation of the inter-ORF spacers in three layers.** Inter-ORF spacers (sequence between consecutive DUX4-like open reading frames inside a proto-array) are annotated in three layers: curated Dfam, uncurated Dfam and manual (Methods; Supplementary Methods SM9). One row per assembly in the phylogenetic order of Fig. 5a; human is T2T-CHM13 and the HG005 assemblies are excluded; ring-tailed lemur is not shown (no RepeatMasker run). (a) Fraction of all spacer bases of each assembly annotated by each layer, stacked; white, unannotated (3,623 spacers in 24 assemblies, 6–393 per assembly; counts per assembly in Additional file 3: Data S26). (b) Median over the spacers of each assembly of the annotated fraction after the curated layer (dark gray), after the curated and uncurated layers (mid gray) and after all three layers, the characterized fraction (light gray; Data S26 column median_frac_characterised).

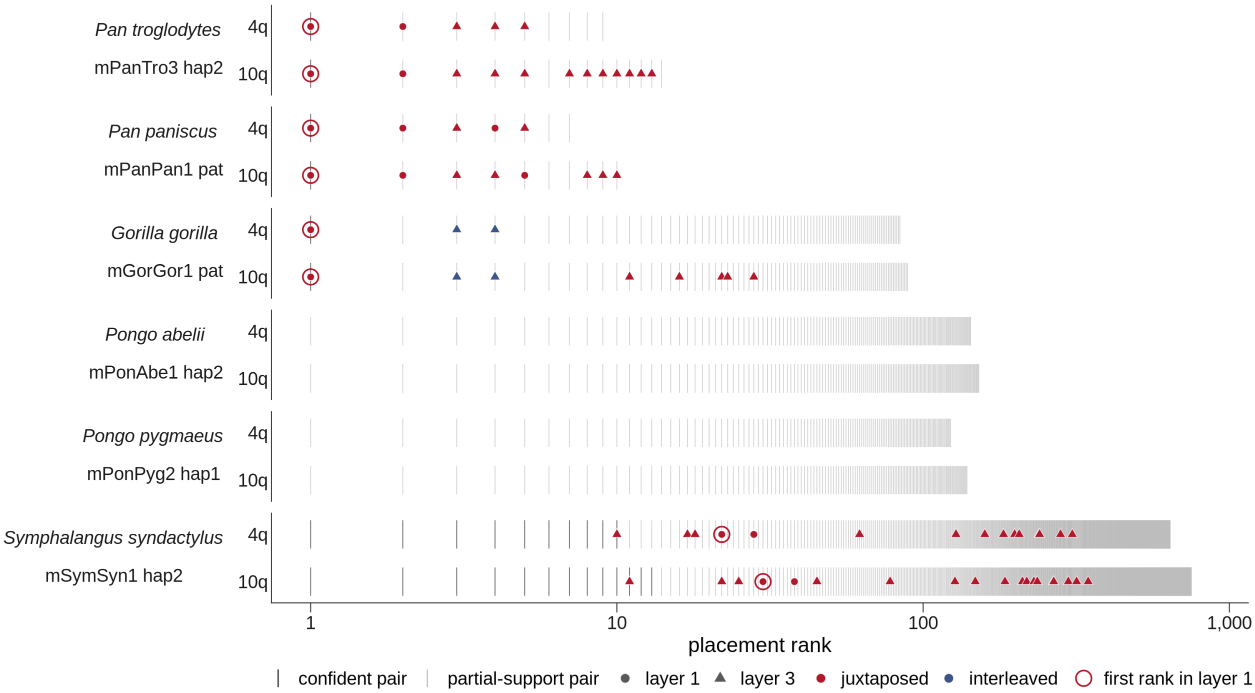


**Fig. S18. Placement ranks of the human 4q and 10q flanks in each ape assembly, with the placements marked by layer**. Projections of the 30-kb flanks of the T2T-CHM13 4q35 and 10q26 arrays onto one assembly per ape species (Methods; Supplementary Methods SM9). Each tick is one placement (a projected flank pair) at its rank among the placements of that flank in that assembly; rank 1 has the highest joint score (log10 axis). Black ticks, confident pairs; gray ticks, partial-support pairs. Marks give the reach layer at a vicinity distance D = 30 kb: circles, layer 1 (array bracketed); triangles, layer 3 (one end in the vicinity); red, juxtaposed array; blue, interleaved array. Unmarked placements reach no array (layer 4); no placement is in layer 2. Open circles, the first rank in layer 1. Placements per assembly and reach layer are in Additional file 3: Data S19 (Supplementary Note 8). The number of placements grows with assembly fragmentation and is not comparable between species.

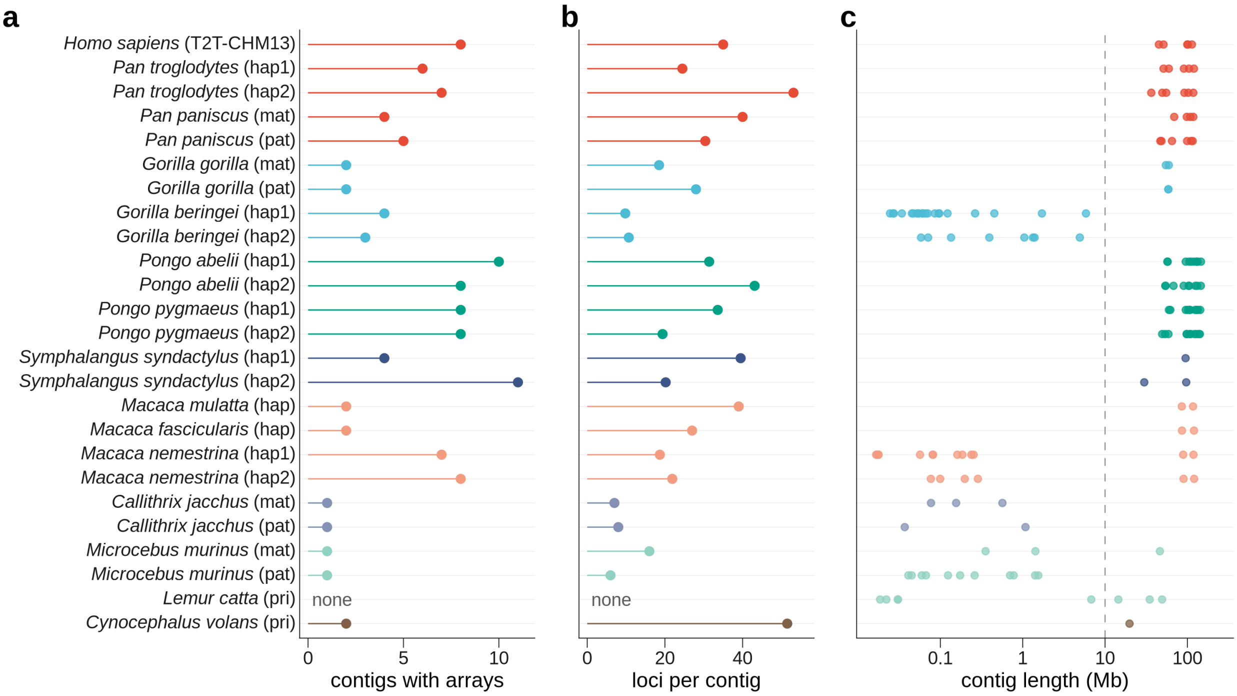



**Fig. S19. Per-assembly quality of the cross-species panel: contigs carrying classified arrays, classified loci per contig, and lengths of the contigs carrying candidate 45S clusters.** One row per assembly (haplotype) of the cross-species panel, in the phylogenetic order of Fig. 5a and colored by clade as in Fig. 5a; human is represented by T2T-CHM13, and the HG005 assemblies are excluded. Classified arrays (at least 5 DUX4-like loci; Methods) are counted in each haplotype, without de-duplication (164 arrays, 44 juxtaposed and 120 interleaved, in 24 assemblies). (a) Number of contigs carrying at least one classified array. (b) Classified DUX4-like loci per contig carrying a classified array. (c) Length of each contig carrying at least one candidate 45S cluster, one point per contig (log10 axis); dashed line, 10 Mb, the contig-length filter of Fig. 5e. The ring-tailed lemur assembly has no classified array (none, panels a and b) and appears in panel c only.

### Supplementary Notes

#### Supplementary Note 1. Catalog and taxonomy details

This note gives the details of the catalog and of the repeat taxonomy that the main text summarizes: the dependence of the catalog on assembly contiguity, lineage and sub-lineage abundance, the chromosome distribution of the lineages and of the L01 sub-lineages in the chromosome-level control assemblies, unit size by lineage, the distances between lineages, and the association of composition with superpopulation. Counts include T2T-CHM13 unless stated. The classifier, the sub-lineage thresholds and the distance computation are described in Supplementary Methods, SM2.

**Contig dependence.** The HPRC assemblies are resolved at the scale of chromosome arms, with a median of 81 contigs (range 23–205), an N50 of 135.4 Mb (104.6–156.2 Mb) and an N90 of 61.3 Mb (38.0–85.8 Mb), against 25 contigs, 150.6 Mb and 80.5 Mb in T2T-CHM13 (Additional file 3: Data S1; Fig. S1). Of the 242,963 D4Z4-like copies, 76.1% lie on contigs longer than 10 Mb, 21.9% on contigs of 1–10 Mb and only 2.1% on contigs shorter than 1 Mb (per assembly, 30.5–100% on contigs longer than 10 Mb, median 77.2%; Fig. S1d). Nonetheless, 138 contigs shorter than 1 Mb, in 111 of the 464 assemblies, consist for at least half of their length of D4Z4-like sequence, consistent with array fragments detached from their chromosome (Additional file 3: Data S22).

**Lineage and sub-lineage abundance.** Lineage abundance was uneven: L02 was the largest lineage, with 36,344 copies (21.33%), followed by L01 with 24,917 (14.63%) and L03 with 14,014 (8.23%), while the smallest, l25, comprised 907 copies (0.53%) (Fig. S12, top bar). To increase the resolution of the taxonomy, each lineage was then reclustered on the states that vary within it. By this approach we delineated 149 recurrent sub-lineages; 169,003 repeats (99.2%) were uniquely assigned to one of them.

**Chromosome distribution and unit size by lineage.** In the three chromosome-level control haplotypes (T2T-CHM13 and the two haplotypes of HG002), the 24 lineages other than L01 are all chromosome-admixed (Fig. 1c; Additional file 2: Table S2): the 16 with at least 20 copies in these assemblies each span 5 to 8 chromosomes, the most frequent accounting for no more than 40% of their copies, and the 8 smaller lineages, with 7–17 copies each, span 3 to 6. None of the 61 branches outside L01 that carry at least 20 copies of these assemblies is confined to a single chromosome (Additional file 3: Data S2). Within L01, besides L01.s01, which accounts for all 82 chr10 copies (Fig. 1d), the five other sub-lineages represented in this set occur only on chr4 and together account for all 101 chr4 copies, so that none is observed on both chromosomes. Two further sub-lineages, L01.s04 and L01.s08, are absent from the control set and therefore could not be tested. L01.s01 differed on average by 15 mutation states from the other L01 sub-lineages, which differed from one another by about 10, an observation consistent with the high sequence similarity reported between the 4qter and 10qter regions [3–5]. In size, all 742 repeats of 3,500–3,600 bp were L01 (Fig. 1e; Additional file 2: Table S3). The remaining lineages were centered on 2,800–2,900 bp, the most frequent size class in 23 of the 24. Most of them were as tightly distributed as L01 (interquartile range 12 bp, against 0–24 bp in 21 of the 24), so the lineages differ in where their unit size is centered rather than in how variable it is; only L06, L11 and L15 were considerably more variable in size.

**Genetic distances between lineages.** Multiallelic Nei distances [6] over the 2,658 core positions place the 300 lineage pairs between 0.0148 and 0.1790, with a median of 0.0615 (Fig. S12). Within this space L01 is not the most divergent lineage: its nearest lineage, L02 ($d = 0.0544$), ranks 120th of the 300 pairs, its second nearest, L03 ($d = 0.0596$), lies close to the median, and four lineages (I19, I23, I25 and L14) lie further from their own nearest lineage than L01 does. L01 therefore behaves as a discrete sequence class without a distinguished sister lineage, and its distinctiveness lies in characteristic size and organization rather than in sequence extremity. The matrix is not a phylogeny; the proximity of L02 to many lineages is not interpreted as ancestry (Supplementary Methods, SM2).

**Association of composition with superpopulation.** Across 459 haplotypes from the 230 HPRC samples carrying a superpopulation label, Bray–Curtis PERMANOVA on within-haplotype sub-lineage proportions detected a weak but significant association with superpopulation (9,999 sample-constrained permutations, pseudo-$F = 10.99$, $R^2 = 0.088$, $P \leq 0.0001$). Multivariate dispersion also differed between groups, AFR being the most dispersed (mean distance to centroid 0.2315, against 0.2004–0.2217 in the other groups; PERMDISP $F = 8.69$, $P = 0.0002$; Fig. S2). Both the location and the spread of the compositions therefore contribute to an effect that remains weak at the haplotype level. Frequency shifts between superpopulations are common and mostly small, in both directions, and the largest are in L01 and I19: nine of the ten descriptive enrichments of at least 1.5-fold occurred in these two lineages, and the tenth in I17 (I17.s05 in AFR, 1.55-fold); all but one (L01.s07 in SAS) were statistically significant (FDR $< 0.05$), the strongest being L01.s08 in AFR (2.94-fold). Across the taxonomy 270 of 743 tested sub-lineage by superpopulation associations were significant after FDR correction (131 enrichments and 139 depletions), so population-associated composition is not restricted to L01 and I19; only the largest effects are concentrated there.

#### Supplementary Note 2. Array census details

This note gives the details of the array census that the main text summarizes: the size and location of the arrays, the internal composition of the two architectures, the one recurrent array whose architecture and lineage disagree, the interstitial D4Z4-like locus of chromosome 10, the inverted D4Z4 copy of 4q35, and the amount of material in each architecture per haplotype with its confound controls. Array definitions and thresholds are given in Methods (Table 6). Here, as in the main text, the intervening sequence of interleaved arrays is the sequence between consecutive D4Z4-like copies of an array (Additional file 3: Data S3, column intervening_bp); it is neither the span of the arrays nor their D4Z4 content.

**Array size and location.** These rules identified 18,001 repeat arrays, 17,963 in the 463 HPRC haplotypes and 38 in T2T-CHM13, together comprising 209,767 of the 242,963 cataloged copies (86.3%); the remaining 33,196 copies are counted as dispersed and belong to no array according to this definition. Most arrays are of moderate size, with a median of 10 units spanning 61.0 kb, but they range from the five units imposed by the definition to 133 (Additional file 3: Data S3). In the three chromosome-level control haplotypes, each of the six juxtaposed arrays, the terminal arrays of chr4 and chr10, ends

30.2–31.6 kb from the chromosome end, and the 87 interleaved arrays on the short arms of the acrocentric chromosomes all lie within the first 12.2 Mb (Fig. 2b).

**Internal composition of arrays.** Over the full catalog, which includes the arrays of the reference, a permutation that preserves lineage abundance and array geometry (100,000 permutations) expects 55.5 arrays pure for a single lineage, 15.36 of them L01; the catalog contains 1,160, namely all 1,156 L01-dominated arrays and four short arrays of six units (Fig. 2e). Array size does not account for the contrast between the 1,156 L01-dominated arrays and the 16,845 others: the two classes span comparable distances (median 64.4 kb against 60.9 kb) but differ about twofold in how densely their units are packed (median 21 units against 10), as expected when units abut rather than being separated by intervening sequence. At sub-lineage resolution, only 634 of the 1,156 L01 arrays contain a single sub-lineage, and this uniformity is concentrated in L01.s01 (Fig. 2f); length does not explain it, since L01.s01 arrays carry a median of 18 units against 21 to 36 for arrays dominated by the other L01 sub-lineages. Where an L01 array does contain several sub-lineages, they occur in runs: under within-array permutation of the labels, all eight L01 sub-lineages are adjacent to themselves more often than expected (FDR $< 0.05$). Mixed arrays are not randomly ordered either. Four lineages (L02, L03, L09 and L12), four minor lineages (I17, I18, I19 and I25) and ten sub-lineages of lineages and minor lineages other than L01 remain adjacent to themselves more often than expected under the same permutation (FDR $< 0.05$), most strongly L03, with 3,367 same-lineage adjacencies against 960 expected (Fig. S13). The departure is small in absolute terms: the mean run of consecutive same-lineage units rises only from 1.28 to 1.31, so interleaved arrays carry short same-lineage segments rather than homogeneous blocks.

**Architecture and lineage.** Unit length alone reproduces the division of the HPRC arrays by lineage (Fig. 2a): all 1,154 arrays in which a strict majority of units is at least 3,100 bp long are L01-dominated (L01 holds the plurality of their assigned units; see Methods), and none of the remaining 16,809 is. The three juxtaposed arrays that are not L01-dominated are in fact one array recurring in three maternal haplotypes (HG02129, HG02514 and HG03831), identical in span (29,203 bp) and composition. Of its six units, three are at least 3,100 bp long and the three that could be classified are all L07 (sub-lineage L07.s04); only three of its five intervals abut, so that it is classed as interleaved at any stricter threshold. The array lies on contigs without a chromosome assignment in the array catalog, so its chromosomal location cannot currently be stated (Additional file 3: Data S3). Array span follows composition in interleaved arrays only: over the 16,842 interleaved arrays of the full catalog, span correlates with the Shannon entropy of the sub-lineage composition (Spearman $\rho = 0.87$; 0.87 on the 16,806 HPRC arrays alone) and negatively with the fraction of the dominant sub-lineage ($\rho = -0.77$), whereas in the 1,159 juxtaposed arrays the correlation is weak ($\rho = 0.23$) and the median entropy is 0 bits, against 2.58 bits in interleaved arrays. Entropy is bounded by log2 of the number of evaluable units, so part of the positive correlation is expected by construction (Fig. S14).

**The interstitial D4Z4-like locus of chromosome 10.** One interleaved locus falls outside this picture, and it distinguishes the two FSHD-associated chromosomes from each other. In all three chromosome-level haplotypes, chromosome 10 carries D4Z4-like copies just distal to its centromere, at 42.5–43.0 Mb, 85–100 Mb proximal to its terminal array, whereas chromosome 4 carries no D4Z4-like copy outside its terminal array (Fig. 2b). The asymmetry holds across the pangenome, and on the chromosome ends that are completely assembled (Supplementary Note 3): 335 of the 350 complete 10q26 ends carry D4Z4-like copies at a distance of 91.3–96.7 Mb, whereas none of the 351 complete 4q35 ends carries any, although 341 of them have more than 100 Mb of proximal sequence assembled (median 191.5 Mb) (Additional file 3: Data S4). The locus is interleaved in character and not terminal-like: its 3,460 copies on those ends are all shorter than 3,100 bp (median 2,817 bp, maximum 2,848 bp), none belongs to L01, and they belong to various lineages that make up the interleaved arrays. A median of 13 copies is present per end (range 3–28), and on 244 of the 335 ends at least five of them lie within 10 kb of each other and form an interleaved array, of a median of 10 units spanning 42.7 to 107.2 kb; on the other 91 the copies remain below the five-copy threshold of the catalog and are counted as dispersed. Of the 15 complete 10q26 ends without the locus, 11 have the whole chromosome assembled (134.3–135.5 Mb of proximal sequence) and carry no D4Z4-like sequence at that distance; 10 of these 11 are in AFR haplotypes, and both haplotypes of HG03471 lack it. The locus therefore provides positional evidence for chromosome 10 where it is present, complementing contig length, which can only exclude it; both are used in the allele reconstruction (main text; Supplementary Note 3).

**The inverted D4Z4 copy of 4q35.** A second local feature distinguishes the 4q35 side. A single D4Z4 copy, the inverted truncated unit that encodes DUX4c [7], lies 42.1–42.7 kb proximal to the first unit of the array, in the opposite orientation to the array, and it is present at all 351 complete 4q35 ends and at none of the 350 complete 10q26 ends. Its length is 1,664 bp in 348 of the 351, and longer in three (1,665, 1,675 and 3,323 bp, in HG00290_hap2, HG00146_hap1 and HG00133_hap2), so that the copy is a truncated D4Z4 unit of constant length rather than a variable element.

**Material per haplotype and dosage between superpopulations.** The amount of material in each architecture varies widely between haplotypes. The median HPRC haplotype carries 53 copies in juxtaposed arrays (range 15–163) and 400 in interleaved arrays (range 177–632), the latter distributed over 37 arrays (range 18–56) with 1.64 Mb (range 0.77–2.55 Mb) of intervening sequence between their copies, together with 70 dispersed copies (range 38–126) (Fig. 2c). Summed per individual, only the juxtaposed component differs robustly between superpopulations (Kruskal–Wallis test, $\varepsilon^2 = 0.30$, adjusted $P \leq 3 \times 10^{-4}$), remaining significant under each of six confound controls (Fig. 2d; Supplementary Methods, SM8). Juxtaposed content was highest in AFR (median 0.43 Mb per individual, 134 copies) and lowest in EAS (0.25 Mb, 80 copies), each differing from every other superpopulation (pairwise Mann–Whitney tests, adjusted $P \leq 0.02$), whereas EUR, SAS and AMR (0.33–0.37 Mb, 105–117 copies) could not be separated (adjusted $P \geq 0.11$). Interleaved copy number and the intervening sequence of interleaved arrays also differ ($\varepsilon^2 = 0.06$ and 0.05; adjusted $P = 0.014$ and 0.020; Fig. S3c), but not when the count is restricted to contigs of at least 10 Mb (adjusted $P = 0.061$), a restriction that removes 28.0% of the interleaved arrays (16,806 to 12,108), 23.4% of the interleaved copies (182,838 to 140,130) and 24.6% of the intervening sequence of interleaved arrays (749.2 to 564.9 Mb), while every haplotype keeps at least 7 interleaved arrays and every individual is retained (Fig. S3). The interleaved figures are therefore a census of what is assembled rather than a measure of what each genome contains. The effect sizes and adjusted P values of these tests at abutting-fraction thresholds of 0.5, 0.7 and 0.9 are given in Supplementary Note 10.

### Supplementary Note 3. Allele reconstruction details

This note gives the details of the reconstruction of the terminal 4q35 and 10q26 alleles that the main text summarizes: how contigs were assigned to the two terminal slots, the allele models and their counts, material left unassigned, the two levels of completeness, the L01 sub-lineages and restriction sites by locus, the structures of alleles with arrays in cis, including those joined across an assembly gap, the comparison of alleles solved from fragments with complete chromosome ends, the extra material, and the restricted census used for population analyses. Marker definitions are given in Methods and Table 6, and the solving rules in Supplementary Methods, SM4. Throughout this file, "qA without a PAS" denotes a qA end without the polyadenylation signal (PAS) at the canonical pLAM position; this class includes the published 4A161L variant, whose ATTAAA lies beyond the positions tested (Supplementary Note 4) [8].

**Assignment of contigs to the terminal slots.** Placement rested on the positional evidence described in the main text: contig length, the interstitial chr10 locus and the inverted D4Z4 copy (Supplementary Note 2). The inverted copy was present at all 253 complete 4q35 ends placed by the first two criteria and at none of the 335 complete 10q26 ends, and was therefore used as evidence of 4q35 where present, but never as evidence of 10q26 where absent. Contigs were then classed by their markers and assigned to the two slots, directly or by elimination, without use of repeat type (Methods; Supplementary Methods, SM4); a fixed order of preference chose between assignments for 6 ends.

**Allele models among the complete ends.** Complete chromosome ends account for 712 contigs (Additional file 3: Data S5), 588 of which are placed by positional evidence alone: 253 at 4q35 by contig length and 335 at 10q26 by the interstitial locus. These 588 ends support two allele models. In 569 the allele consists of a single array; in 19 it consists of two to five arrays in cis, always in the same orientation and separated by a spacer. The remaining 124 complete ends fit the same two allele models (119 and 5), so that of the 712 ends 688 carry a single array and 24 carry two (21), three (2) or five (1) arrays in cis. No complete end carried arrays in opposite orientation. Of the 712 ends, 701 were placed at 4q35 (351) or at 10q26 (350), 686 by direct evidence and 15 by elimination, the latter all at 10q26; 8 are 10q26-type ends on an acrocentric short arm, and 3 could not be placed. Each model can be described further by the composition of its arrays. Locus, model, composition and distal end together describe the 701 placed complete ends in 18 combinations (Fig. 3b; Additional file 3: Data S13).

**Unassigned material and solved haplotypes.** Material that was not placed falls into two classes (Additional file 3: Data S7). Ambiguous material could complete more than one end equally well: in the 28 ambiguous haplotypes the proximal starts of the ends were placed, but 54 pieces, 46 of them telomeric pieces, were left unassigned. Extra material is material that no end of its haplotype can take; it takes no slot and is described below. Of the 463 haplotype assemblies, 435 were solved uniquely and 28 remained ambiguous. Of the 435, 39 also carried extra material. In total, 920 of the 926 terminal slots received an allele, 896 by direct evidence and 24 by elimination; 6 slots remained empty, and in 2 of the 920 the material placed is a single partial element with no complete unit. The reconstruction also stratifies the juxtaposed arrays of the catalog: of the 1,157 in the HPRC haplotypes, 1,063 belong to a placed terminal allele, 721 of them at a completely assembled chromosome end and 342 at an end solved from fragments or without an assembled telomere, 91 lie on terminal-array material that no allele model could take, and 3 are the recurrent L07 array (Supplementary Note 2), which is not a terminal array (Fig. S15).

**Completeness.** Completeness was recorded at two levels: 840 slots are allele-complete, that is, proximal marker, array and distal end assembled, on one contig (730), joined from two or more contigs (106) or inferred as an allele split between a proximal piece and a telomeric piece (4), and 809 are telomere-complete; 803 are both. Among the 435 solved haplotypes, both alleles are allele-complete in 400 and both chromosome ends reach the telomere in 374 (Additional file 3: Data S6).

**L01 sub-lineages by locus.** With complete ends placed at both loci in several hundred haplotypes, the association between L01 sub-lineages and chromosome, established on three chromosome-level assemblies (Supplementary Note 1), could now be tested across the pangenome. The arrays of the 351 complete ends placed at 4q35 hold 9,525 complete units, all but 7 of them were L01. Within L01 4q35 placed repeat units, 180 (1.9%) belong to L01.s01, 8,454 (88.8%) to the other seven sub-lineages and 884 (9.3%) to no assigned sub-lineage. Conversely, at the 350 complete ends placed at 10q26 the picture is the mirror image: of 7,578 complete units, 7,005 (92.5% of the L01 units) belong to L01.s01, 477 (6.3%) to the other sub-lineages and 94 (1.2%) are unassigned, while 2 are not L01 (two-sided Fisher’s exact test, $P < 10^{-16}$). The asymmetry holds for every sub-lineage taken separately: 97.5% of the L01.s01 units lie at 10q26, and from 87.7% (L01.s05) to 100% (L01.s03) of the units of each of the other seven lie at 4q35. The BlnI/AvrII site CCTAGG is present in 9,991 of the 10,026 L01.s01 units and in 757 of the 12,140 other L01 units, and the XapI/ApoI site shows the converse pattern (main text; Additional file 3: Data S23) [9, 10]. Arrays are typed as 10-type, 4-type or hybrid as defined in the main text. Under this model, the units found at the other locus are explained by the composition of the arrays that carry them, which are either arrays of the other type, supporting the 4q–10q exchanges, or hybrid arrays. Both have been described before [11–14], and we observe them at frequencies in the range reported (main text, Table 2). At 10q26, 23 of the 367 arrays are 4-type; they hold 449 4-type units, that is 94% of the 477 at that locus, while the remaining 28 lie in the 2 hybrid arrays (17) or are minority units of 10-type arrays (11). At 4q35 the converse is rarer: a single one of the 363 arrays is 10-type, with 6 complete units, all L01.s01; the 9 hybrid arrays hold 143 L01.s01 units, 79% of the 181 at that locus; and 32 are minority units of 4-type arrays. Alleles at a further 16 haplotypes could be solved by assuming repeat homogeneity, that is, by joining a fragment to a placed, chromosome-scale contig only because the two carry arrays of the same repeat type. This was not done, in light of the observations described above, and these haplotypes therefore remained ambiguous.

**Alleles with arrays in cis, assembled and joined across an assembly gap.** Arrays in cis joined across an assembly gap may reflect assembly errors rather than allele structure; they are therefore described separately from those whose spacer is assembled. Alleles with arrays in cis are observed at both loci, 12 at each among the complete ends (Fig. 3b), and show recurrent structures. In 5 of the 12 at 4q35 the two arrays are separated by a spacer of 15,724–15,725 bp that begins with a 379 bp D4Z4 fragment at the junction with the proximal array; in 4 of the 5 the distal array is the shorter. In 6 of the 12 at 10q26 consecutive arrays are separated by 19,425–19,427 bp, a spacer that recurs between all consecutive arrays of the alleles with three and with five arrays; in all 6 the distal array is the shorter. Both spacers are assembled without a gap and are sequence of the locus itself: the 15.7-kb spacer is the start of a qA distal end without a PAS, and the 19.4-kb spacer is the first 19.4 kb of the allele’s own distal flank. Each recurs, nearly identical and with the same junction, in different individuals, all of them AFR. A longer array followed distally by a shorter one is the arrangement described for in cis D4Z4 repeat duplications, which are reported on 10 of 698 European control chromosomes (1.4%) and are enriched among patients with FSHD2 [15, 16]. In NA18570_hap1 the second array is preceded by a 74.1-kb spacer made of a 1.7-kb D4Z4 fragment and a copy, with one difference, of the 72.4 kb that precede the first array, the inverted D4Z4 copy and the proximal window included. In the other 12 complete ends with arrays in cis the arrays are separated by an assembly gap, a run of 100 bp to 81.7 kb of N, so that the spacer is not assembled; these gap-joined alleles are drawn hatched in Fig. 3b and are counted as an upper bound for arrays in cis. These alleles are reported as observed: in 6 of them the sequence before the gap is a complete distal end that terminates in a telomeric tract, so that the material beyond the gap lies past a chromosome end, and in 6, four of them among the former, the sequence beyond the gap contains an exact copy, 11.7 to 29.7 kb long, of sequence flanking the array at the same locus of the partner haplotype (5) or of sequence before the gap (1) (Additional file 3: Data S13). Among the 12 alleles with arrays in cis at 4q35, all 4-type throughout, both arrays end in a PAS-bearing unit in 3 (24 + 9, 39 + 9 and 44 + 27 units), all three joined across an assembly gap after a telomeric tract, the distal array alone in 2, and neither in the remaining 7, which are qA without a PAS (5) or qB (2); at 10q26 the only PAS among the 12 such alleles lies on the 4-type array of the single allele that combines arrays of different type, which is also joined across an assembly gap after a telomeric tract. Taking the two loci and both models together, 35 of the 701 placed complete ends carry material of the type of the other locus: a 4-type array at 10q26 (22), a hybrid array at 4q35 (9) or at 10q26 (2), a 10-type array at 4q35 (1), or two arrays of different type in cis (1). How the complete ends are read and named by the 4q/10q haplotype nomenclature is described in Supplementary Note 4.

**Alleles solved from fragments against complete chromosome ends.** The alleles solved from fragments show the same models and the same properties, and extend the census to the whole study set: the 219 of the 920 placed ends that are not complete chromosome ends (110 at 4q35, 109 at 10q26) are indistinguishable from the complete ends in the composition of their arrays, their allele model, their distal end and the reading of their window (Additional file 3: Data S24), except that at 10q26 the windows of the complete ends read names of both chromosomes more often (152 of 350 against 31 of 106; OR = 1.86, $P = 0.009$), and otherwise differ only in size. Within the single-array model whose composition matches the locus, the alleles joined from two or more contigs are longer than the complete chromosome ends (median at least 31.5 against 24 units at 4q35 and at least 28 against 19.5 at 10q26; Mann–Whitney test, $P = 2.4 \times 10^{-5}$ and $1.5 \times 10^{-6}$; Fig. S16), although their proximal pieces lie about as often on contigs of at least 100 Mb (42 of 44 and 52 of 55, against 321 of 329 and 304 of 314), so that whether an allele is assembled in one piece depends on its size rather than on the contiguity of the assembly, and short alleles are over-represented among the complete ends (Additional file 3: Data S24). Since repeat type was never used to solve or to place, the composition of the solved alleles serves as an indirect, independent check on the procedure: of the ends whose arrays are homogeneous in type, 205 of the 210 that are not complete chromosome ends carry the type expected at their locus, a proportion indistinguishable from that of the complete ends themselves (666 of 689), and the 24 ends placed by elimination carry the expected type in 24 of 24.

**Extra material.** Extra material is terminal-array material left over once the solve had given both terminal slots of its haplotype, 4q35 and 10q26, an allele: no end remained to take it, so it was reported but not placed (Supplementary Methods SM4 and SM5). It comprises 47 contigs in 39 haplotypes of 37 individuals, none of them in a haplotype with an empty slot (Additional file 3: Data S7). Ten of them are not 4q35 or 10q26 ends but ends of acrocentric short arms (Additional file 3: Data S11). Eight are complete: each carries a single D4Z4 unit with a qA end and a telomere, and its terminal 162–175 kb align to the 10q26 end of T2T-CHM13 (99.39–99.53% identity) before continuing into acrocentric short-arm sequence; two more have the same structure but end before the telomere. The ten lie in 9 haplotypes of 8 individuals, and in each of these haplotypes the 10q26 end is assembled separately and reaches the telomere. On two contigs the chromosome is placed by the contig itself: in NA19338_hap1 the end is the short-arm end of chromosome 14, assembled as one gapless contig from telomere to telomere, and in NA20282_hap2 it lies on a 97-Mb contig that continues as chromosome 15. For the other eight, the short-arm sequence does not directly identify the chromosome. The other 37 pieces, in 32 haplotypes of 31 individuals, share one property: all lie on short contigs, of 51–229 kb, whereas only 2 of the 920 placed ends lie entirely on contigs of that size. Each carries a single array, 22 10-type and 15 4-type, none of them hybrid. Fifteen are telomeric pieces without a proximal marker, 11 carry the array alone, 6 a proximal marker and the array, 1 a distal end without a telomere, 1 a proximal marker, the array and a distal end without a telomere, and 3 are complete chromosome ends. Four of them, the three complete ends (6, 19 and 30 units) and the 21-unit contig that lacks only its telomere, are the material that the order of preference left over when it gave the end to a proximal piece carrying direct evidence on a chromosome-scale contig. None of these extra pieces is an exact copy of sequence already assembled: none occurs anywhere else in the two haplotype assemblies of its individual (Supplementary Methods, SM5).

<u>Fragmentation combined with misphasing.</u> Ten pieces, in 8 haplotypes of 8 individuals, meet reading 2 (Supplementary Methods, SM5) and are compatible with fragmentation combined with misphasing. One of them, in NA18960_hap1, repeats without difference the 20.9 kb proximal to the partner’s 10q26 array, which stops after at least 4 units, and carries 30. In NA18747_hap1 the placed 10q26 allele is the end of a 136-Mb chromosome 10 contig that stops inside its array after at least 10 units. The extra contig overlaps it over 52.3 kb, with 17.6 kb of identical flanking sequence and 6 mismatches and 17 indel bases over the 34.7 kb of array, and continues it to 21 units and a qA end. The partner’s 10q26 is a complete 4-unit end. The two contigs are therefore compatible with fragments of one allele of the same haplotype.

<u>Unresolved pieces: assembly errors or mosaic alleles.</u> The remaining 26 pieces could be possible assembly errors, in the form of duplications, or alternative alleles carried by part of the cells, since somatic mosaicism of D4Z4 has been reported [13, 17]. The assemblies alone cannot tell the two apart. None of the 26 meets the criteria of a clear-cut mosaic candidate (Supplementary Methods, SM5). Only three are complete, and in each the end they could occupy is built on a proximal piece that stops inside its array. The closest is HG01346_pat, a complete 6-unit 4-type end that shares 12.3 kb of identical proximal sequence, and its proximal window, which reads 10B161T, with its haplotype’s 10q26 piece, which carries at least 34 units and no telomere. We leave the 26 pieces unresolved, either assembly errors or mosaic alleles (Additional file 3: Data S7).

**The restricted census.** The population comparisons, the allele-size comparisons and the count of short permissive alleles (main text; Supplementary Note 5) were made on the census restricted to the individuals whose assemblies carry no extra material that could reflect an assembly or phasing problem, or mosaicism at 4q35 or 10q26: we set aside the 31 individuals carrying a piece read as fragmentation combined with misphasing (8), as fragmentation within its own haplotype (1) or as unresolved (23; one individual carries pieces in two of these categories, so the three counts overlap), and kept the 6 whose only extra material is an end of an acrocentric short arm, that configuration being a placement and not an error. The restricted census comprises 201 individuals, 401 haplotypes and 802 terminal slots, 397 of the haplotypes carrying a superpopulation label.

#### Supplementary Note 4. Reading the 4q/10q nomenclature in silico

This note gives the details of the comparison between the assembled terminal alleles and the 4q/10q haplotype nomenclature that the main text summarizes: what the proximal window alone reads, the windows without a published sequence, two window positions that type the proximal segment, the complete names built from the published rules, and two distal markers read in silico. Unless stated, counts refer to the restricted census (Supplementary Note 3). The selection of the two window positions and the in silico S/L PCR are described in Supplementary Methods, SM6.

**The window layer.** The configurations of the terminal alleles (Supplementary Note 3) can be read against the nomenclature that names these haplotypes according to the published literature [1, 11]. A name joins four markers: the chromosome that carries the array, the distal end, the size of the SSLP and the restriction structure of the array (standard; hybrid, H or Hi; translocated, T); the 15 D4F104S1 positions characterize the published haplotypes but do not enter the name. We compared the nomenclature with the assemblies in two layers (Fig. 4b; Additional file 3: Data S9 and S10). The first asks what the proximal window alone reads against the published haplotype sequences [11]. Of the 797 placed ends of the restricted census, 791 carry a probe window and 790 were read in full: the window matches the published sequence of one name in 215, of several names of one chromosome in 312 and of names of both chromosomes in 230, mostly the group 4A166, 4A166H, 4C166H, 10A166 and 10A166H (147), and no published sequence in 33. Of the claims that the assemblies can score (main text), a single chromosome also agreed with the type of the array for 498 of 519 ends. The three ends with a wrong claim all read 4B163, in EUR and AMR haplotypes: two 4q35 alleles with a qA end, on a hybrid array (HG00146_hap1) and on a single array (HG01252_mat), and a 4-type array at 10q26 (HG00272_hap2). The 21 disagreements with the type of the array are all 4-type arrays at 10q26, read 10B161T (16), 10A176T (3) or 10A164 (2), 11 of them in SAS individuals: the window names the locus, and with it the published haplotypes that carry a 4-type array at 10q26, but it does not report the array. The other configurations do not make the window wrong; they make it blind. A window is read once per end, so the 16 hybrid arrays and the 25 alleles with arrays in cis read like ordinary haplotypes, mostly as several names (13 and 17). This is why the published descriptions of in cis duplication alleles rest on Southern blotting combined with molecular combing [15, 16], and why hybrid alleles were recognized by the restriction step rather than by the proximal markers [12].

**Windows without a published sequence.** Windows that read no published sequence are concentrated in one superpopulation: 25 of the 225 windows of AFR haplotypes against 8 of

557 elsewhere (OR = 8.6, $P = 1.5 \times 10^{-8}$), 23 of the 25 at 4q35. Eleven of them, all carried by AFR individuals, share the P10 window described in the main text (uncorrected P = $7.7 \times 10^{-7}$). All 11 are 4q35 alleles with a 4-type array (a single array in 10, arrays in cis in one); the nine with an assembled distal end are permissive and the other two have no assembled distal end; none is short. The same D4F104S1 sequence is thus found with a 4-type array at both loci: at 10q26 with the 161-bp SSLP of 10B161T, on 16 4-type arrays in AMR, EAS, EUR and SAS haplotypes, and at 4q35 with a 159-bp SSLP on these 11 AFR alleles. The window therefore reports the proximal segment, and in a recombinant subtelomere the segment and the array need not belong to the same chromosome, a reading consistent with the interchromosomal transfers inferred from the worldwide distribution of 4q and 10q haplotypes [11] and with the exchange of arrays between the two loci observed in population samples and reproduced experimentally [13, 18]. The other 22 windows without a published sequence are listed in Additional file 3: Data S9; we did not name them.

Origin of the P10 alleles. The recombinant reading is not the only one compatible with the data: the 11 P10 alleles, all in AFR haplotypes, could equally represent a proximal-segment lineage of their own. The assemblies did not distinguish these two readings, nor did they date any exchange (main text; Additional file 3: Data S9).

**Two denominators for the name–sequence comparison.** The main text compares the proximal window with the published sequence of its name for the ends of the restricted census where both exist: the window differs at 27 of 173 AFR ends against 8 of 494 ends of the other labeled superpopulations (OR = 11.2, P = $9.6 \times 10^{-11}$; Additional file 3: Data S9). The earlier, broader denominator also counted the ends whose name has no published sequence (9 AFR, 5 elsewhere) and one end whose D4F104S1 sequence was not fully observed; with the same 27 and 8 differing ends, it gives 27 of 182 against 8 of 500 (OR = 10.7, P = $2.1 \times 10^{-10}$). Both comparisons point the same way; the first is used throughout the main text.

**Two window positions that type the proximal segment.** The window can, however, read more than the published markers. We asked whether it contains a sequence that recovers what the restriction step provides in the genotyping of D4Z4 repeats at 4q and 10q, the type of the proximal segment. Two positions of the window, 2,373 and 2,989, agree with the type of the array for all 772 ends whose array is 4-type or 10-type (100%, and 100% in each of 20 random splits holding out 30% of individuals; the positions themselves were selected on all ends, so these values are not fully held out, Supplementary Methods SM6), against 91.7% held out for the 15 published D4F104S1 positions and 92.3% for a lookup over all 142 positions of the window that vary among these ends, which fits every end in sample and does not generalize (Fig. S4; Additional file 2: Tables S7 and S8). Like the restriction assay, the two positions type the proximal segment and not the chromosome: they call 4q-type all 23 proximal segments of the 4-type arrays at 10q26 and all 11 4q35 alleles with the P10 window, which is the composition of the array in both cases, and they therefore agree with the locus for 766 of 791 ends (96.8%), the 25 exceptions being the 23 ends that carry a 4-type array at 10q26 and 2 hybrid 10q26 ends. The two positions lie outside the 15 D4F104S1 positions read by the current nomenclature (window positions 3,224–3,611), so a single amplicon spanning window positions 2,373–3,611 would carry them together with the D4F104S1 positions, the SSLP requiring a second short amplicon (Additional file 2: Table S7).

**Reconstruction of complete nomenclature labels.** The second layer of the assessment asks how the complete nomenclature fares on the assembled alleles. We built for each end the name that the published rules give it, from the locus, the assembled distal end, the SSLP size and the restriction structure of the array read in silico at the BlnI and XapI sites of the published assay (Methods). Of the 797 ends, 728 received a name: 690 a published one, 13 a name never published (4A163Hi in two ends, and 4A165Hi, 4B163Hi, 4B165, 4B167, 10A162H, 10A164T, 10A166T, 10A168, 10A174H, 10A186H and 10B163T in one each), and the 25 alleles with arrays in cis a name with the class left open, the nomenclature having no class for them; 69 were not named, 63 for lack of an assembled distal end and 6 for lack of a window. The suffix follows the restriction sites rather than the composition of the array, since a single unit of the other kind is enough to change it: of the 106 ends named H, 12 carry a hybrid array by composition and 94 a single homogeneous array (45 at 4q35 and 49 at 10q26). The 20 ends named T are all 4-type arrays at 10q26 (10B161T 14, 10A176T 3, and 10A164T, 10A166T and 10B163T one each), the other three 4-type arrays at 10q26 having no assembled distal end. For a published name the window can also be compared with the published sequences of that name: it matched one of them for 639 ends, differed for 36 and could not be compared for 15, 14 of them because the name has no published sequence. The differences are concentrated in AFR haplotypes (27 of 182 against 8 of 500; OR = 10.7, $P = 2.1 \times 10^{-10}$) and in two names, 4A161 (22) and 4A159 (11, among them the eight P10 windows on a single array with an assembled distal end, which differ from the published 4A159 at three SSLP elements and three D4F104S1 positions); names never published were not more frequent in AFR haplotypes (6 of 203 against 7 of 517; $P = 0.21$). A complete name is thus almost always available and usually published, but in AFR haplotypes a published name often stands for a window that the published haplotype map does not contain.

**The S/L variants of 4A161 and the distal variant C.** Two distal markers used with the nomenclature were also read in silico. The S and L variants of the permissive 4A161 haplotype are told apart by PCR from the last D4Z4 unit across the pLAM [8]. With the published primers, on the 846 placed ends of the full census with an assembled distal end, the S product (287 bp, against 286 bp published) was obtained on 209 of the 212 ends with a PAS by our rule, and on no qB end (0 of 211) and no 10qA end without a PAS (0 of 401). The L product (330 bp) was obtained on six ends, all named 4A161, all without a PAS by our rule and all carrying ATTAAA beyond the positions our rule tests, in GBR, FIN, PUR, MSL, TSI and GIH individuals; these six ends are the published 4A161L variant and are among the 22 4q35 ends of the full census with a qA end but without the canonical pLAM PAS (Supplementary Note 3); four further 4A161 ends without a PAS, in CLM, GWD (2) and LWK individuals, gave a 642-bp product, which carries 355 bp of D4Z4 unit sequence more than the S product. Of the three ends with a PAS and no S product, two 4A166H alleles carry a 1-bp indel inside the reverse primer site and one a 1-bp deletion inside the forward primer site. These products are reported as a separate layer (Additional file 3: Data S9) and do not change the PAS calls of the census. The distal variant C, defined by the absence of qA and qB hybridization and observed on 4C166H chromosomes [11], cannot be recognized by sequence: a qA-probe sequence is present on every distal array, so that an end that hybridization would type C is read as A here, and 4C166H cannot be told from 4A166H.

#### Supplementary Note 5. Short alleles at 4q35 and 10q26

This note gives the details of the comparison of allele size between permissive and non-permissive configurations that the main text summarizes: the one-array comparison, its stratification by superpopulation, the thresholds of 8 and 6 units, the qB alleles, the counting of hybrid arrays and alleles with arrays in cis, and the six short permissive alleles. All analyses use the restricted census (Supplementary Note 3); a short allele has 10 or fewer full units (Table 6). These are sequence-level observations on pangenome donors; they carry no clinical meaning for any individual and imply no disease status.

**Short alleles in the one-array model.** The comparison was made first within the one-array model, where the size and the distal end of an allele are each given by a single measurement. The counts and Fisher’s exact tests are given in the main text; in addition, none of the 7 qA alleles without a PAS was short, and permissive and qB alleles did not differ significantly (OR = 0.60, $P = 0.45$). The same observation holds for the number of repeats: permissive alleles at 4q35 carry a median of 26 units against 20 at 10q26 (Mann–Whitney, $P = 2.3 \times 10^{-10}$), and the difference is in the body of the distribution and not only at the short tail (Fig. S5a).

**Superpopulations and thresholds of 8 and 6 units.** Beyond the stratified test given in the main text, the difference in the number of repeats is significant when stratified by superpopulation (van Elteren test, $P = 2.5 \times 10^{-7}$). Even when the threshold for a short allele is changed, the depletion holds and strengthens: at 8 and at 6 units, OR = 0.11, $P = 3.6 \times 10^{-6}$ and OR = 0, $P = 6.5 \times 10^{-4}$ (stratified Mantel–Haenszel OR = 0.15 and 0, $P = 7.5 \times 10^{-4}$ and 0.015, homogeneous at both), and at 6 units no permissive allele is left at all, against 19 of 281 at 10q26 (Fig. S6; Additional file 3: Data S14). The magnitude of the difference, however, is not the same everywhere: the median permissive allele is as large as the median 10q26 allele in AFR haplotypes (27.5 against 26.5 units, $P = 0.41$) and twice as large in AMR haplotypes (32 against 16, $P = 7.4 \times 10^{-7}$; $P = 9.6 \times 10^{-6}$ after Bonferroni correction for the 13 comparisons tested in this census), with EAS, EUR and SAS in between (20 against 15, 27 against 22 and 34 against 21), where the difference is not significant after correction (Fig. S5b; Additional file 3: Data S25).

**qB alleles.** qB alleles are also depleted of short alleles relative to 10q26 at every threshold (stratified Mantel–Haenszel OR = 0.16, 0.06 and 0.16 at 10, 8 and 6 units; $P = 1.4 \times 10^{-6}$, $2.1 \times 10^{-7}$ and 0.015), with no evidence that the depletion differs between the four superpopulations in which it can be tested (Breslow–Day $P = 0.12$, 0.37 and 0.69); AFR haplotypes carry only 8 qB alleles in this census and were not tested. Although the direction of these differences is the same everywhere, the typical number of repeats differs between superpopulations (Additional file 3: Data S25).

**Hybrid arrays and alleles with arrays in cis.** Including hybrid arrays and alleles with arrays duplicated in cis did not shift the comparison, with one caveat of principle. A hybrid array has one size and one distal end and enters the comparison unchanged; an allele with arrays in cis does not, since its units are divided between two or more arrays and it is not established which of them a genotyping measurement would report. Grouping every allele by locus and distal end only, and counting an allele with arrays in cis by its total size, 6 of 177 permissive alleles were short against 63 of 353 10q26 qA alleles (OR = 0.16, $P = 5.1 \times 10^{-7}$), and no allele with arrays in cis and no single hybrid array was short. Counting such an allele instead by the size of its distal array, the one that carries the pLAM and the PAS, 8 of 177 permissive alleles are short (4.5%) against 68 of 353 at 10q26 (19.3%; OR = 0.20, $P = 1.4 \times 10^{-6}$): 11 alleles have a distal array of 3 to 9 units, among them two permissive 4q35 alleles whose proximal array has 14 and 24 units. Both readings are therefore consistent with the same depletion, and which of them is clinically relevant is an open question that only an array-resolved measurement can answer. Short alleles are thus less frequent at 4q35 than at 10q26 and least frequent in the permissive configuration, although the difference between permissive and qB alleles did not reach significance.

**The six short permissive alleles.** Six alleles were both short and permissive, the configuration associated with FSHD1 (HG02071_pat, HG02080_mat, HG03139_hap2, HG03470_hap1, HG03521_hap1 and HG04184_pat; Fig. 3c). All have 8 to 10 units, and none of the 138 permissive alleles assembled on one contig had fewer than 8. All six are complete chromosome ends. Their windows read the group 4A166/4A166H/4C166H/10A166/10A166H (3) or 4A161/4A161L/4B161 (2), and one, of HG03470_hap1, reads no published sequence; they are named 4A166H (3), 4A161 (2) and 4A163 (1, HG03470_hap1), and the window matches a published sequence of the name for four of them, differs for one (HG03139_hap2) and cannot be compared for the 4A163 allele, a name without a published sequence; the distal unit of each falls in the stringent coding class. Whether an allele is short and permissive could be decided for 393 of the 401 4q35 slots of the restricted census. It remains open for 8: two permissive alleles of at least 8 units assembled only from the telomeric side (HG03041_mat and NA18620_hap2), five proximal pieces of 2 to 9 units whose distal end is not assembled, and one empty slot. The six alleles represent 1.5% of the 393 4q35 alleles for which this could be decided (95% CI 0.7–3.3%), 1.5% of the 401 haplotypes (0.7–3.2%) and 3.0% of the 201 individuals (1.4–6.4%); including the two permissive alleles whose size is a lower bound raises these values to 2.0% of haplotypes (1.0–3.9%) and 4.0% of individuals (2.0–7.7%). These frequencies are far above the prevalence of the disease [19, 20] and of the same order as those reported in healthy individuals [8, 21] (main text).

#### Supplementary Note 6. The coding-potential screen

This note gives the details of the coding-potential screen summarized in the main text (Table 4): the strong-tier screen, what the broader hexamer tiers add and the placement of candidates on T2T-CHM13 (tiers and procedure in Supplementary Methods, SM7). The broader tiers are not used in the main text because an alternative-tier hexamer (AGTAAA, CATAAA or TATAAA) is never described as a polyadenylation signal, and admitting it roughly doubles the candidate set without changing any conclusion. All counts include T2T-CHM13 unless stated, and HPRC-only values are given where the two differ.

**The 3′ signal is the limiting feature.** Of the 242,963 cataloged elements, 42,450 carry two query-disjoint homeodomains, and 2,033 of these also carry a strong-tier or alternative-tier hexamer within 1 kb of the stop codon (HPRC-only: 242,440, 42,351 and 2,029) (Additional file 3: Data S17). Accordingly, 36,189 of the 42,450 elements with two query-disjoint homeodomains (85.3%) carry no hexamer of any tier within 1 kb of the stop. This statement concerns all tiers, because it cannot be made on the strong tier alone.

**The two strata.** Stratum (a), two query-disjoint homeodomains and a strong-tier or alternative-tier hexamer, comprises 2,033 candidates at 14 positions, 1,789 of them at 12 positions outside the 4q and 10q terminal arrays. Stratum (b), stratum (a) with an open reading frame of at least 403 aa and full coverage of reference residues 327–424 and 405–424, comprises 237 candidates, all at the terminal arrays (231 at chr4 and 6 at chr10); no other position of the pangenome carries stratum (b). On the strong tier alone, the same funnel gives 978 candidates with two homeodomains and a hexamer, 235 with an open reading frame of at least 403 aa and 234 with full C-terminal coverage (233 without the reference); admitting the alternative tier raises the last two steps to 240 and 237. No function is inferred for either stratum (Additional file 3: Data S18).

**The strong-tier screen at the terminal arrays.** Every one of the 234 full-length units (233 excluding the T2T-CHM13 reference) lies in terminal-array material (main text). The 559 full-length two-homeodomain elements on contigs without terminal-array material (main text) comprise L06 289, L07 268, L04 1 and I21 1, on 555 contigs of 388 haplotypes (Additional file 3: Data S17). The inverted copy proximal to the 4q35 array, which encodes DUX4c [7], is present with two homeodomains in 442 assemblies, with weak-tier hexamers only (main text; Additional file 3: Data S18). The restricted census (Supplementary Note 3) carries 201 of the 233: the 178 distal units of permissive alleles reported in the main text (173 at 4q35 and 5 at 10q26, on the 4-type and hybrid material described in Supplementary Note 3; Additional file 3: Data S12). Of the remaining 23, one is the distal unit of a qB allele: HG00544_pat, a 4q35 chromosome end recovered end to end, whose terminal unit encodes 424 aa and carries AATAAA 989 bp past the stop codon, outside the pLAM, non-permissive by the rule used in the genotyping of D4Z4 repeats at 4q and 10q yet full-length with a strong hexamer. Four are internal units of 4q35 alleles: in NA18959_hap1 and NA21144_hap2, whose distal end is not assembled, the full-length unit carrying the hexamer lies inside the array rather than at its end, and in two alleles with arrays in cis it is the last unit of the proximal array (below). The other 18 lie on terminal-array material of haplotypes whose solve remained ambiguous; of these 15 are 4-type and 3 have no assigned sub-lineage.

Of the 184 PAS-bearing ends whose distal unit is assembled, 179 at 4q35 and 5 at 10q26, 178 carry a full-length distal unit and 6 do not, all of them at 4q35: four have a distal unit from which no open reading frame with two homeodomains was selected (HG00126_hap1, HG02514_mat, HG03139_hap1 and NA20806_hap2) and two have one that falls short of 403 aa (NA18982_hap2, 375 aa; HG04204_mat, 390 aa). Two alleles with arrays in cis carry a PAS-bearing full-length unit at the end of both of their arrays, both at 4q35 (HG02257_mat and HG03942_pat), both joined across an assembly gap after a telomeric tract (Supplementary Note 3), and two haplotypes carry one at both of their chromosome ends, HG02572_pat and NA19185_hap1, in each case at 4q35 and at 10q26, the 10q26 copy lying on a 4-type array with a strong-tier pLAM hexamer (Supplementary Note 3), in NA19185_hap1 the array beyond an assembly gap (Fig. S7; Additional file 2: Table S4). Over all 463 HPRC haplotypes, nine carry two or more such units (19 units; Fig. S7): besides these four, NA19338_hap2, outside the restricted census, carries both on one 4q35 allele with arrays in cis; HG00235_hap2, HG02976_hap2 and NA19443_hap2 carry them on terminal-array material that the reconstruction did not place, HG02976_hap2 also as the distal unit of a hybrid 10q26 allele; and NA21309_pat carries one as the distal unit of a 4q35 allele and the other on extra material.

**Candidates outside the terminal arrays: the chr14 positions.** Of the 744 elements that carry two query-disjoint homeodomains and a strong-tier hexamer without encoding a full-length protein, the 740 at three chr14 positions of the T2T-CHM13 template are described in the main text (Table 4); the other 4 lie at the terminal arrays, and the third chr14 position holds a single element (Additional file 3: Data S18). In the individuals of the restricted allele census the same three positions hold 638 elements: 481 in 334 of 401 assemblies (83.3%), 154 in 150 (37.4%) and 1, with the same modal reading frames and hexamers; the remaining 2 are distal units of 4q35 alleles (390 and 375 aa). Their reading frames stop short of the C-terminal region and are compatible with DUX-type DNA-binding proteins of a different size within the wider DUX family [22, 23], not with defective copies of DUX4 (main text; placement margins below).

**Chromosome 4 placements, the third chr14 position and what the template coordinates mean.** The 4 elements outside chr14, each in a different assembly, place at two positions within the chr4 terminal array of the T2T-CHM13 template (chr4:193,436,060–193,437,334 and chr4:193,449,245–193,450,519), with a modal reading frame of 373 aa and AATAAA 994 bp past the stop as the most frequent hexamer (Additional file 3: Data S18). Because they do not meet the full-length criterion, they are distinct from the four full-length internal units of 4q35 alleles listed in Table 4 of the main text. The third chr14 position, chr14:5,305,766–5,307,034, holds a single element with a 311-aa reading frame and ATTAAA 933 bp past the stop, so the three chr14 positions account for all 740 elements (558 + 181 + 1). At the most frequent position, 157 assemblies contribute more than one element. The coordinates are placements on the T2T-CHM13 template used to group corresponding elements from different assemblies: 558 elements in 388 assemblies does not mean that 558 copies occupy the single T2T-CHM13 interval, and the reading-frame lengths and hexamers given are the most frequent values in each group, not those of every element. In T2T-CHM13, the interleaved-array position and the dispersed copy lie 2.6 and 1.5 Mb centromeric of the chr14 45S rDNA cluster (chr14:2,107,167–2,777,496; Additional file 3: Data S18 and S20).

Both positions therefore lie on the centromeric side of the chr14 45S cluster, away from the distal junction on its telomeric side. The chr14 short arm exchanges sequence with heterologous acrocentric short arms [24], so these template positions need not lie on chr14 in every individual; per-individual copy number and chromosome of residence were not measured (main text).

**10-type units lack only the 3′ signal.** The clearest result of the screen is a negative one: the last unit of a 10-type array cannot provide the 3′ end, wherever that array lies. The 351 ends of the restricted census whose distal array is 10-type, of which 341 encode a full-length protein with full C-terminal coverage and none carries a strong-tier hexamer (main text), comprise 344 placed at 10q26, 5 on an acrocentric short arm and 2 at 4q35. The same holds unit by unit across the catalog (10,499 L01.s01 elements with two query-disjoint homeodomains against 12,364 of the other seven L01 sub-lineages; main text): the single L01.s01 element with a strong-tier hexamer, the distal unit of the permissive hybrid array of NA19700_hap2 at 4q35, carries ATTAAA at 766 bp and places best at the T2T-CHM13 10q26 array. Conversely, the terminal unit of every PAS-bearing end at 10q26 belongs to a 4-type sub-lineage (L01.s03, L01.s04, L01.s05 or L01.s08; 5 of 5 in the restricted census and 6 of 6 in the full census, one of them in a hybrid array), and each places best at the T2T-CHM13 4q35 array (Additional file 3: Data S12). Searching the broader hexamer tiers does not change the result (below). Read from the 4q side the asymmetry is the same: of the 171 distal units of qB alleles at 4q35, 168 encode a full-length protein and none carries a strong-

tier hexamer in the pLAM; two carry AATAAA 989 and 995 bp past the stop, outside the pLAM, and one of them, HG00544_pat, is the full-length case named above.
Relevance of the PAS-bearing 10q26 ends. The six PAS-bearing 10q26 ends of the full census (five in the restricted census), each terminating in a unit of a 4-type sub-lineage, have the configuration through which a contracted chromosome 10 array has been associated with FSHD in families [25]. This is a sequence observation; the carriers were not assessed for FSHD (main text; Additional file 3: Data S12).

**Agreement with the permissivity rule.** The agreement of the screen with the literature-defined permissivity rule (Methods; main text) holds across the 739 distal units read: the one PAS-bearing end whose strong-tier hexamer lies 4 bp proximal to the pLAM interval has it 746 bp past the stop, and no end without a rule-defined PAS carries a strong-tier hexamer inside that interval. In the absence of experimental data, these are sequence-level observations, and no statement about FSHD status or risk follows from them.

**What the alternative tier adds on chromosome 10.** Nine candidates place on the T2T chr10 terminal array (Additional file 2: Table S11). The three carrying a strong-tier hexamer are not 10-type: on the reconstruction they are distal units of 4-type or hybrid arrays placed at 10q26. The chr10-sourced candidates carry only alternative-tier hexamers, CATAAA at 730 bp and at 965 bp from the stop codon. Three distal units of 10-type arrays carry CATAAA 730 bp past the stop, two of them placed at 10q26 and one at 4q35. In the two 10q26 qA alleles (HG03521_hap2 and HG03540_pat), CATAAA lies 730 bp from the stop codon, 20 bp proximal to the pLAM interval tested by the permissivity rule; this is reported as a count, 2 of the 418 non-PAS 10q26 distal units, never as a rate and never as a polyadenylation signal. The panel also holds one chr10 element with a strong-tier hexamer, NA19338_hap1 (ATTAAA at 933 bp), but it is an internal unit with a 311-aa open reading frame and no C-terminal coverage, so it fails the coding rule before the hexamer is considered. The broader tier therefore does not produce a coding-compatible chr10 allele: it produces hexamers of a weaker class, at positions outside the interval tested by the genotyping rule. Read with the result that the 459 ends placed at 10q26 carry 424 assembled distal units, 418 of them on alleles without a PAS, of which 404 have a full-length open reading frame with full C-terminal coverage and none carries a strong-tier hexamer anywhere within 1 kb of the stop codon, this reinforces rather than qualifies the conclusion that the chr10 units carry the protein-coding configuration and lack only the 3′ signal.

**Placement on T2T-CHM13 and its margins.** Margins are defined in Supplementary Methods, SM7, and given per position in Fig. S8 and Additional file 2: Table S10. Margins are not uniform. The median margin is 8.116 and 10.638 percentage points of identity at chr14:5360570–5361884 and chr14:4237132–4238434, the two recurrent positions reported in the main text, whereas chr22:9582421–9584362, which holds 291 alternative-tier candidates, is separated by a median of only 1.27 percentage points and requires an explicit placement-confidence caveat. Outside 4q and 10q, candidates fall into the margin bands high (more than 5 points) for 1,491, moderate (1–5 points) for 292 and low (less than 1 point) for 6.

#### Supplementary Note 7. Cross-species inter-ORF spacing, spacer annotation and orientation of DUX4-like open reading frames

This note gives the details of the cross-species comparison of D4Z4-like arrays that the main text summarizes: the spacing rule and its two components, the three-layer annotation of the inter-ORF spacers, the composition of the spacers by species and architecture, and the orientation of DUX4-like open reading frames within arrays.

**The cross-species spacing rule.** The cross-species comparison of D4Z4-like arrays between T2T-CHM13 [26] and 24 assemblies of 13 non-human primate species and of the colugo, including the haplotype-resolved genomes of 6 ape species [27], uses the spacing rule of Methods (Fig. 5), which reproduces the classification of all 30 human arrays of the cross-species set. Two spacing components (Methods) were present in all 8 ape taxa and in none of the other species (main text; Fig. 5a; Additional file 2: Table S5): macaques, colugo and marmoset each showed a single regime (5.2 kb, 2.98 kb and 4.00 kb), and in *Microcebus* 87% of gaps were short but only 3 were long. The short component is not an artifact of the human loci on which the D4Z4 unit was historically defined: its mode in non-human apes alone (n = 960) lies close to the median gap of the two juxtaposed arrays of T2T-CHM13 (main text). What apes share is therefore the presence of two spacing regimes, not a common long-gap length.

**Annotation of the inter-ORF spacers in three layers.** The spacers were annotated in three layers, curated, uncurated and manual, the last covering recurrent uncurated families and residual sequence (Supplementary Methods, SM9). Thirteen uncurated families were characterized in this way (Additional file 2: Table S12): four classed Unknown were relabeled as NUMTs and four classed Satellite as D4Z4-unit sequence (LSAU/BSAT or BSR/Beta), three L1 families and one Alu family were confirmed, and one family classified Alu, of which the spacers carry only (AC)n and (CCTT)n, was relabeled as a simple repeat.

Over 3,623 spacers in 24 assemblies (6–393 per assembly; Fig. S17; characterized fraction as defined in Supplementary Methods, SM9), the curated layer alone annotates 0.143–0.170 of the spacer bases in the macaques and 0.215 in colugo, 0.753–0.773 in marmoset and 0.513–0.691 in mouse lemur, against 0.815–0.840 in the orangutans and 0.854–0.996 in human, the African apes and siamang. The uncurated layer brings the fraction to 0.968–0.992 in the macaques, 0.989–0.998 in marmoset and 0.991–1.000 in human, the African apes and siamang, where the manual layer adds nothing further. It adds only 0.015–0.091 in mouse lemur, 0.041 in colugo and 0.078–0.135 in the orangutans (to 0.528–0.782, 0.256 and 0.918–0.950), where the manual layer supplies 0.214–0.464, 0.730 and 0.049–0.081 of the spacer bases. These bases are the lineage-specific unit sequence of mouse lemur and colugo (0.315 and 0.730 of their spacer bases; species-by-architecture rows) and the orangutan chromosome-end domain (0.074 in Sumatran and 0.057 in Bornean orangutan). Relabeling the thirteen uncurated families changes the classification of bases already annotated, not the fraction. With the three layers, the characterized fraction is 0.968–1.000 of all spacer bases in every assembly, and the median spacer is characterized for 0.996–1.000 of its length in human, the African apes and siamang, 1.000 in the macaques, 0.998 in marmoset, 0.999 in the orangutans, 0.993–0.995 in mouse lemur and 0.985 in colugo.

**Spacer composition by species and architecture.** Composition is given as LSAU/BSAT and BSR/Beta subunits in element units of the curated layer and as base-pair shares of all three layers (Fig. 5b; Additional file 2: Table S6; Additional file 3: Data S26). In the juxtaposed spacer of the 8 ape taxa (about 2.0 kb, 5 LSAU/BSAT units and no BSR/Beta element; main text), LSAU/BSAT makes up 0.944–0.985 of its bases in seven taxa and

0.847 in Sumatran orangutan, and simple repeats most of the rest. Median juxtaposed gaps run from 1,994 bp in siamang to 2,051 bp in chimpanzee, and in human the median gap is 2,034 bp with a median repeat unit of 490 bp. Outside apes, the juxtaposed-spacing spacer of mouse lemur (an LSAU/BSAT unit in 1 of 15 spacers; main text) is made of LTR-derived sequence (0.46) and of other lineage-specific sequence (0.46).

The long regime, by contrast, is built in different ways. In both orangutans the interleaved spacer carries 9 LSAU/BSAT units of 487 bp and no BSR/Beta element, LSAU/BSAT making up 0.65–0.68 of its bases and Alu, hAT DNA transposons and the orangutan-specific sequence most of the rest, and in siamang 9 units of 366 bp (0.90 of its bases), consistent with copy-number expansion of the same subunit. In human, chimpanzee, bonobo and both gorillas the interleaved spacer keeps 5–6 LSAU/BSAT units but is mostly BSR/Beta (0.66–0.77 of its bases). Indeed, a BSR/Beta element is present in 184 of 186 human, 143 of 148 *Pan* and 20 of 24 gorilla interleaved spacers; in human the median LSAU/BSAT unit size falls from 490 to 203 bp, consistent with insertion followed by fragmentation. Outside apes, marmoset spacers carry 7 LSAU/BSAT units of 199 bp and one BSR/Beta element each (13 of 13 spacers), with L1 (0.14) and Alu; in the three macaques, 3 LSAU/BSAT units of 180–198 bp flank an insertion of mitochondrial DNA that makes up 0.82–0.83 of the spacer bases; in mouse lemur the five interleaved spacers are mostly LTR-derived (0.75); and in colugo the lineage-specific sequence makes up 0.75 of the spacer, with LTR-derived sequence (0.15) and simple repeats (0.08). Along with other repetitive material, every interleaved spacer of human, the other apes, the macaques and marmoset carries at least one LSAU/BSAT unit (1,781 spacers), as do 3 of the 5 interleaved spacers of mouse lemur and 6 of the 101 of colugo (Fig. 5b).

**Direction of change in the interleaved spacer**. The species compared share an LSAU/BSAT core in the interleaved spacer but differ in the rest of it. Without established orthology between the interleaved arrays of different species, the predominance of BSR/Beta in human and the African apes could reflect a gain of BSR/Beta [28] or a loss of LSAU/BSAT sequence; the data did not distinguish the two (Fig. 5b; Additional file 2: Table S6).

**Orientation of DUX4-like open reading frames within arrays.** In the human catalog, whose arrays carry no strand criterion (Methods), every copy of a juxtaposed array lies on one strand (main text), whereas interleaved arrays are mixed: 13,604 of the 16,806 interleaved HPRC arrays and 27 of the 36 of T2T-CHM13 carry copies on both strands, and 55,678 of their 182,838 copies (30.5%) lie on the minority strand of their array (median minority fraction 0.364 per mixed array; Additional file 3: Data S3, sheet copy_orientation). The mixing is a property of these arrays and not of the clustering rule, which joins copies at most 10 kb apart regardless of strand: strand switches fall at shorter intra-array gaps than same-strand junctions (median 2,666 against 4,569 bp, over 28,337 and 138,047 junctions) and at lower within-array gap ranks than expected by chance (mean normalized rank 0.398 against a permutation null of 0.500; $P \leq 1 \times 10^{-4}$, 10,000 permutations); the minority-strand copies form short blocks (66.0% in runs of two to four copies, 4.7% isolated) rather than array-sized segments; and only 1,122 of the 13,631 mixed arrays (8.2%) divide entirely into same-strand runs of five or more copies. A contribution of the rule is detectable only at gaps above 9 kb (8.3% of switch junctions against 5.7% of same-strand junctions). Mixing is slightly more frequent in partial copies (minority share 0.348 below 2,500 bp against 0.285 at or above) but present at every length (Additional file 3: Data S3). The copy-level count above and the reading-frame count below differ in unit and in array definition: the cross-species arrays are grouped by strand.

Every juxtaposed array of the panel is orientation-homogeneous across its span (43 of 43 arrays; 0 of 1,217 possible sites), as are 89 of the 90 interleaved arrays outside human (Fig. S9). Over all classified arrays, 12 of 161 arrays carry at least one inversion, with 30 events over 3,123 possible sites (0.96%), all of them in interleaved arrays (30 of 1,906 sites, 1.57%). Only 2 of the 14 species with classified arrays show any inversion inside an array span: human (11 of the 28 interleaved arrays of T2T-CHM13) and rhesus macaque (1 of 2). Every count is even (nine arrays with 2 events and three with 4), so that orientation returns to the majority orientation of the array: these are 15 small inverted blocks embedded in uniform arrays, not boundaries between oppositely oriented domains.

Two qualifications apply. First, the human arrays are not independent: three of the eleven (on chr13, chr14 and chr15) have identical strand and membership strings, and a chr14/chr22 pair likewise, so that the eleven represent about eight distinct configurations. Second, the array definition joins loci up to about 20 kb apart with strand as a grouping key, so an inverted unit inside a span is a unit that the definition does not count as a member, and reversals at juxtaposed spacing appear at array boundaries rather than inside arrays (29 of 1,378 junctions of at most 2,500 bp, concentrated in *Pan* and absent from both orangutans, the siamang and both gorillas). Within these strand-keyed arrays, orientation is therefore not an axis that separates the two architectures outside human, and it justifies drawing juxtaposed arrays as tandem, head-to-tail repeats; whether the interleaved arrays of other species are mixed at copy level, as they are in human, was not assessed. The architecture classification is unaffected, since none of the 4,277 inter-ORF gaps entering it spans an orientation boundary.

#### Supplementary Note 8. Projection of the human 4q and 10q flanks onto ape assemblies, and co-occurrence of D4Z4-like arrays with rDNA

This note gives the details of two analyses that the main text summarizes: the projection of the flanks of the human 4q35 and 10q26 arrays onto one assembly of each ape species, scored in reach layers, and the co-occurrence of candidate 45S rDNA clusters and classified D4Z4-like arrays on the same contig. Both are positional and descriptive. The flank projection and the rDNA annotation are described in Methods, and the joint score of a projected flank pair in Supplementary Methods, SM9.

**Flank projection and reach layers.** Placements of the projected flanks were scored against the classified arrays on their contig in four reach layers, at a vicinity distance of 30 kb (Methods; Supplementary Methods, SM9). Of the 2,163 placements, 16 bracket a juxtaposed array (layer 1) and none brackets an interleaved one: 4 in chimpanzee, 6 in bonobo, 2 in western gorilla and 4 in siamang. Together they bracket 8 of the 21 juxtaposed arrays. Fifty-nine have one end in the vicinity of an array (layer 3): 55 at a juxtaposed array and 4 at an interleaved one, all four in western gorilla. The other 2,088 reach no array (Fig. 5c; Additional file 3: Data S19). In both orangutans no placement brackets an array at 30 kb; at 100 kb one placement of each flank does, at rank 6 in Sumatran and rank 5 in Bornean orangutan. Layer 1 holds 24 placements at 100 kb and 30 at 1 Mb, again all at juxtaposed arrays, and no interleaved array is bracketed at any of the three distances. Interleaved arrays are nonetheless the majority in those same assemblies (main text; Additional file 2: Table S13).

**Top placements, and the putative chr3-homolog array.** At the top placement, both the 4q and the 10q flank pair bracket a juxtaposed array (layer 1) in bonobo, chimpanzee and western gorilla, with the array wholly between the flanks; in both orangutans the top placement reaches no array (layer 4) and only sparse D4Z4-like calls lie between its flanks; in siamang the top placement is confident but the region between its projected flanks contains no D4Z4-like call, and the nearest calls, five partial copies over 1.13 Mb, lie in its vicinity, which we read as a flanking context older than the array now at that locus (Fig. S18). One observation points the same way: a juxtaposed array lies on the hsa3 homolog in all five great-ape taxa assessed but not in human (main text; Fig. 5d). A juxtaposed array lies on the hsa4 homolog only in African apes and on the hsa10 homolog only in bonobo; the two full-length D4Z4-like loci of T2T chr3 lie 19.65 Mb apart, and the recorded target feature of the reciprocal projection of the bonobo hsa3 array (main text) encloses the first of them. These lines of evidence (main text) are not used to order lineages, since concerted evolution, gene conversion and copy-number turnover can uncouple the history of repeat units from that of their loci.

**rDNA co-occurrence: filters and assembly quality.** Co-occurrence was scored only in species passing the filters of Methods; 5 of the 15 species met them. Because the comparison rests on one assembly per species, and assembly quality, like the annotation of the D4Z4-like arrays, differs between assemblies, every comparison here is descriptive; the quality of each assembly was recorded first: the number of contigs carrying classified arrays, the classified loci per contig and the lengths of the contigs carrying candidate 45S clusters (Fig. S19).

**rDNA co-occurrence by species.** The contig-length condition is decisive here: over the seven species with a usable annotation and at least five classified arrays, rDNA and classified D4Z4 arrays shared a contig for 0 of 45 candidate 45S clusters on contigs below 10 Mb and for 72 of 129 on longer contigs (Additional file 3: Data S20). In the 5 scored species, the per-species counts (main text; Fig. 5e; Additional file 3: Data S20) pool to 72 of 125, so the arrangement recurs across species. The low bonobo value comes from the D4Z4-like side: three of its four acrocentric homologs carry no proto-array at all, whereas chimpanzee carries an interleaved array on all four. In the scored species, the median distance from a cluster to the nearest classified array is 385 kb in human, 1.92 and 1.99 Mb in the two orangutans and 6.15 and 9.84 Mb in chimpanzee and bonobo (468 kb in siamang, which is not scored). In T2T-CHM13 the relationship coincides exactly with chromosome class (main text; Fig. S10). Across species, the association follows the chromosomes that carry nucleolar organizer regions (NORs) rather than acrocentric morphology as such (main text): in the two orangutans, in which rDNA has been located cytogenetically on more chromosome pairs than in the African apes [29, 30], about a third of cases lie on hsa2a, hsa2b, hsa9, hsa18 and hsaY (below).

**Chromosome class of the co-occurring clusters in orangutans.** In the two orangutans, the 45S clusters that share a contig with a classified array lie on homologs of human acrocentric chromosomes and of other chromosomes (Fig. 5e): in Sumatran orangutan, 17 on acrocentric homologs and 8 on others (hsa2a 3, hsa18 3, hsa2b 1, hsaY 1); in Bornean orangutan, 12 and 9 (hsa9 4, hsa18 2, hsa2a 2, hsaY 1). In human all 6 co-occurring clusters lie on acrocentric chromosomes.

### Supplementary Note 9. Exploratory analysis of chromatin contacts between D4Z4-like districts and rDNA

This note reports the results of the exploratory chromatin-contact analysis that the main text summarizes in one paragraph; its data and methods are given in Supplementary Methods SM10. At the resolution of these data the unit of inference is the D4Z4 district, the array with its flanks, and not the D4Z4 sequence itself.

#### 1. Rationale

The hypothesis that D4Z4 positions the 4q telomere near the nucleolus was tested by FISH with a 4q probe against rDNA and rejected [31]; it had been raised by the clustering of D4Z4-like repeats on the acrocentric short arms found by hybridization [32]. That test concerned the 4q copy only (main text). In T2T-CHM13 and HG002, most DUX4-like sequence outside the 4q35 and 10q26 arrays lies on the NOR-bearing acrocentric short arms (main text, Fig. 5f), and we asked whether these arrays, the 4q35 and 10q26 loci and the remaining DUX4-like loci contact rDNA more often than the rest of the genome. Chromatin-contact maps measure contact frequency in a population of cells. They do not measure function, and in this analysis proximity to the rDNA arrays is never excluded as the reason for an association.

Position alone did not predict whether contact patterns would be shared between species: the median distance from a 45S cluster to the nearest D4Z4-like array was 385 kb in human but several megabases in the other apes (main text), so whether any contact pattern was specific to human could not be inferred from the human data. Chimpanzee data were therefore analyzed alongside the human data (section 2.4; Additional file 3: Data S21).

#### 2. Results

##### *2.1 Mapping is the main limitation*

The regions of interest here are repetitive, and a standard unique-mapping filter removes most of their reads. In HG002 Pore-C, a MAPQ threshold of 30 retained far fewer fragments in these regions than genome-wide (Table 9.1).

| region | fragments retained |
| --- | --- |
| genome-wide | 88.5% |
| acrocentric short arms | 9.4% |
| rDNA distal-junction flanks | 3.3% |
| pericentromeric satellites | 20.0% |
| flanks of D4Z4-like arrays on NOR-bearing short arms | 23.4% |
| flanks of D4Z4-like loci away from the NOR | 44.6% |

**Table 9.1.** Fragments retained by the mapping-quality filter. Percentage of aligned fragments retained at a MAPQ threshold of 30 in HG002 Pore-C, genome-wide and for each region class (region classes: Supplementary Methods SM10).

The filter therefore depletes the targets of this analysis 2- to 25-fold relative to the genome. It also removes arrays on NOR-bearing arms about twice as strongly as the loci away from the NOR, so a unique-read analysis compares the two at unequal depth. The same pattern was observed in all four genomes. Relative to the genome-wide rate, the short arms retained 0.08–0.14, arrays on NOR-bearing arms 0.26–0.33 and loci away from the NOR 0.48–0.70. Bin filters remove the same regions from the other side. The k-mer filter removed 8.9% of the genome’s bins, but 92.0% of short-arm bins and 61.1% of the bins flanking arrays on NOR-bearing arms. On the diploid HG002 reference the depletion is inverted. The two haplotypes are nearly identical over most of the genome, so unique rules select heterozygous sequence rather than mappable sequence. Fractional counting keeps every read. The price is that a large part of the weight comes from reads with more than one equally good placement: 45.4% on the short arms and 27.1% at arrays on NOR-bearing arms, against 2.9% genome-wide. The arrays themselves are largely unmappable, so the values below describe their flanking sequence.

##### *2.2 Validation on known nucleolar biology*

In the primary dataset, the NOR-bearing short arms were enriched 9.23-fold in rDNA contact over the genome ($z = 87.2$, $P < 0.001$). The published NADs were enriched only modestly, as expected for broad maps derived from other cell types (Table 9.2).

| NAD set | fold over genome | $P$ |
| --- | --- | --- |
| pooled | 1.03 | $< 0.001$ |
| HeLa top NADs | 1.38 | $< 0.001$ |
| hNADs | 1.20 | $< 0.001$ |
| IMR90 NADs | 1.02 | 0.040 |

**Table 9.2.** rDNA contact of published nucleolus-associated domains (NADs). Fold over the genome and permutation P in the primary dataset (HG002 Pore-C), for the pooled NAD set and for each published set (Supplementary Methods SM10).

The held-out pericentromeric satellites were enriched 2.60-fold. The NOR-bearing short arms were enriched in every dataset (7.2- to 37.6-fold). In the four Hi-C datasets, however, the pooled NAD set fell below its permutation null (0.42–0.82). The Hi-C datasets therefore reproduce the NOR-arm signal but not the NAD signal, and are reported as supporting evidence only.

##### *2.3 Contacts by locus class*

In the primary dataset, the D4Z4-like arrays on the NOR-bearing short arms were enriched 9.87-fold in rDNA contact over the genome. Each of their 10 assessable flanking units lay above every unit away from the NOR (Additional file 3: Data S21). Their level did not differ from that of the rest of the short arm (ratio 1.09, two-sided Mann–Whitney $P = 0.11$), so contact of the arrays themselves cannot be distinguished from contact through the arm. Loci away from the NOR were enriched 2.86-fold as a set: - the two chr1 interleaved arrays, 4.53-fold on the interval from their first to their last flank bin, 87% of whose weight lies in bins inside the larger array (below); - the 18 isolated DUX4-like loci, most of them pericentromeric on chr20, chr9, chr3, chr10 and chr16, 2.26-fold. This value is comparable to that of the pericentromeric satellite blocks genome-wide (2.60-fold). In the primary dataset the bins inside arrays carry 56% of the weight of the set of arrays on NOR-bearing short arms and 24% of that of the loci away from the NOR, and none of that of the isolated loci and of the 4q35 and 10q26 loci (Supplementary Methods SM10).

The 4q35 and 10q26 loci were not enriched over the genome-wide rate (1.16-fold, P = 0.15); against the floor of their own chromosomes they were marginally above background, in Pore-C data only (1.29-fold, FDR = 0.025; Additional file 3: Data S21) and did not differ from subtelomeres at matched distance from the telomere (ratio 1.06, $P = 0.75$). With two loci, only an enrichment above 1.39-fold could have been detected.

**Districts against the floor of their own chromosome.** The primary dataset is shown in Fig. S11. All five mappings are given in Table 9.3.

| district set | HG002 Pore-C, haploid (primary) | HG002 Omni-C, haploid | HG002 Pore-C, diploid | HG002 Omni-C, diploid | CHM13 Arima Hi-C |
| --- | --- | --- | --- | --- | --- |
| NOR-bearing short arms (ceiling) | 7.41 (5) | 31.96 (5) | 5.83 (10) | 32.12 (10) | 11.76 (5) |
| arrays on NOR-bearing short arms, 50-kb flanks | 7.82 (14); $P < 0.001$; S 1.03 | 32.77 (14); $P < 0.001$; S 1.01 | 8.34 (61); $P < 0.001$; S 1.20 | 39.26 (61); $P < 0.001$; S 1.06 | 13.96 (20); $P < 0.001$; S 1.07 |
| arrays on NOR-bearing short arms, bins inside | 8.03 (12); $P < 0.001$; S 1.04 | 31.17 (12); $P < 0.001$; S 0.99 | 9.22 (34); $P < 0.001$; S 1.26 | 41.59 (34); $P < 0.001$; S 1.07 | 16.32 (14); $P < 0.001$; S 1.13 |
| chr1 arrays, 50-kb flanks | 4.08 (3); $P < 0.001$; S 0.70 | 11.49 (3); $P < 0.001$; S 0.70 | 3.34 (8); $P < 0.001$; S 0.68 | 7.01 (8); $P = 0.0052$; S 0.56 | 7.76 (5); $P = 0.0033$; S 0.83 |
| chr1 arrays, bins inside | 5.18 (2); $P < 0.001$; S 0.82 | 16.16 (2); $P = 0.0043$; S 0.80 | 3.55 (5); $P < 0.001$; S 0.72 | 10.39 (5); $P = 0.013$; S 0.67 | 7.37 (4); $P = 0.0036$; S 0.81 |
| 4q35 and 10q26, proximal flanks | 1.29 (2); $P = 0.021$; S 0.13 | 1.33 (2); $P = 0.276$; S 0.08 | 1.28 (4); $P = 0.0045$; S 0.14 | 2.00 (4); $P = 0.119$; S 0.20 | 0.06 (2); $P = 0.595$; S -1.17 |

**Table 9.3.** rDNA contact of D4Z4-like districts against the floor of their own chromosome. Each cell gives the fold over the floor, with the number of regions with retained bins in parentheses, the one-sided run-test P and the scale S, which places a district between its floor (S = 0) and the ceiling set by the NOR-bearing short arms (S = 1). Floor, ceiling, run test and S: Supplementary Methods SM10. The primary dataset is shown in Fig. S11; values in Additional file 3: Data S21, sheet negative_controls.

The districts of the arrays on the NOR-bearing short arms reached the level of the short arms in every human dataset (S 0.99–1.26), and the district of the chr1 arrays stood between floor and ceiling in every dataset (S 0.56–0.83, $P \leq 0.013$). The district of the 4q35 and 10q26 arrays was 1.28- to 2.00-fold over its floor in the four HG002 mappings, significant only in the two Pore-C mappings (smallest detectable fold 1.22 and 1.16), and below its floor in CHM13, where its bins carry almost no rDNA weight (0.04). Per locus, without a test, 4q35 was 1.12-fold and 10q26 1.43-fold over the floor in the primary dataset, and 1.05–1.15 and 1.33–1.52 on the two haplotypes of the diploid Pore-C mapping; the Omni-C values rest on rDNA weights of 0.06 to 4 (Additional file 3: Data S21, sheet per_locus_descriptive). The enrichment of the 4q35 and 10q26 district is therefore small and depends on the measurement, in line with the earlier FISH observation at 4q35 [31], and with two loci the two are not compared with each other. The floor itself lies above the genome average on the acrocentric chromosomes and close to it on chr1, chr4 and chr10, so fold over the floor and fold over the genome differ most for the NOR-bearing short arms (in the primary dataset 7.41 against 9.23). Corrected for multiple testing over the 29 run tests (Supplementary Methods SM10), every set on the NOR-bearing short arms and on chr1 stayed at FDR $\leq 0.016$ in every dataset; the 4q35/10q26 district had FDR = 0.025 in the primary dataset and 0.006 in the diploid Pore-C mapping (0.13–0.60 in the other three), and the chimpanzee hsa4- and hsa3-homolog arrays 0.032 and 0.022. Under the more conservative Holm procedure these four values were 0.108, 0.043, 0.115 and 0.108: the enrichment of the 4q35/10q26 district and of the chimpanzee juxtaposed arrays is marginal, not absent.

Table 9.4 gives the fold over the genome by locus class and dataset.

| class | HG002 Pore-C, haploid (primary) | HG002 Omni-C, haploid | HG002 Pore-C, diploid | HG002 Omni-C, diploid | CHM13 Arima Hi-C |
| --- | --- | --- | --- | --- | --- |
| arrays on NOR-bearing short arms | 9.87 (10) | 36.8 (10) | 9.77 (34) | 29.0 (34) | 24.8 (16) |
| loci away from the NOR, all | 2.86 (22) | 23.7 (22) | 1.96 (51) | 14.4 (51) | 22.6 (23) |
| · isolated DUX4-like loci | 2.26 (18) | 34.0 (18) | 1.79 (41) | 18.7 (41) | 35.5 (17) |
| · chr1 interleaved arrays | 4.53 (2) | 12.6 (2) | 2.82 (6) | 4.58 (6) | 4.73 (4) |
| · 4q35 and 10q26 | 1.16 (2) | 0.76 (2) | 1.03 (4) | 1.10 (4) | 0.03 (2) |
| NOR arrays vs loci away from the NOR: ratio of medians; two-sided Mann–Whitney $P$ | 4.20; $8.5 \times 10^{-6}$ | 7.52; $1.4 \times 10^{-3}$ | 4.68; $7.7 \times 10^{-15}$ | 9.58; $7.0 \times 10^{-9}$ | 4.01; $1.6 \times 10^{-3}$ |

**Table 9.4.** rDNA contact by locus class. Fold over the genome, with the number of regions with retained bins in parentheses, for each class and dataset; rows marked · are subsets of the loci away from the NOR. Last row: ratio of the median fold of the arrays on NOR-bearing short arms to that of the loci away from the NOR, with the two-sided Mann–Whitney P.

Across the human datasets, arrays on the NOR-bearing short arms were enriched in every case, and per locus they lay above the loci away from the NOR in every case. The 4q35 and 10q26 loci were not enriched in any dataset ($P$ = 0.15–0.65; smallest detectable fold 1.39–3.23) and did not differ from matched subtelomeres ($P$ = 0.23–0.91). As a set, however, the pericentromeric isolated loci reached or exceeded the level of the NOR-bearing arrays in the Hi-C datasets (18.7–35.5-fold). This parallels the stronger concentration of the Hi-C rDNA signal on pericentromeric satellites (5.1–10.5-fold, against 2.5–2.6-fold in Pore-C), and we do not interpret it further. On the diploid reference, the NOR-bearing arrays lay somewhat above the rest of their short arm (ratio 1.29 in Pore-C and 1.72 in Omni-C). On the haploid references they did not (1.08–1.31, not significant).

The values were consistent across counting settings and filters. In the primary dataset, every neighboring combination, unique counting included, gave 9.6- to 10.4-fold for the arrays on NOR-bearing arms and 2.3- to 3.0-fold for the loci away from the NOR.

**The chr1 arrays against their own context (descriptive).** The two chr1 arrays lie inside a pericentromeric satellite block of chr1 (HG002 maternal, 127.83–128.60 Mb: HSat2, HSat3 and the arrays, annotated as βSat). Measured on their 50-kb flanks only, they were enriched 3.65-fold over the genome in the primary dataset, and the bins inside the arrays 4.57-fold. Against the satellite block that holds them, the flanks were not enriched in three of the five datasets and were enriched 1.24- and 2.03-fold in the diploid HG002 Pore-C and the CHM13 data. The bins inside the arrays exceeded the rest of the chr1 satellite in all five datasets. All comparisons are given in Table 9.5.

| region set / null | HG002 Pore-C, haploid (primary) | HG002 Omni-C, haploid | HG002 Pore-C, diploid | HG002 Omni-C, diploid | CHM13 Arima Hi-C |
|---|---|---|---|---|---|
| flanks / genome | 3.65 (0.0028) | 7.43 (0.0086) | 2.80 (< 0.001) | 3.62 (0.035) | 4.60 (0.013) |
| flanks / own satellite block | 1.05 (0.27) | 0.90 (0.86) | 1.24 (< 0.001) | 1.04 (0.43) | 2.03 (< 0.001) |
| flanks / rest of the chr1 satellite | 1.33 (0.12) | 1.67 (0.12) | 1.18 (< 0.001) | 1.34 (0.034) | 3.39 (0.021) |
| bins inside the arrays / genome | 4.57 (0.0045) | 10.18 (0.011) | 2.97 (0.005) | 5.52 (0.029) | 4.46 (0.014) |
| bins inside the arrays / own satellite block | not computable | not computable | not computable | not computable | 2.06 (< 0.001) |
| bins inside the arrays / rest of the chr1 satellite | 1.75 (< 0.001) | 2.62 (< 0.001) | 1.25 (< 0.001) | 2.05 (< 0.001) | 3.26 (0.0053) |

**Table 9.5.** rDNA contact of the chr1 interleaved arrays against their own context. Fold over each null, with the one-sided P in parentheses, for the 50-kb flanks of the arrays and for the bins inside them. Nulls: the genome, the pericentromeric satellite block that holds the arrays, and the rest of the chr1 satellite. Not computable: in HG002 the larger array is longer than every interval of the block outside the arrays. Values in Additional file 3: Data S21.

The bins inside the arrays could not be placed in their own block in HG002, because the larger array (399 kb in the maternal haplotype) is longer than every interval of the block outside the own loci. The own-block test of the flanks rests on few bins: in the primary dataset 200 kb of the block remain outside the own loci (16 retained bins), and the null has 224 distinct values (smallest detectable fold 1.16); in CHM13 it has 97. The k-mer filter keeps 57 of the 953 chr1-satellite bins in the primary dataset. Against windows of the same length tiled over the context (the analogue of the short-arm comparison), the flanks did not differ from their own block (ratio 0.98, two-sided Mann–Whitney $P = 0.86$; smallest attainable 0.071) or from the chr1 satellite (1.31, $P = 0.18$), and the bins inside the arrays lay above the chr1 satellite (1.69, $P = 0.033$).

##### *2.4 Chimpanzee*

The chimpanzee data were analyzed on the chimpanzee assembly itself (Supplementary Methods SM10), with two caveats that do not apply to the human data: rDNA may be incompletely represented in this assembly (0.75 Mb masked, against 0.43 Mb in HG002 and 3.68 Mb in T2T-CHM13), and chimpanzee subtelomeres are far less mappable than human ones (they retained 0.35 of the genome rate, against 0.83–0.89 in human). Over the genome, the 4 arrays on NOR-bearing chromosomes were enriched 10.5-fold; loci away from the NOR were enriched more as a set (18.5-fold), mainly through isolated loci in the pericentromere of the hsa20 homolog, and the per-locus difference was not significant ($P$ = 0.095); the juxtaposed arrays of the hsa4 and hsa3 homologs were not enriched (1.16-fold, $P$ = 0.17).

Against the floor of their own chromosome, a weaker negative here (Supplementary Methods SM10), the chimpanzee data reproduce the human picture (Table 9.6).

| district set (regions) | fold over floor | *P* | S |
| --- | --- | --- | --- |
| NOR-bearing short arms, ceiling (5) | 7.71 | no test | 1 |
| NOR-arm interleaved arrays (4) | 5.07 | < 0.001 | 0.79 |
| hsa15-homolog interleaved arrays (3) | 4.55 | 0.0013 | 0.74 |
| hsa4-homolog juxtaposed arrays, the counterpart of 4q35 (4 intervals, 7 arrays) | 1.73 | 0.029 | 0.27 |
| hsa3-homolog juxtaposed array (1) | 3.07 | 0.018 | 0.55 |

**Table 9.6.** rDNA contact of D4Z4-like districts in the chimpanzee (Dovetail Omni-C, mPanTro3). Fold over the floor of the district's own chromosome, one-sided run-test P and scale S; number of regions in parentheses. The NOR-bearing short arms set the ceiling (S = 1) and are not tested. hsa, homolog of the human chromosome. Values in Additional file 3: Data S21.

The interleaved arrays on the NOR-bearing chromosomes and on the hsa15 homolog are strongly enriched, as in human, whereas the arrays of the hsa4 homolog, the counterpart of 4q35, lie close to their floor (S 0.27), within the range of the human 4q35/10q26 district in the two Omni-C mappings, the same assay (1.33- and 2.00-fold; S 0.08 and 0.20). The two juxtaposed loci were first tested as one set (2.44-fold, $P$ = 0.0066; S 0.44). Tested separately, the set value comes mainly from the hsa3-homolog array, an interstitial array that all great apes carry and human lacks, which therefore has no human counterpart. The chimpanzee juxtaposed regions span the arrays and their flanks, whereas the human 4q35/10q26 district is the proximal flank 40–90 kb beyond the array; in human, bins inside an array read higher than its flanks, so the chimpanzee values may be higher than a flank-only measurement would be. The two loci were tested separately as described in Supplementary Methods SM10.

#### 3. Limitations

- **Read span.** D4Z4 units are 3.3 kb, the arrays tens to hundreds of kilobases, and the acrocentric short arms share long segmental duplications. Neither 150 bp Hi-C ends nor the fragments of Pore-C concatemers can be placed uniquely in these regions. The arrays were measured through their flanks, and the result depends on how multi-mapping reads are treated (Section 2.1).
- **rDNA without a chromosome.** All rDNA reads were assigned to one consensus. Contacts within and between chromosomes cannot be separated, and contacts cannot be reported per NOR.

- **Neighborhood, not sequence.** The arrays on NOR-bearing arms do not differ from the rest of their short arm, and the isolated loci are similar to the pericentromeric satellites around them. The data cannot attribute contact to the D4Z4-like sequence itself.
- **Structure at the NOR.** The mappability filter removes most short-arm bins, and the rDNA is represented by a single bin. Domain structure on the short arms and at the NOR could therefore not be assessed.
- **Cell types and replicates.** The data come from one lymphoblastoid line (HG002) and one hTERT-immortalized line (CHM13). No biological replicates were available, and differences between cell types were not assessed.
- **Small classes.** The 4q35/10q26 class has 2 loci per haplotype. This limits the enrichment that could be detected (smallest detectable folds in Section 2.3), and 4q35 and 10q26 were not compared with each other.
- **Scope of the acrocentric statement.** Chromosome placement of catalog contigs was available for T2T-CHM13 (contig registry) and HG002 v1.1 (contigs named by chromosome); the HPRC catalog contigs carry no placement. In these genomes, all D4Z4-like elements on chr13, chr14, chr15, chr21 and chr22 lie within 12.15 Mb of the chromosome start, on the short arms. This was not assessed in the other assemblies.

#### Supplementary Note 10. The architecture threshold: 0.5, 0.7 and 0.9

An array is juxtaposed when its abutting fraction, the share of its inter-unit gaps of 50 bp or shorter, is at least 0.5 (primary analysis) and interleaved otherwise; 0.7 and 0.9 were run as sensitivity analyses (Methods; Table 6). This note reports what the choice costs, because a reader may reasonably ask whether a cut at the midpoint of a bounded fraction creates the two classes it then describes.

**The distribution is not continuous across the cut.** Over the 17,963 arrays of the HPRC haplotypes, the abutting fraction is almost entirely at one end or the other: 1,144 arrays have an abutting fraction of 0.95 or more and 16,805 have less than 0.45. Only **14 arrays of 17,963 (0.08%)** fall anywhere between 0.45 and 0.95, and the three 0.05-wide bins that straddle 0.5 contain 1, 1 and 0 arrays. The classification is therefore not sensitive to where in that empty interval the threshold is placed; moving it from 0.5 to 0.9 moves 10 arrays.

**The class memberships barely change.** At the three thresholds the juxtaposed class holds 1,157, 1,153 and 1,147 arrays and the interleaved class 16,806, 16,810 and 16,816 (Table 10.1).

| abutting-fraction threshold | juxtaposed arrays | of these, L01-dominated | of these, a majority of units ≥ 3,100 bp | arrays on which the three views disagree |
| --- | --- | --- | --- | --- |
| 0.5 (primary) | 1,157 | 1,154 | 1,154 | 3 |
| 0.7 | 1,153 | 1,153 | 1,153 | 1 |
| 0.9 | 1,147 | 1,147 | 1,147 | 7 |

**Table 10.1.** Array classes at three abutting-fraction thresholds. For each threshold, the number of juxtaposed HPRC arrays (of 17,963), how many of these are L01-dominated and how many have a majority of units of at least 3,100 bp, and the number of arrays on which architecture, dominant lineage and unit length disagree. The threshold used throughout the study is 0.5.

The three views of an array — its architecture, its dominant lineage and whether a majority of its units is at least 3,100 bp long — agree on 17,960 of the 17,963 arrays at the primary threshold. The three exceptions at 0.5 are the one array of six L07 units recurring in three maternal haplotypes, described in Supplementary Note 2. At 0.9 the number of disagreements rises to 7, all of them juxtaposed arrays that fall below the stricter cut while remaining L01-dominated and long-unit; that is, the stricter threshold introduces disagreement rather than removing it.

**No result depends on the threshold.** The dosage comparison between superpopulations was run at all three. For juxtaposed copy number the Kruskal–Wallis effect size is $\varepsilon^2 = 0.296$, 0.299 and 0.281 at thresholds 0.5, 0.7 and 0.9, with permutation $P \leq 1 \times 10^{-4}$ and adjusted $P \leq 3 \times 10^{-4}$ throughout. For interleaved copy number it is 0.058, 0.058 and 0.060 (adjusted $P = 0.014$, 0.015 and 0.012), and for the intervening sequence of interleaved arrays 0.050, 0.050 and 0.051 (adjusted $P = 0.020$, 0.020 and 0.018). The direction, the ordering of the superpopulations and the significance of every test are the same at all three thresholds. The abutting-fraction distribution, the class concordance and the population tests at the three thresholds are among the plot tables in the code repository (Methods, Software and code availability).

### Supplementary Methods

These sections give the procedures summarized in the main Methods in full. Thresholds are collected in Table 6 of the main text. Reference numbers follow the reference list of this file.

#### SM1. Data provenance, probe sequences and telomere calls

*Human assemblies.* Of the 463 HPRC Release 2 haplotype assemblies of the study set (Methods) [33, 34], 453 were release files r2 v1.0.1, 6 were r2 v1.1.0 (both haplotypes of HG01978, HG02257 and HG03516), 2 were the HG06807 GenBank version 1.0 files and 2 the HG002 version 1.1 files. The assemblies and their quality-control files were retrieved from the HPRC Release 2 bucket (https://s3-us-west-2.amazonaws.com/human-pangenomics/) and through the HPRC Release 2 data page (https://humanpangenome.org/hprc-data-release-2/), whose release index (https://github.com/human-pangenomics/hprc_intermediate_assembly, data_tables) lists the GenBank accession of each assembly; the files used are listed in Additional file 2: Table S1. Original FASTA record names were kept. T2T-CHM13 v2.0 [26] was processed with the same procedures (Methods).

*Sample metadata.* Superpopulation labels (Methods) were read from the genome population manifest of the code repository, which agrees with a second population manifest of the repository on all 223 samples that both label. The three sample identifiers without a label (Methods) are T2T-CHM13 and the two Genome in a Bottle samples of the release, HG002 (son of the Ashkenazi Jewish trio) and HG005 (son of the Han Chinese trio), whose haplotypes are counted in the census but not in the superpopulation comparisons. The sex of seven of them was taken from the HPRC Release 2 sample metadata, the manifest having none, so that all 230 enter every analysis.

*Probe sequences.* The qA and qB sequences are those of the probes used in the genotyping protocol for D4Z4 repeats at 4q and 10q, provided by V. Salsi; qA corresponds to positions 770–1,172 of GenBank U74496 (99.0% identity over 404 bp) and qB to positions 2,174–3,009 of GenBank AF017466 (100% identity over its full length of 836 bp). pLAM is the sequence annotated in the UCSC genome browser [35]. The six annotation sequences were searched like the reference unit, each with its own acceptance threshold (sequence length; minimum aligned length at 85% identity): the DUX4 coding sequence (1,275 bp; 800 bp), pLAM (772 bp; 700 bp), the DBE (475 bp; 400 bp), the DUX4 promoter (1,319 bp; 800 bp), and the telomeric qA (781 bp; 390 bp) and qB (836 bp; 800 bp) sequences. Each unit stores its best hit for each probe.

*Telomeres.* Telomeric tracts (Methods) were scored in 100-bp bins over the 50 kb of each end; a bin passed when at least half of its bases were in telomeric hexamers, and one failing bin was tolerated.

*Non-human assemblies.* The non-human assemblies (Methods; Additional file 2: Table S9, with accessions and download links) were bonobo (*Pan paniscus*, mPanPan1 maternal and paternal), chimpanzee (*Pan troglodytes*, mPanTro3 hap1 and hap2), western gorilla (*Gorilla gorilla gorilla*, mGorGor1 maternal and paternal), mountain gorilla (*Gorilla beringei beringei*, GCA_049640585.1 and GCA_049640605.1), Sumatran orangutan (*Pongo abelii*, mPonAbe1 hap1 and hap2), Bornean orangutan (*Pongo pygmaeus*, mPonPyg2 hap1 and hap2), siamang (*Symphalangus syndactylus*, mSymSyn1 hap1 and hap2), pig-tailed macaque (*Macaca nemestrina*, mMacNem1 hap1 and hap2), rhesus macaque (*Macaca mulatta*, T2T-MMU8 v2.0, GCA_049350105.2), cynomolgus macaque (*Macaca fascicularis*, T2T-MFA8 v1.1, GCA_037993035.2), common marmoset (*Callithrix jacchus*, mCalJac1 maternal and paternal), gray mouse lemur (*Microcebus murinus*, GCA_040939455.2 and GCA_040939475.2), ring-tailed lemur (*Lemur catta*, mLemCat1 primary) and Sunda colugo (*Cynocephalus volans*, mCynVol1 primary) [27]; the accession or GenomeArk path and the version of each assembly file used, from the T2T Primates releases (https://github.com/marbl/Primates) or GenomeArk (https://www.genomeark.org/), are listed in Additional file 2: Table S1. Records without such a label, report or description were left unplaced (Methods).

#### SM2. Repeat classification: mutation states, divergent copies, classifier, sub-lineages and Nei distances

*Mutation states.* Differences at adjacent reference positions were merged, so that a mutation state is an exact reference and alternative sequence at a position; calls containing N were discarded. The 170,368 core-spanning copies (Methods) carried 25,931 distinct states within the core; the 6,542 retained states comprised 4,826 single-base substitutions, 1,106 multi-base substitutions of 2–4 bp and 610 insertions or deletions. 852 is the smallest count at which a state can enter the majority consensus of a group of 1,704 copies, 1% of the core. Identical presence/absence vectors were collapsed into 32,425 unique profiles weighted by copy number.

*Divergent copies.* Profiles were clustered by Hamming distance with complete linkage; copy numbers determine the size of each branch but not the merges. At the largest gap between upper merge heights, 15 branches of 1–8 copies each (23 copies in total) were separated from all others, which held at least 116 copies, and average linkage separated the same 23 copies. They were kept in the data audit, excluded from the construction of the taxonomy, and the remaining 170,345 copies were reclustered. The copies of the branches below 0.5%, like the 23 divergent copies, received no class of their own and were assigned by the classifier (Additional file 2: Table S14).

*Classifier.* In the first pass of the two-pass classifier (Methods), lineages were scored with present/absent Bernoulli naive Bayes likelihoods over the states present in at least 10% of the copies of at least one lineage (5,397 states), with equal priors and a probability floor of 0.001. The best-scoring lineage of each copy was compared with every alternative by a five-fold empirical likelihood-ratio test: the null distribution for an alternative is the same score difference among held-out copies of that alternative, and alternatives were rejected at Holm–Bonferroni familywise $\alpha = 0.05$ [36]. A copy keeps every lineage not rejected; the best-scoring lineage is never rejected, so every copy receives at least one. In the second pass, sub-lineages were scored in the same way within each retained lineage.

*Copies outside the core.* Copies whose alignment to the reference unit does not span positions 646–3,303 (72,595) cannot be scored by the classifier, whose states are defined on the core. They were labelled by a presence-only projection over the same 5,397 states: for each lineage, the log ratio between the frequency of a state in the reference copies of the lineage and its frequency over all core-spanning copies (both floored at 0.001) was summed over the states present in the copy, and the copy took the best-scoring lineage; its sub-lineage was assigned in the same way within that lineage, from the sub-lineage states. States absent from a copy are not scored, because the part of the core missing from a partial copy cannot be observed. Of the 72,595 copies, 72,314 received a label and 281, carrying none of the states, were left unlabelled. These labels are not validated and are used only within the terminal L01 arrays (SM4).

*Sub-lineages.* Within each lineage and minor lineage, a strict-majority consensus was computed, and the non-consensus states present in at least 5% of its copies were reclustered by complete-linkage Hamming distance. The support threshold was $K = \max(200, \lceil 0.025 \times \text{lineage copy count} \rceil)$, and the smallest local cutoff whose K-supported groups covered at least 95% of the lineage was selected.

*Unit size.* Unit length per lineage (Methods) was summarized as the median, the interquartile range and the counts in 100-bp bins (Additional file 2: Table S3); unit counts are also reported with a 2,500-bp cut.

*Evaluation.* Chromosome and population labels were used only for evaluation. To assess whether the reference branch selected or created the chromosome correspondence of L01, the chromosome composition of every internal node of the dendrogram was computed over the core-spanning copies of the control assemblies; nodes with fewer than 20 control copies were not evaluated (Additional file 3: Data S2).

*Distances between lineages.* Standard multiallelic Nei identity and distance [6] were computed at the 2,658 core positions from the frequencies of the five states A, C, G, T and gap in each lineage; insertions do not occupy a reference position and were not included. With $J_X = \Sigma \Sigma p_X^2$ and $J_{XY} = \Sigma \Sigma p_X p_Y$ summed over states and positions, the identity is $I = J_{XY} / \sqrt{(J_X J_Y)}$ and the distance $D = -\ln I$. For display in Fig. S12, lineages were ordered by average-linkage clustering of the distance matrix; the ordering is not a phylogeny (Supplementary Note 1).

#### SM3. Array composition and permutation nulls

*Composition.* An array is dominated by the lineage, or sub-lineage, that holds the plurality of its assigned units (ties broken lexically, a reporting convention only); sub-lineage composition was evaluated only on units with a unique sub-lineage call. Base pairs per unit, one of the array properties recorded (Methods), is the span divided by the number of units.

*Permutation nulls.* Positional homogeneity was tested by permutation with the array geometry fixed. For the number of arrays pure for a single lineage, the complete vector of eligible labels was shuffled among all eligible positions, preserving the global label totals and all array boundaries. For same-lineage adjacency, of lineages and of sub-lineages, labels were shuffled within each array, preserving its exact composition. Both nulls used 100,000 permutations. Maximal homogeneous runs were evaluated under the within-array null, with the number of units as the primary measure and genomic span and summed repeat length as complementary measures.

*Statistics.* Spatial permutation nulls were one-sided in the stated direction, with Benjamini–Hochberg correction within each of four test families; under-clustering was not tested. Correlations between array length and homogeneity (Spearman) are descriptive; their two-sided P values are from the large-sample normal approximation to the Spearman transform and are unadjusted (Fig. S14).

#### SM4. Allele reconstruction: units, type bounds, recorded features, solving rules and acrocentric ends

*Units.* Partial L01 calls were included when L01 repeats were clustered into terminal arrays (Methods). For every allele we report the span of its arrays, the number of complete units (the pLAM-bearing terminal unit included), the number of partial elements, the number of split units (counted once) and the unit size (Methods). All L01 material proximal to the probe window lies outside the allele, and the unit size of an anchored allele (Methods) is exact with or without a telomere.

*Repeat type and restriction pattern.* The BlnI/AvrII and XapI/ApoI sites (Methods) were searched in the orientation of the element. Per array, the fraction of complete units carrying the BlnI site was compared with two bounds fixed in advance, at least 0.78 in every 10q array and at most 0.68 in every 4q array, from an earlier census of complete arrays in this study (not a published threshold), and with the fraction of L01.s01 units of the array. The correlation between the BlnI and L01.s01 fractions of an array (Pearson) is descriptive.

*Recorded features.* Features other than the arrangement of arrays were recorded as properties of the allele and never used to define its model: units, type, orientation and markers of each array; size and D4Z4 content of each spacer; distance from the distal array to the telomere and telomere length; the upstream inverted copy; the reading of the proximal window and the name of the end; the distal type; the unit size.

*Absence of positional evidence.* Absence of a feature supported only placement by elimination (Methods) and was scored only where the region was assembled: at least 45 kb upstream for the inverted copy, and more than 100 Mb proximal to the allele for the interstitial locus.

*Solving rules.* The contig classes and the five solving rules are given in Methods. Two further constraints applied: under rule 3, one end never carries evidence for two loci, and the two ends never for the same locus; under rule 5, the PD contig and the telomeric piece that form an inferred multi-array allele are of the same type.

*Optimization order.* The order of optimization and the definitions of solved, ambiguous and extra material are given in Methods. Repeat type was not used to choose between assignments; the solve was repeated with type as a tie-break only to report how many haplotypes it would additionally resolve (Supplementary Note 3).

*Placement by elimination and haplotype status.* Placement by direct evidence and by elimination follows Methods. A haplotype is solved when a unique assignment places an allele (an end with at least one complete unit) in both slots, solved with a slot without an allele when one slot is empty or holds a missing contig, and ambiguous otherwise; it is recorded with extra material when the solve leaves material over.

*Ends on acrocentric short arms.* Contigs carrying a 10q26-type segment joined to acrocentric short-arm sequence were aligned as described in Methods (minimap2 [37]), to the 4q35 and 10q26 contigs of both haplotypes of the individual; mismatches and indels were counted from the CIGAR string. In these haplotypes, telomere tracts were measured at both ends of every contig, contigs of 1 Mb or more were assigned to a T2T-CHM13 chromosome from three 50-kb interior windows, and each telomere-capped end was classified by the T2T-CHM13 chromosome end matched by its first 200 kb. A rearrangement involving another chromosome was reported only when that chromosome was assembled telomere to telomere and both terminal alleles of the haplotype were complete.

#### SM5. Extra material: description, exact copies, comparison with placed alleles and readings

*Description.* Each piece of extra material (Methods; Supplementary Methods, SM4) was described by its repeat type, its markers and the sequence outside the array, taken as a proximal segment on the probe side and a distal segment on the telomere side, both oriented by the majority strand of the L01 elements of the array. Contig lengths, read from the FASTA index, were compared with those of the contigs carrying placed ends. All pieces were aligned with minimap2 2.28 (-x asm20 -c) to T2T-CHM13 v2.0. For pieces whose terminal segment aligned to the end of chromosome 10, we recorded the length of that segment from the contig end, its span on CHM13, its identity (one minus the gap-compressed per-base divergence, minimap2 de tag) and the CHM13 chromosomes of the sequence beyond it. A chromosome was named only when the contig itself continued on one chromosome over several megabases; acrocentric short-arm sequence alone was not used to name a chromosome, because the short arms share long homologous regions [24].

*Exact copies.* Each piece was searched, over its full length and on both strands, as an exact substring of every contig of the two haplotype assemblies of its individual (sequences read from the BLAST databases with blastdbcmd 2.17.0); as a positive control, each piece had to be found once, at its own contig. The array of each piece not on an acrocentric contig was searched in the same way in the placed slot arrays of all haplotypes (array span ± 5 kb).

*Comparison with the placed alleles.* Each piece was compared with the placed alleles of its individual: the allele of its own haplotype at the slot of its type (4q35 for 4-type, 10q26 for 10-type material), the allele of the partner haplotype at the same slot and, for description, the alleles of the other slot. Markers and, for 4-type material, the ordered L01 sub-lineage series were compared directly. Sequence was aligned with BLAST+ 2.17.0 megablast (-dust no, -evalue 1e-50) [38]: the outside segments against the allele contigs from 300 kb before to 300 kb after their arrays, and the whole piece against the allele region (array span extended on each side by the piece length plus 50 kb). From the best collinear chain of HSPs, mismatches and indel bases were counted separately over the proximal flank, the array, the distal flank and the telomere tract. A piece was identical to an allele over a region only when no base differed. Differences were not used as a measure of relatedness: in a tandem array, assembly errors and true variants are of the same kind (unit gains and losses, a few bases) and occur at unknown rates.

*Readings.* The pieces were read in a fixed order: 1. A piece whose contig continues into acrocentric short-arm sequence is the end of an acrocentric short arm. 2. A piece is compatible with fragmentation combined with misphasing when the allele of the partner haplotype at the same slot, of the same type, was built from pieces or lacked the part the piece would supply, and no assembled overlap contradicted the piece belonging to it. For an array-only piece, this means a partner allele built from pieces or without a telomere. For a terminal piece, it means a partner allele without a telomere whose distal side was not assembled, or no partner allele at that slot. For a proximal piece, it means identity over its outside sequence with the partner's proximal piece at the same slot, which lacks its telomere, while the piece carries more units than that piece's lower bound. 3. A piece that overlapped the end of the placed piece of its own slot, with identical flanking sequence, and carried the part that piece lacked is compatible with fragmentation within its own haplotype. 4. The remaining pieces could be duplications produced by the assembly or alleles carried by part of the cells, which assemblies cannot tell apart. A piece was a clear-cut candidate for a mosaic allele only when all of the following held: it was complete; both ends of its haplotype were complete; its array differed in unit count or sub-lineage composition from every allele of its individual; and it carried a proximal window reading or a distal end carried by no allele of its individual. 5. Pieces that met none of the readings were left unresolved.

*Restricted census.* Individuals carrying a piece of reading 2, 3 or 5 were removed from the population and coding analyses of the terminal alleles (Methods; Supplementary Note 3).

#### SM6. Nomenclature reading: window coordinates, SSLP, in silico S/L PCR and selection of two window positions

*Coordinates and SSLP.* Probe coordinates are GRCh38 positions minus 190,061,588;

AF117653 coordinates, in which the published variants are numbered [1, 11], are probe positions plus 1,186 over the SSLP and plus 1,185 over D4F104S1. The SSLP was read as the product of the published primers (GGTGGAGTTCTGGTTTCAGC and CCTGTGCTTCAGAGGCATTTG; AF117653 1532–1694 [1]), each found once in the window with at most two mismatches and none in its last five 3′ bases; its size is the product length, plus 1 bp when the product carries the 8-nt insertion, as in the published fragment sizes [1]. The 15 D4F104S1 positions (AF117653 4409–4796, probe 3,224–3,611) were read through the alignment; a position outside the aligned interval was not observed, and a deleted base was read as a deletion.

*Window reading and complete name.* Several names in a window reading (Methods) may be of one chromosome or of both. The restriction structure of the complete name was read from the BlnI and XapI sites of every unit (Methods) [11]: at 4q35 an array without BlnI-sensitive units is standard, an array whose first unit is BlnI-sensitive and which also carries BlnI-resistant or XapI-sensitive units is H, and an array whose first unit is BlnI-resistant with BlnI-sensitive units further on is Hi. At 10q26 an array of BlnI-sensitive units without XapI-sensitive units is standard, an array whose first unit is BlnI-sensitive and which also carries BlnI-resistant or XapI-sensitive units is H, and an array without BlnI-sensitive units is T. A single discordant unit is enough, and no named end fell outside these classes.

*In silico S/L PCR.* The S and L variants of the 4qA distal end [8] were typed with the published primers (4AS-F CCCGCCCGGGCCCCTGCA, 4AL-F CGAGGACGGCGACGGAGAC and PAS-R GATCCACAGGGAGGGGGCATTTTA; expected products 286 and 330 bp) on the array span, with 8 kb on each side, of every contig of each placed end with an assembled distal end. A primer site required an exact match of its 3′-terminal 10 nt and at most two mismatches elsewhere, and a product was a forward and a reverse site facing each other 50 to 3,000 bp apart.

*Repeat type from the window.* To evaluate the window prediction of the repeat type of the proximal segment (Methods), three marker sets were compared: probe positions 2,373 and 2,989 (reference base at both, or G at 2,373 and C at 2,989, gives 4-type; reference base at 2,373 and C at 2,989 gives 10-type), the 15 published D4F104S1 positions (AF117653 4409–4796), and all variant positions of the window, the latter two scored by a lookup from signature to majority call. Each set was scored in sample and held out by individual, in 20 random splits holding out 30% of the individuals with the lookup refitted on the rest (seeds 0–19); genotypes not seen among the training individuals counted as disagreement. In this comparison a deleted base at a scored position was read as the reference base. This affects one end (NA20503_hap1 at 10q26, position 3,532); reading it as a deletion changes the held-out agreement of the 15 D4F104S1 positions from 91.7% to 91.6% (lowest split 88.3% in both cases).

*Selection of the two positions.* The two positions were chosen by greedy forward selection over the variant positions of the window, scored as the accuracy of a majority-vote lookup for the repeat type with 30% of the loci held out: 2,989 was selected first and 2,373 second, after which no further position improved the held-out accuracy. The selection used all the loci, so it is not itself held out. Positions are given as probe offsets with 25 bp of flanking sequence (Additional file 2: Table S7). The two positions were rescored on the placed ends, in sample and held out (Supplementary Note 4).

#### SM7. Coding screen: ORF extraction, hexamer tiers and placement on T2T-CHM13

*ORF extraction.* For each element carrying a DUX4 coding-sequence hit, the hit overlapping it most (then by alignment length, identity and bit score) was projected onto the element to locate the expected start codon and the end of the coding sequence. The sequence from 500 bp before the projected start to 500 bp after the projected end was extracted in transcript orientation and translated from the projected start codon to the first in-frame stop. ORFs whose projected start codon was not ATG, or that reached the end of the extracted sequence without a stop, were recorded as such. Each translated ORF was compared with DUX4-FL and with the short isoform DUX4-s (NP_001350749) by BLASTP (-max_target_seqs 2) [38], and only the HSPs against DUX4-FL were used. Reference coverage was the union of the HSP intervals, and HSP intervals were projected linearly from reference to ORF coordinates. HD1 and HD2 are 51.7% identical (31 of 60 positions, ungapped), hence the requirement of disjoint spans in ORF coordinates (Methods). ORFs shorter than 403 aa were classed as truncated and ORFs longer than 424 aa as read-through. ORFs of 403–424 aa were complete. The position of each element relative to the terminal alleles, taken from the reconstruction (Methods), was one of: distal unit of an allele, internal unit, extra material, or a contig without a terminal array.

*Polyadenylation-signal tiers.* For every element, the 1 kb after the end of its best DUX4 coding-sequence alignment was read from the contig in transcript orientation and scanned for polyadenylation-signal hexamers. AATAAA and ATTAAA form the strong tier and AGTAAA, CATAAA and TATAAA the alternative tier; the remaining annotated hexamers form the weak tier [2]. Tier and position (pLAM-equivalent or elsewhere; Methods) were recorded as separate axes. Because the coding-sequence query includes the stop codon, the window starts at the ORF stop when the ORF ends where DUX4 does, as for all 234 full-length candidates; for read-through ORFs and ORFs with a changed start codon it was not anchored on their own stop, so a strong-tier hexamer within 1 kb of such a stop may have been missed.

*Placement on T2T-CHM13.* Selected coding sequences were placed on T2T-CHM13 with blastn (-task blastn -evalue 1e-10 -max_target_seqs 10000 -max_hsps 10). Placements were ranked by merged query coverage, bit score, identity and E-value, and exact ties were kept as ambiguity. Loci falling in one T2T-CHM13 array were treated as one position. The confidence of a placement was the identity difference between the best placement and the best placement on a different chromosome (Supplementary Note 6).

*Distal units.* The distal unit is the unit carrying the qA or qB distal probe (see Methods, Allele reconstruction). An allele with more than one distal end contributes one distal unit for each. An independent recount, which took every probe-bearing unit lying within an allele array directly from the terminal-probe table and joined it to the coding table by element identifier, reproduced the same units exactly for chr10 and for the three chr4 classes (Additional file 3: Data S12, sheet distal_units).

#### SM8. Population analyses: sub-lineage enrichment, confound

#### controls and dispersion tests

*Sub-lineage enrichment.* The descriptive enrichment of a sub-lineage in a superpopulation was its share of the copies of that superpopulation divided by its share of all classified copies, computed over copies with a unique sub-lineage call. Only sub-lineages with at least 100 copies and at least 5 carrier individuals in the tested group were considered. All tests shared 1,000,000 permutations of the superpopulation label vector across sample identifiers (seed 20260915), each preserving the per-sample copy-count vector; departures were two-sided, on the absolute log-enrichment. The permuted vector contained every sample identifier, the unlabeled ones included, so that the unlabeled identifiers remained in the denominator of each test. Benjamini–Hochberg correction [39] was applied across all 743 tests.

*Overall composition.* Principal components were computed by singular value decomposition of the centered, unscaled proportion matrix (NumPy); no feature had zero variance, and a rare-feature filter (presence in at least 5 haplotypes) removed none. Homogeneity of dispersion was tested on the distances to the group centroids in the positive principal coordinates (PERMDISP equivalent) [40]. PERMANOVA and the dispersion test used 9,999 sample-constrained permutations.

*Dosage tests and confound controls.* Mean haplotype N50 and summed contig count were the individual covariates. Kruskal–Wallis tests of dosage used 9,999 sample-level permutations of $\Sigma\ R\mathrm{k}^2/n\mathrm{k}$, with Benjamini–Hochberg correction [41] within each family; a family is one test at one threshold under one control, across the three primary metrics, and the primary family is threshold 0.5 without control. The confound controls were: 1. rank residuals on N50, from the least-squares regression of the rank of the metric on the rank of the mean haplotype N50; 2. restriction to arrays on contigs of at least 10 Mb; 3. exclusion of named chrY contigs; 4. exclusion of the 19 individuals with a haplotype carrying a hybrid array in the initial array classification (n = 211); 5. exclusion of the haploid individual; 6. label permutation stratified by sex.

*Dispersion, sex and contiguity.* Dispersion was assessed with Brown–Forsythe and Levene tests without control, with the 10 Mb restriction and with the N50 rank residuals. Brown–Forsythe and Levene tests [42, 43] used SciPy, centered on the median and the mean respectively, with asymptotic $P$ values. Sex was tested as a factor, plainly and within superpopulation. Spearman correlations of each metric with N50, contig count and the number of contigs shorter than 1 Mb were computed at the individual and haplotype levels, and were corrected within each threshold × level family. For juxtaposed copies, the direction of the difference was resolved by pairwise two-sided Mann–Whitney tests between superpopulations (primary analysis only), with 9,999 permutations within each pair and Benjamini–Hochberg correction across the ten pairs.

*Unit-size comparisons.* Unit sizes were compared with the two-sided Mann–Whitney U test (normal approximation with tie correction) and, stratified by superpopulation, with the van Elteren stratified rank-sum test (weights $1/(N + 1)$) (Supplementary Note 5). The allele-size comparisons within superpopulations (15 in the full census, 13 in the restricted census; Methods) were Bonferroni-corrected (Additional file 3: Data S25).

#### SM9. Non-human analyses: DUX-like loci, NUMTs, flank projection and joint score, 5S rDNA

*DUX-like loci.* The seed search was tblastn (-task tblastn, E ≤ 0.01, BLAST+ 2.13.0) with a single 424-aa DUX4 protein query that differs from DUX4-FL at three residues (185 E/A, 225 T/P, 229 V/I). The HSP merging distance (1,275 bp; Methods) is the length of the human DUX4 coding sequence. Strand-aware local windows were extracted, ORFs were called with EMBOSS getorf [44], and ORFs overlapping the seed were kept. The strongest local blastp match to human DUX4 was recorded without an identity or length cutoff. Selected ORFs were calibrated by tblastn against T2T-CHM13 ($E \le 1 \times 10^{-5}$, one target and one HSP). DNA, protein and topology evidence were reconciled by genome coordinates. Two nearby arrays of opposite orientation were kept separate, and orientation was read from the strand of the ORF and never inferred from gap length; inter-ORF gaps were measured on the extracted inter-ORF intervals. For the orientation count, all DUX4-like ORFs between the first and the last member locus of each classified array were examined on either strand, members and non-members; human was represented by T2T-CHM13 only (HG005 excluded), and arrays with identical inter-ORF gap vectors within a species were counted once. The span of an array was defined from its first to its last member locus; an internal reversal was a DUX4-like open reading frame inside the span on the strand opposite to that of the members, and each junction between adjacent open reading frames inside a span was a possible inversion site, used as the denominator of the inversion rate, and an inversion event was a change of strand at such a junction (Fig. S9).

*Spacer annotation.* Because a single repeat library annotates the spacers of different lineages unevenly, the spacer sequence (the sequence between consecutive DUX4-like open reading frames inside a proto-array) was annotated in three layers, assigned base by base. The curated layer was RepeatMasker 4.2.4 with curated Dfam families (-species Mammalia -e hmmer -qq; nhmmscan 3.4, FamDB HMM-Dfam 4.0). The uncurated layer came from a second run with curated and uncurated families (-e rmblast -uncurated -s; -species Primates for every primate and Euarchontoglires for the colugo) and annotated only the bases left by curated families of either run. The manual layer covered every uncurated family contributing at least 2% of the spacer bases of an assembly or occurring in at least three species, and every run of at least 50 unannotated bases. Family consensus sequences and residual runs were aligned with blastn (BLAST+ 2.17.0) against the curated Dfam library, the mitochondrial genomes present in the assemblies, T2T-CHM13, the spacers of every assembly and, for residual runs, the genome of their own species, and were screened for tandem structure with TRF (2 7 7 80 10 50 2000) and for repeated 16-mers. The manual layer never relabels a curated base. The quantity reported is the characterized fraction: the merged length of a spacer annotated by the three layers together over its length, given as the median over the spacers of an assembly (Data S26 column median_frac_characterised) and as a fraction of all spacer bases of the assembly (assembly_frac_characterised). The cumulative values after the curated layer alone and after the curated and uncurated layers are in the columns *_frac_curated and *_frac_cur_uncur; the column *_frac_identified equals *_frac_cur_uncur in every row and is not the three-layer value. Because the manual layer is built from BLAST+ alignments and not from RepeatMasker output, the characterized fraction is not a RepeatMasker-annotated fraction.

*NUMTs.* Every spacer was searched against complete mitochondrial genomes of the primate and outgroup species from NCBI RefSeq, the human rCRS (NC_012920.1) and further macaque records from GenBank, together with the mitochondrial contigs of the rhesus and mouse lemur assemblies (Additional file 3: Data S27). The search used blastn (-task blastn, -evalue 1e-10); HSPs of at least 150 bp were merged when less than 50 bp apart, and blocks of at least 200 bp were kept. Blocks were joined into one insertion event when they aligned to each other at 95% identity or more over at least half of the shorter block (single linkage). For each event, homologous segments were cut from every mitochondrial record through the rCRS alignment of a block of typical length.

*Paired-flank mapping: anchors, search and chaining.* For chr4 and chr10, the two 30-kb windows adjacent to each array of T2T-CHM13 were used as anchors: chr4 A, 193,403,358–193,433,357; chr4 B, 193,543,626–193,573,625; chr10 A, 134,585,847–134,615,846; chr10 B, 134,726,549–134,756,548. They were searched against the ape assemblies with masked megablast (-dust yes -soft_masking true -evalue 1e-20 -word_size 28 -max_target_seqs 50 -max_hsps 50), and HSPs shorter than 500 bp or below 80% identity were removed. Compatible HSPs were chained on the same contig and strand, in the same order, with gaps and gap disagreement of at most 10 kb; coverage was the union of the chained query coordinates over the anchor length. A pair of an A and a B chain (Methods) was confident when both flanks were covered at 0.35 or more, and partial when only one was.

*Joint score.* Placements were ranked by decreasing joint score after collapsing pairs at the same physical position (same contig and orientation, with both A chains and both B chains overlapping reciprocally by at least 80%). The joint score of a pair was $2,000,000 \times \min(c_A, c_B) + 1,000,000 \times (c_A + c_B) + 100 \times (p_A + p_B) + s_A + s_B - 0.001 \times d$, where $c$ is the fraction of the anchor covered by its chain, $p$ the HSP-length-weighted percent identity of the chain, $s$ the summed bit score of its HSPs and $d$ the separation in bp between the two chains.

*Reach layers.* Each placement was then scored against the classified arrays (at least 5 DUX4-like loci) on its contig. A projected flank was in the vicinity of an array when the gap between them, the number of bases strictly between the two intervals (0 when they overlap), was at most D. A placement brackets an array (layer 1) when the array overlaps the region between the projected flanks and both flanks are in its vicinity. It has both ends in the vicinity (layer 2) when both flanks are in the vicinity of an array that does not lie between them, and one end in the vicinity (layer 3) when only one flank is. Otherwise it did not reach an array (layer 4). Each placement took its lowest layer over the arrays of its contig, with ties broken by the smaller flank-to-array distance, and the class of that array. D was 30 kb, with 100 kb and 1 Mb as sensitivity (Methods). Juxtaposed arrays were assigned to the human-homologous chromosome named in the assembly record. The bonobo hsa3 array was projected onto human chr3 by the same engine run in the reverse direction, with newly projected full-length 50-kb target-side flanks as anchors rather than HSP fragments.

*5S rDNA.* 5S calls were summarized in 1-Mb bins, and density runs were labeled as one primary run and at most two secondary runs. Each run had internal gaps of at most 25 kb and at least 10 hits, and a secondary run also had at least 25% of the primary hit count.

#### SM10. Chromatin-contact analysis: data, mapping, counting, filters, region classes, calibration and tests

*Data.* Four public chromatin-contact datasets were analyzed (Table SM10.1).

| genome | assay | cell type | reads used | analysis reference |
| --- | --- | --- | --- | --- |
| HG002 | Pore-C (Oxford Nanopore), SRA SRR27664048 | lymphoblastoid (GM24385) | all reads (78.2 M reads, 664 M aligned fragments) | HG002 v1.1 [45]: maternal haplotype with paternal chrY (haploid); maternal and paternal haplotypes (diploid) |
| HG002 | Dovetail Omni-C (HPRC) | lymphoblastoid (GM24385) | first 300 M read pairs (haploid reference); first 100 M (diploid reference) | as above |
| CHM13 | Arima Hi-C (T2T consortium) | CHM13hTERT | first 300 M read pairs | T2T-CHM13 v2.0 [26] |
| chimpanzee | Dovetail Omni-C (GenomeArk) | lymphoblastoid (AG18354) | first 300 M read pairs | mPanTro3 hap2 with hap1 chrX [27] |

**Table SM10.1.** Chromatin-contact datasets. Genome, assay and source, cell type, reads used and the reference to which the reads were mapped. M, million.

“First N pairs” refers to file order, not to a random subsample.

The HG002 Pore-C dataset (Oxford Nanopore PromethION; SRA SRR27664048, SRX23331879, BioProject PRJNA1066887) comprises 78,324,954 reads (270.2 Gb), all used; 78,220,848 of them (99.87%) produced at least one primary alignment chain and form the denominator throughout (78.2 M in the table above). The HG002 Omni-C data are from HPRC_PLUS run HiC_1 NovaSeq_1 S1, lanes L001 and L002 (Illumina 2 × 150), and the CHM13hTERT Arima Hi-C data from replicates 1 and 2, lane 1, of the T2T consortium. The Omni-C and Arima data are release files of the HPRC and T2T consortia rather than SRA submissions, and are identified by their release paths: HG002 Omni-C, s3://human-pangenomics/working/HPRC_PLUS/HG002/raw_data/hic/HG002.HiC_1_NovaSeq_1_S1_L00{1,2}_R{1,2}_001.fastq.gz; CHM13hTERT Arima Hi-C, s3://human-pangenomics/T2T/CHM13/arima/CHM13.rep{1,2}_lane1_R{1,2}.fastq.gz; chimpanzee AG18354 Omni-C, s3://genomeark/species/Pan_troglodytes/mPanTro3/genomic_data/dovetail/G929_Chimp_a_{1_S5,2_S11}_R{1,2}_001.fastq.gz. Per-file md5 checksums are listed in the code repository (contact_analysis/DATA_SOURCES.tsv). The chimpanzee dataset was analyzed on its own assembly, without projection onto the human genome.

*References and rDNA.* One haploid reference was built per genome. rDNA-like sequence in each assembly was hard-masked, and KY962518.1 was appended as a separate contig (Methods). For masking, 1 kb windows (step 500 bp) of the 45S rDNA consensus KY962518.1 (44,838 bp) were aligned with minimap2 (asm20) [37]; windows overlapping its annotated Alu, tandem-repeat and MER45C features were excluded. Hits of at least 800 bp and 85% identity were merged within 2 kb and masked. For HG002, a diploid reference (maternal and paternal haplotypes) was built in the same way.

*Mapping with all alignments kept.* Hi-C reads were mapped with bwa-mem2 [46] (Methods), so that every alignment found was written with its own score. For each read end, placements with the best alignment score (tier 0) and placements within 5 score units of it (tier 1, one substitution) were recorded. Pore-C reads were mapped with minimap2 in chaining mode (Methods). For each fragment, the primary chain and the secondary chains nearest to it on the read were recorded. Placements with the maximum chaining score (tier 0) or within 40 points of it (tier 1, an approximation of one substitution) were kept. Supplementary records and unmapped reads were ignored. An rDNA end or fragment was a primary alignment on the rDNA contig with MAPQ of at least 10.

*Counting settings and contact metric.* Three counting settings were defined before any data were examined: - (i) unique: the primary placement, with MAPQ of at least 30; - (ii) fractional: each tier-0 placement weighted 1/N, where N is the number of equally good placements [47]; - (iii) fractional over tier-0 and tier-1 placements.

Each read end or fragment contributed a total weight of 1. The posterior allocation of mHi-C [47] was not run, because it requires a restriction-fragment file that Omni-C and Pore-C libraries do not have. Weights were summed in 10 kb bins. For Pore-C, contacts were counted at the level of the concatemer [48], and the rDNA-contact rate of a bin was defined as in Methods [49]. The value of a locus was the ratio of these sums over its retained bins. Matrices balanced by iterative correction [50] were built at 100 kb with cooler [51]. They were used as a check only, because 100 kb bins cannot resolve 50 kb flanks. Resolution was assessed with the criterion of Rao et al. [52]: the smallest bin size at which at least 80% of bins carry at least 1,000 contacts.

*Mappability filters.* Three bin filters were defined: - none; - a data-derived filter: at least 20 read ends, of which at least 50% at MAPQ of at least 30; - a k-mer filter: a bin was retained when its length-weighted mean GenMap 1.3.0 mappability [53] (K = 150, E = 2) on the analysis reference was at least 0.5.

Under every filter, a bin also required a total weight greater than 0.

*Region classes.* Four known features were used for calibration and validation: - V1, the NOR-bearing short arms (from the contig start to the start of the largest alpha-satellite run); - V2, published nucleolus-associated domains (NADs): IMR90 NADs [54], HeLa top NADs [55] and hNADs [56], lifted to T2T-CHM13 with UCSC chains and to the HG002 haplotypes with minimap2 and paftools liftover; - V3, the 300 kb distal to each main 45S cluster (rDNA distal-junction flanks); - V4, HSat2, HSat3 and βSat blocks outside the short arms (pericentromeric satellites).

D4Z4-like loci were grouped into four classes: 1. interleaved arrays on the NOR-bearing short arms; 2. interleaved arrays on contigs without a 45S cluster (human chr1; in chimpanzee, the hsa15 homolog); 3. isolated DUX4-like loci outside the short arms and outside the classified arrays, defined by blastn of the DUX4 open reading frame (HSPs with $E \leq 1 \times 10^{-20}$ and ≥ 600 bp, merged within 20 kb); 4. the 4q35 and 10q26 arrays (in chimpanzee, the juxtaposed arrays of the hsa4 and hsa3 homologs).

Arrays were taken from the paper tables for T2T-CHM13 and mPanTro3 and re-derived with the same rule for HG002. Classes 1–3 were measured over 50 kb flanks on both sides (100 kb as sensitivity). The 4q35 and 10q26 loci were measured over the proximal flank from 40 to 90 kb beyond the array (40–140 kb as sensitivity), because the first 40 kb are shared by 4q and 10q. Bins inside the arrays were excluded from the per-locus values of every class. In the permutation tests of region sets (see Enrichment tests and comparisons, below), each locus was represented by the interval from its first to its last flank bin, which for an array includes the retained bins inside it, and the intervals were passed as closed coordinates, which added the adjacent bin at each end. Subtelomeres were the terminal 500 kb of chromosome ends that carry no array and fewer than 3 DUX4-like loci in the terminal 2 Mb. The short-arm reference was the set of V1 bins at least 50 kb from any DUX4-like locus.

An isolated DUX4-like locus lying within 100 kb of a classified array was assigned to that array and removed from the isolated class. This rule was added after the first analysis, when single loci adjacent to the 4q35 and 10q26 arrays were found classed as isolated. Nine isolated-class units, comprising 16 DUX4-like loci, were reassigned, and all affected tests were rerun with the same seed. The 4q35/10q26 and chr1 classes reproduced their previous values exactly. The values reported in Supplementary Note 9 are the corrected ones.

*Calibration on known nucleolar biology.* The counting setting and the filter (nine combinations) were chosen per dataset, before any D4Z4 value was computed. The criterion was how well each combination separated V1 and V2 from the genome. The score was the mean of the two areas under the curve (AUC) of V1 and V2 units against background windows of matched length (V1 only for chimpanzee). Among the combinations within 0.02 of the best score, the fractional setting retaining most of the genome was chosen. The unique setting was allowed only if it outscored the fractional settings by more than 0.02, which never happened. V3 and V4 were held out, and each was required to reach an AUC above 0.5. The chosen combinations were: - fractional (ii) with the k-mer filter, for HG002 Pore-C and Omni-C on the haploid reference; - (iii) without filter, for HG002 Pore-C on the diploid reference; - (ii) without filter, for HG002 Omni-C on the diploid reference and for chimpanzee; - (iii) with the k-mer filter, for CHM13.

*Enrichment tests and comparisons.* Enrichment over the genome was tested with regioneR 1.42.0 permTest [57]. Each region set was placed at random 10,000 times over the assembly, with the rDNA mask and the set’s own loci masked. The statistic was the rDNA-contacting weight divided by the total weight over the retained bins of the set. Random placements without retained bins were redrawn. $P$ values are one-sided (enrichment). The 10,000 permutations were drawn by 8 parallel workers started from the same random state (regioneR mc.set.seed = FALSE after set.seed with the default generator), so they comprise 1,250 distinct placements, each repeated 8 times; the smallest attainable $P$ is $8.0 \times 10^{-4}$, and values at that floor are given as $P < 0.001$. The chr1 arrays were also tested against their own context. Regions of the same size were placed at random inside the satellite block that holds them (HSat2, HSat3 and βSat blocks merged within 10 kb) and inside all such blocks of the same chr1, outside their own loci, the rDNA mask and 50 kb around any DUX4-like locus, and were redrawn until they overlapped a retained bin. Their 50-kb flanks and the bins inside the arrays were tested separately, with 10,000 permutations drawn from independent random streams (L’Ecuyer-CMRG, mc.set.seed = TRUE). The diploid tests use the five chr1 arrays of the two haplotypes and leave out the paternal chr10 array of the published diploid class. The smallest detectable fold is the 95th percentile of the permutation null divided by its mean. Locus values of arrays on NOR-bearing short arms and of loci away from the NOR were compared with two-sided Mann–Whitney tests (scipy.stats.mannwhitneyu) [58]. Two further comparisons were descriptive: arrays on NOR-bearing short arms against windows of the short-arm reference, and the 4q35/10q26 loci against subtelomere windows at matched distance from the telomere. The primary dataset was HG002 Pore-C on the haploid reference, because it was the only dataset in which the published NAD set was enriched (Supplementary Note 9, Section 2.2).

*Districts against a matched floor.* The D4Z4 district, not the D4Z4 sequence, is the unit of inference (Methods; Supplementary Note 9), and the comparisons of arrays with their own short arm or satellite block are reported as descriptive only. Each district set (arrays on NOR-bearing short arms, 50-kb flanks and bins inside the arrays separately; the chr1 arrays, likewise; the proximal flanks of the 4q35 and 10q26 arrays; in chimpanzee, the NOR-arm arrays, the hsa15-homolog interleaved arrays and the hsa4- and hsa3-homolog juxtaposed arrays) was read against a negative control, the floor: the pooled rDNA-contact rate of the negative universe of the same chromosome, that is, all retained bins of that chromosome outside the rDNA mask, every DUX4-like locus and every censat satellite interval, each extended by 50 kb, the short arms of chr13, chr14, chr15, chr21 and chr22 and the union of the published NAD sets. For a set, the per-chromosome floors were weighted by the total weight of its regions, and fold over the floor is the set rate divided by this weighted floor. The NOR-bearing short arms (V1) and the 300 kb distal to the 45S clusters (V3) were read against their own floors as positive controls. Fold over the floor was tested by a run test: each set was represented by its runs of consecutive retained bins, and each of 10,000 permutations drew, for every run, a run of the same number of consecutive retained bins from the negative universe of the same chromosome, without crossing a gap of the universe and without overlap (regioneR 1.42.0, one-sided, independent L’Ecuyer-CMRG streams, mc.set.seed = TRUE); the smallest attainable $P$ is 1/10,001. $P$ values in Supplementary Note 9 and in Additional file 3: Data S21 are nominal. Across the 29 run tests of the five human datasets and chimpanzee (25 human; in chimpanzee the NOR-arm, hsa15-homolog, hsa4-homolog and hsa3-homolog sets, the combined juxtaposed set excluded), the false discovery rate (FDR) was controlled with the Benjamini–Hochberg procedure; the more conservative Holm procedure was applied to the same tests for comparison. The scale S (Methods) places each district between the floor (0) and the NOR-bearing short arms (1). In chimpanzee no censat or NAD annotation exists; the universe there excludes only the rDNA mask, DUX4-like loci with 50 kb on each side and the NOR-bearing short arms, a weaker negative. In chimpanzee the hsa4-homolog and hsa3-homolog juxtaposed arrays were also tested separately (Supplementary Note 9, Section 2.4), with the same run test re-implemented on the per-bin records of the negative-control job (10,000 permutations, seed 1); the re-implementation reproduces the combined set (2.44-fold, $P = 0.0061$ against 0.0066). This design was fixed before any negative-control value was computed; a first version that required placements of the same length as the region was replaced before any test value was computed, because the NOR-bearing short arms (7.7–16 Mb) are longer than every negative stretch of their chromosomes.

*Software and code availability.* Analyses ran in a micromamba 2.5.0 environment with Python 3.11, cooler 0.10.4, pairtools 1.1.3 [59], R with regioneR 1.42.0, GenMap 1.3.0, UCSC liftOver, and minimap2 2.31 with paftools. Every step is recorded in the workflow log of the analysis repository. The code is available at https://github.com/matteo14c/d4z4-pangenome and archived at Zenodo under 10.5281/zenodo.24794904.

### References cited in Additional file 1


1. Lemmers RJLF, Wohlgemuth M, van der Gaag KJ, et al. Specific sequence variations within the 4q35 region are associated with facioscapulohumeral muscular dystrophy. Am J Hum Genet. 2007;81:884–94. doi:10.1086/521986
2. Lemmers RJLF, van der Vliet PJ, Klooster R, et al. A unifying genetic model for facioscapulohumeral muscular dystrophy. Science. 2010;329:1650–3. doi:10.1126/science.1189044
3. Deidda G, Cacurri S, Grisanti P, et al. Physical mapping evidence for a duplicated region on chromosome 10qter showing high homology with the facioscapulohumeral muscular dystrophy locus on chromosome 4qter. Eur J Hum Genet. 1995;3:155–67. doi:10.1159/000472291
4. Bakker E, Wijmenga C, Vossen RH, et al. The FSHD-linked locus D4F104S1 (p13E-11) on 4q35 has a homologue on 10qter. Muscle Nerve Suppl. 1995:S39–44.
5. van Geel M, Dickson MC, Beck AF, et al. Genomic analysis of human chromosome 10q and 4q telomeres suggests a common origin. Genomics. 2002;79:210–7. doi:10.1006/geno.2002.6690
6. Nei M. Genetic distance between populations. Am Nat. 1972;106:283–92. doi:10.1086/282771
7. Ansseau E, Laoudj-Chenivesse D, Marcowycz A, et al. DUX4c is up-regulated in FSHD. It induces the MYF5 protein and human myoblast proliferation. PLoS One. 2009;4:e7482. doi:10.1371/journal.pone.0007482
8. Lemmers RJLF, van der Vliet PJ, Balog J, et al. Deep characterization of a common D4Z4 variant identifies biallelic DUX4 expression as a modifier for disease penetrance in FSHD2. Eur J Hum Genet. 2018;26:94–106. doi:10.1038/s41431-017-0015-0
9. Deidda G, Cacurri S, Piazzo N, et al. Direct detection of 4q35 rearrangements implicated in facioscapulohumeral muscular dystrophy (FSHD). J Med Genet. 1996;33:361–5. doi:10.1136/jmg.33.5.361
10. Lemmers RJLF, de Kievit P, van Geel M, et al. Complete allele information in the diagnosis of facioscapulohumeral muscular dystrophy by triple DNA analysis. Ann Neurol. 2001;50:816–9. doi:10.1002/ana.10057
11. Lemmers RJLF, van der Vliet PJ, van der Gaag KJ, et al. Worldwide population analysis of the 4q and 10q subtelomeres identifies only four discrete interchromosomal sequence transfers in human evolution. Am J Hum Genet. 2010;86:364–77. doi:10.1016/j.ajhg.2010.01.035
12. Lemmers RJ, van der Maarel SM, van Deutekom JC, et al. Inter- and intrachromosomal sub-telomeric rearrangements on 4q35: implications for facioscapulohumeral muscular dystrophy (FSHD) aetiology and diagnosis. Hum Mol Genet. 1998;7:1207–14. doi:10.1093/hmg/7.8.1207
13. van Overveld PG, Lemmers RJ, Deidda G, et al. Interchromosomal repeat array interactions between chromosomes 4 and 10: a model for subtelomeric plasticity. Hum Mol Genet. 2000;9:2879–84. doi:10.1093/hmg/9.19.2879
14. Matsumura T, Goto K, Yamanaka G, et al. Chromosome 4q;10q translocations; comparison with different ethnic populations and FSHD patients. BMC Neurol. 2002;2:7. doi:10.1186/1471-2377-2-7
15. Lemmers RJLF, van der Vliet PJ, Vreijling JP, et al. Cis D4Z4 repeat duplications associated with facioscapulohumeral muscular dystrophy type 2. Hum Mol Genet. 2018;27:3488–3497. doi:10.1093/hmg/ddy236

16. Lemmers RJLF, Butterfield R, van der Vliet PJ, et al. Autosomal dominant in cis D4Z4 repeat array duplication alleles in facioscapulohumeral dystrophy. Brain. 2024;147:414–426. doi:10.1093/brain/awad312
17. van der Maarel SM, Deidda G, Lemmers RJ, et al. De novo facioscapulohumeral muscular dystrophy: frequent somatic mosaicism, sex-dependent phenotype, and the role of mitotic transchromosomal repeat interaction between chromosomes 4 and 10. Am J Hum Genet. 2000;66:26–35. doi:10.1086/302730
18. Ma Y, Schwager Karpukhina A, Dib C, et al. Exchange of subtelomeric regions between chromosomes 4q and 10q reverts the FSHD genotype and phenotype. Sci Adv. 2024;10:eadl1922. doi:10.1126/sciadv.adl1922
19. Mostacciuolo ML, Pastorello E, Vazza G, et al. Facioscapulohumeral muscular dystrophy: epidemiological and molecular study in a north-east Italian population sample. Clin Genet. 2009;75:550–5. doi:10.1111/j.1399-0004.2009.01158.x
20. Deenen JCW, Arnts H, van der Maarel SM, et al. Population-based incidence and prevalence of facioscapulohumeral dystrophy. Neurology. 2014;83:1056–9. doi:10.1212/wnl.0000000000000797
21. Scionti I, Greco F, Ricci G, et al. Large-scale population analysis challenges the current criteria for the molecular diagnosis of fascioscapulohumeral muscular dystrophy. Am J Hum Genet. 2012;90:628–35. doi:10.1016/j.ajhg.2012.02.019
22. Leidenroth A, Hewitt JE. A family history of DUX4: phylogenetic analysis of DUXA, B, C and Duxbl reveals the ancestral DUX gene. BMC Evol Biol. 2010;10:364. doi:10.1186/1471-2148-10-364
23. Whiddon JL, Langford AT, Wong CJ, et al. Conservation and innovation in the DUX4-family gene network. Nat Genet. 2017;49:935–940. doi:10.1038/ng.3846
24. Guarracino A, Buonaiuto S, de Lima LG, et al. Recombination between heterologous human acrocentric chromosomes. Nature. 2023;617:335–343. doi:10.1038/s41586-023-05976-y
25. Lemmers RJLF, van der Vliet PJ, Blatnik A, et al. Chromosome 10q-linked FSHD identifies DUX4 as principal disease gene. J Med Genet. 2022;59:180–188. doi:10.1136/jmedgenet-2020-107041
26. Nurk S, Koren S, Rhie A, et al. The complete sequence of a human genome. Science. 2022;376:44–53. doi:10.1126/science.abj6987
27. Yoo D, Rhie A, Hebbar P, et al. Complete sequencing of ape genomes. Nature. 2025;641:401–418. doi:10.1038/s41586-025-08816-3
28. Bodega B, Cardone MF, Müller S, et al. Evolutionary genomic remodelling of the human 4q subtelomere (4q35.2). BMC Evol Biol. 2007;7:39. doi:10.1186/1471-2148-7-39
29. Henderson AS, Warburton D, Megraw-Ripley S, Atwood KC. The chromosomal location of rDNA in the Sumatran orangutan, Pongo pygmaeus albei. Cytogenet Cell Genet. 1979;23:213–6. doi:10.1159/000131328
30. Gosden JR, Lawrie SS, Seuánez HN. Ribosomal and human-homologous repeated DNA distribution in the orangutan (Pongo pygmaeus). Comparison with the distribution of these DNAs in the other species of the Hominidae. Cytogenet Cell Genet. 1978;21:1–10. doi:10.1159/000130873
31. Winokur ST, Bengtsson U, Vargas JC, et al. The evolutionary distribution and structural organization of the homeobox-containing repeat D4Z4 indicates a functional role for the ancestral copy in the FSHD region. Hum Mol Genet. 1996;5:1567–75. doi:10.1093/hmg/5.10.1567
32. Lyle R, Wright TJ, Clark LN, et al. The FSHD-associated repeat, D4Z4, is a member of a dispersed family of homeobox-containing repeats, subsets of which are clustered on the short arms of the acrocentric chromosomes. Genomics. 1995;28:389–97. doi:10.1006/geno.1995.1166
33. Liao WW, Asri M, Ebler J, et al. A draft human pangenome reference. Nature. 2023;617:312–324. doi:10.1038/s41586-023-05896-x
34. Lucas JK, Hebbar P, Liao WW, et al. HPRC2: A human pangenome reference with

near-complete coverage of common genetic variation. openRxiv. 2026. doi:10.64898/2026.07.21.739710

35. Salsi V, Chiara M, Pini S, et al. A human pan-genomic analysis reconfigures the genetic and epigenetic make up of facioscapulohumeral muscular dystrophy. medRxiv. 2023. doi:10.1101/2023.06.13.23291337
36. Holm S. A simple sequentially rejective multiple test procedure. Scand J Stat. 1979;6:65–70.
37. Li H. Minimap2: pairwise alignment for nucleotide sequences. Bioinformatics. 2018;34:3094–100. doi:10.1093/bioinformatics/bty191
38. Camacho C, Coulouris G, Avagyan V, et al. BLAST+: architecture and applications. BMC Bioinformatics. 2009;10:421. doi:10.1186/1471-2105-10-421
39. Benjamini Y, Hochberg Y. Controlling the false discovery rate: a practical and powerful approach to multiple testing. J R Stat Soc Series B Stat Methodol. 1995;57:289–300. doi:10.1111/j.2517-6161.1995.tb02031.x
40. Anderson MJ. Distance-based tests for homogeneity of multivariate dispersions. Biometrics. 2006;62:245–53. doi:10.1111/j.1541-0420.2005.00440.x
41. Seabold S, Perktold J. Statsmodels: econometric and statistical modeling with Python. In: Proceedings of the 9th Python in Science Conference. 2010. p. 92–6. doi:10.25080/Majora-92bf1922-011
42. Brown MB, Forsythe AB. Robust tests for the equality of variances. J Am Stat Assoc. 1974;69:364–7. doi:10.1080/01621459.1974.10482955
43. Levene H. Robust tests for equality of variances. In: Olkin I, editor. Contributions to probability and statistics: essays in honor of Harold Hotelling. Stanford: Stanford University Press; 1960. p. 278–92.
44. Rice P, Longden I, Bleasby A. EMBOSS: the European Molecular Biology Open Software Suite. Trends Genet. 2000;16:276–7. doi:10.1016/s0168-9525(00)02024-2
45. Hansen NF, Dwarshuis N, Ji HJ, et al. A complete diploid human genome benchmark for personalized genomics. Cell. 2026;189:4857–4875.e31. doi:10.1016/j.cell.2026.06.016
46. Vasimuddin M, Misra S, Li H, Aluru S. Efficient architecture-aware acceleration of BWA-MEM for multicore systems. In: 2019 IEEE International Parallel and Distributed Processing Symposium (IPDPS). 2019. p. 314–24. doi:10.1109/IPDPS.2019.00041
47. Zheng Y, Ay F, Keleş S. Generative modeling of multi-mapping reads with mHi-C advances analysis of Hi-C studies. eLife. 2019;8:e38070. doi:10.7554/eLife.38070
48. Deshpande AS, Ulahannan N, Pendleton M, et al. Identifying synergistic high-order 3D chromatin conformations from genome-scale nanopore concatemer sequencing. Nat Biotechnol. 2022;40:1488–99. doi:10.1038/s41587-022-01289-z
49. Yu S, Lemos B. The long-range interaction map of ribosomal DNA arrays. PLoS Genet. 2018;14:e1007258. doi:10.1371/journal.pgen.1007258
50. Imakaev M, Fudenberg G, McCord RP, et al. Iterative correction of Hi-C data reveals hallmarks of chromosome organization. Nat Methods. 2012;9:999–1003. doi:10.1038/nmeth.2148
51. Abdennur N, Mirny LA. Cooler: scalable storage for Hi-C data and other genomically labeled arrays. Bioinformatics. 2020;36:311–6. doi:10.1093/bioinformatics/btz540
52. Rao SSP, Huntley MH, Durand NC, et al. A 3D map of the human genome at kilobase resolution reveals principles of chromatin looping. Cell. 2014;159:1665–80. doi:10.1016/j.cell.2014.11.021
53. Pockrandt C, Alzamel M, Iliopoulos CS, Reinert K. GenMap: ultra-fast computation of genome mappability. Bioinformatics. 2020;36:3687–92. doi:10.1093/bioinformatics/btaa222
54. Dillinger S, Straub T, Németh A. Nucleolus association of chromosomal domains is largely maintained in cellular senescence despite massive nuclear reorganisation. PLoS One. 2017;12:e0178821. doi:10.1371/journal.pone.0178821
55. Németh A, Conesa A, Santoyo-Lopez J, et al. Initial genomics of the human nucleolus. PLoS Genet. 2010;6:e1000889. doi:10.1371/journal.pgen.1000889

56. Peng T, Hou Y, Meng H, et al. Mapping nucleolus-associated chromatin interactions using nucleolus Hi-C reveals pattern of heterochromatin interactions. Nat Commun. 2023;14:350. doi:10.1038/s41467-023-36021-1
57. Gel B, Díez-Villanueva A, Serra E, et al. regioneR: an R/Bioconductor package for the association analysis of genomic regions based on permutation tests. Bioinformatics. 2016;32:289–91. doi:10.1093/bioinformatics/btv562
58. Virtanen P, Gommers R, Oliphant TE, et al. SciPy 1.0: fundamental algorithms for scientific computing in Python. Nat Methods. 2020;17:261–72. doi:10.1038/s41592-019-0686-2
59. Open2C, Abdennur N, Fudenberg G, et al. Pairtools: from sequencing data to chromosome contacts. PLoS Comput Biol. 2024;20:e1012164. doi:10.1371/journal.pcbi.1012164
