## Supplemental Data 3 for "The D4Z4 repeat family across the human pangenome and apes refines the model of the FSHD locus": README.txt

Additional file 3. Supplementary Data S1–S27

The D4Z4 repeat family across the human pangenome and apes refines the model of the FSHD locus

One Excel workbook per item (Data_SN.xlsx). Each workbook opens with a README sheet giving the item, its description, the number of rows and columns and the column headers, followed by the data sheet and, where listed below, further sheets of the same item.

Data S1 (Data_S1.xlsx; 464 rows × 12 columns). Per-assembly features: contigs, N50, N90, contigs shorter than 1 Mb, D4Z4-like copies, and D4Z4-like copies on contigs shorter than 1 Mb, of 1-10 Mb and longer than 10 Mb.

Data S2 (Data_S2.xlsx; 32405 rows × 9 columns). Chromosome composition of every internal node of the sequence-only dendrogram.

Data S3 (Data_S3.xlsx; 18001 rows × 34 columns). Catalog of the 18,001 repeat arrays: coordinates, units, span, architecture at three thresholds, dominant lineage and unit-length class. The architecture used in the main text is class_t050; array_id is an identifier only, and its 'interleaved' infix does not indicate architecture.
    sheet copy_orientation (18001 rows × 10 columns): Strand of the D4Z4-like copies of every array: copies on the plus and minus strand, minority count and minority fraction. Juxtaposed: 1,157 of 1,157 HPRC arrays and 2 of 2 in T2T-CHM13 on one strand. Interleaved: 3,202 of 16,806 HPRC arrays (19.1%) and 9 of 36 in T2T-CHM13 on one strand; among the 13,631 mixed interleaved arrays the median minority fraction is 0.364 and 5,835 are at 0.4 or above.
    sheet switch_gap_summary (9 rows × 12 columns): Gap at strand-switch against same-strand junctions inside arrays (interleaved and juxtaposed; HPRC, T2T-CHM13 and pooled).
    sheet permutation_test (3 rows × 13 columns): Within-array permutation test of the gap rank of strand-switch junctions (10,000 permutations preserving the number of switches per array).
    sheet strand_runs (5 rows × 18 columns): Same-strand runs in mixed interleaved arrays: run lengths of majority and minority copies and array-level patterns.
    sheet length_split (27 rows × 6 columns): Minority-strand share of interleaved copies by copy length and reading-frame class.
    sheet sensitivity_regrouping (6 rows × 15 columns): Sensitivity regrouping with and without a strand requirement at 10, 5 and 2.5 kb (not a catalog; architectures not reclassified).
    sheet copies (242963 rows × 11 columns): Every D4Z4-like copy of the 464 assemblies: coordinates, strand, length, core-spanning flag, lineage, sub-lineage, the array containing it and its architecture. Copies of terminal L01 arrays, with array type, allele locus and in-silico restriction calls, are in Data S23 (sheet units). The same table with copy identifiers and all annotation columns is in the code repository and its archive.

Data S4 (Data_S4.xlsx; 701 rows × 19 columns). The interstitial chr10 D4Z4 locus on the completely assembled chromosome ends, with the assembled proximal extent of each contig.

Data S5 (Data_S5.xlsx; 712 rows × 38 columns). The completely assembled chromosome ends, with their arrays, spacers, markers, telomere and published label.

Data S6 (Data_S6.xlsx; 926 rows × 26 columns). Solved 4q35 and 10q26 alleles per haplotype, with completeness, configuration, composition, distal end and unit size.

Data S7 (Data_S7.xlsx; 101 rows × 14 columns). Material that could not be placed: ambiguous pieces and pieces with no allele model.

Data S8 (Data_S8.xlsx; 857 rows × 19 columns). Terminal 12 bp of the distal unit of every allele assembled on one contig, by locus, composition and distal end.

Data S9 (Data_S9.xlsx; 920 rows × 41 columns). The 4q/10q haplotype nomenclature per placed end, in two layers: the window reading (published names whose SSLP size and 15 D4F104S1 positions equal those of the window; letter and chromosome claims scored against the assembled distal end, the locus and the array type) and the complete name built by the published rules (locus, distal end, SSLP size, in-silico BlnI/XapI restriction class), with the comparison of the window with the published sequences of the name, the nearest published names for ends without one, and the in-silico S/L PCR class of the distal end (SL_ columns).
    sheet SL_pcr_products (444 rows × 9 columns): In-silico S/L PCR products per region (primers 4AS-F, 4AL-F and PAS-R; 3'-terminal 10 nt exact, at most two mismatches elsewhere, products 50-3,000 bp): primer, strand, product size, primer positions and mismatches.

Data S10 (Data_S10.xlsx; 13 rows × 24 columns). Window readings and complete names by configuration of the end and census (restricted and complete), with the letter and chromosome claims of the window reading.

Data S11 (Data_S11.xlsx; 10 rows × 28 columns). Extra material on acrocentric short arms: the ten contigs (9 haplotypes, 8 individuals) whose 10q26-type end, a single D4Z4 unit with a qA end, continues into acrocentric short-arm sequence; the full list of the 47 extra-material contigs is in Data S7.

Data S12 (Data_S12.xlsx; 235 rows × 16 columns). Strong-tier elements with an open reading frame of at least 403 aa (235; 234 full-length), with restricted-census flag, array type, sub-lineage, Table 4 position class and T2T-CHM13 placement; counting full_length rows with restricted_census by table4_position_class gives the position rows of Table 4.
    sheet distal_units (857 rows × 18 columns): Distal unit of every terminal allele read (857; 739 in the restricted census): locus, composition, distal type, PAS, reading-frame length, full-length call and hexamers in the pLAM or within 1 kb of the stop; gives the distal-unit block of Table 4.

Data S13 (Data_S13.xlsx; 18 rows × 13 columns). Configurations of the alleles assembled on one contig by locus, model, composition and distal end: column alleles counts the 730 alleles assembled on one contig, and column with_telomere the 701 complete chromosome ends (Fig. 3b; Table 2).
    sheet cis_alleles (34 rows × 30 columns): Placed ends whose material holds two or more arrays (31), with the three contigs whose second L01 cluster is the upstream inverted copy (not arrays in cis): arrays, spacers, assembly gaps (spacer_N_bp, spacer_class) and, for ends with an assembly gap or a second piece, exact copies of the sequence beyond the gap found in the two haplotype assemblies of the individual.
    sheet cis_spacers (32 rows × 25 columns): One row per spacer assembled on one contig (32): length, assembly gap (N) content, class, identity to the major form of its group, flanking array elements, segments of the allele's own flanks, telomeric tracts, alignment to T2T-CHM13 and RepeatMasker content; telomeric_tracts are runs of 100-bp bins with at least 50% TTAGGG/CCCTAA, a different measure from the census telomere rule (at least 500 bp starting within 1 kb of the contig end): over the six tracts that precede an assembly gap the two measures agree in 2 and differ by 0.5 to 4.4 kb in 4.

Data S14 (Data_S14.xlsx; 135 rows × 9 columns). Fraction of short alleles at thresholds of 10, 8 and 6 full units, by macro-population and allele class, with Wilson 95% intervals (restricted census, 230 labels).

Data S15 (Data_S15.xlsx; 105 rows × 11 columns). Allele configurations by macro-population, with Fisher tests and Bonferroni correction within each census (restricted and complete census, 230 labels); the row 'P10 window at 4q35' counts 4q35 ends whose window carries a 159-bp SSLP on the D4F104S1 sequence of 10B161T and 4B163.

Data S16 (Data_S16.xlsx; 29 rows × 26 columns). Terminal arrays whose repeat composition does not match the locus of their allele: the 27 4-type arrays at 10q26, the 4-type array of NA19185_hap1 at 10q26 and the 10-type array of NA20799_hap2 at 4q35. Column allele_chromosome gives the chromosome type of the repeat (chr4 for 4-type, chr10 for 10-type), not the locus of the allele.

Data S17 (Data_S17.xlsx; 79 rows × 5 columns). Coding funnel and placement counts behind Table 4, on the catalogue (with T2T-CHM13), HPRC-only, complete-census and restricted-census scopes: funnel steps on the strong tier and on the strong or alternative tier, hexamer tier of the two-homeodomain elements, full-length elements by position, and distal-unit counts.
    sheet full_length_outside_arrays (12 rows × 7 columns): The 1,963 full-length two-homeodomain elements outside the 4q35/10q26 terminal arrays, split by lineage, by the terminal-array material recorded on their contig and by strong-tier hexamer. Caveat: the 'elsewhere' stratum was defined before the final allele reconstruction, and 1,290 of the 1,963 lie on contigs that the final reconstruction records as placed allele ends; only the 559 elements on contigs with no recorded terminal-array material, the number used in the main text, are unaffected.

Data S18 (Data_S18.xlsx; 14 rows × 17 columns). T2T-CHM13 positions of the coding-compatible candidates (locus summary).
    sheet not_full_length_positions (4 rows × 8 columns): T2T-CHM13 positions of the 744 strong-tier elements without a full-length protein (Table 4, last block).
    sheet inverted_copy_DUX4c (443 rows × 15 columns): The two-homeodomain elements at the inverted D4Z4 copy (DUX4c) proximal to the 4q35 array, one row per element plus a summary row: 442 elements, ORF 374 aa in 442 of 442, selected_orf_status premature_stop in all (the 374-aa frame stops before the DUX4 C-terminal region), hexamer tier WEAK_ONLY in 442 of 442 (no strong- or alternative-tier hexamer within 1 kb of the stop in any assembly; weak hexamers AAGAAA, ACTAAA, GATAAA).

Data S19 (Data_S19.xlsx; 2163 rows × 41 columns). Placements of the T2T-CHM13 4q35 and 10q26 flanks in one assembly per ape species, scored in four reach layers against classified arrays at vicinity distances of 30 kb, 100 kb and 1 Mb; an earlier catalogue-gated attribution is kept in separate columns for traceability and is not used in the main text.

Data S20 (Data_S20.xlsx; 227 rows × 9 columns). rDNA co-occurrence per species and per candidate 45S cluster, with distance to the nearest classified array.
    sheet contig_length_split_classified (11 rows × 7 columns): Candidate 45S clusters by contig-length class for the seven species with a usable annotation and at least five classified arrays, per species and pooled: 0 of 45 co-occurring on contigs below 10 Mb and 72 of 129 on longer contigs (predicate classified_array); the broader any_proto_array predicate (any array-like cluster, classified or not) gives 0 of 45 and 107 of 129 on the same clusters.

Data S21 (Data_S21.xlsx; 65 rows × 11 columns). rDNA-contact enrichment by dataset and locus class; P values of the main sheet rest on 1,250 distinct placements (8 parallel workers started from the same random state), so the smallest attainable P is 8.0e-4 and rows at 9.999e-05 read P < 0.001; main sheet: fold over the genome (descriptive calibration); districts against their own chromosome are in sheet negative_controls.
    sheet chr1_context (45 rows × 19 columns): Descriptive (context comparisons are not used as tests; see sheet negative_controls). chr1 interleaved arrays tested against their own context, five datasets: 50-kb flanks and bins inside the arrays (and the published interval) against the genome, the satellite block that holds them, the rest of the chr1 satellite and satellite blocks genome-wide; 10,000 permutations from independent random streams; not computable marks region sets longer than every interval of the context.
    sheet chr1_windows (30 rows × 13 columns): Descriptive (context comparisons are not used as tests; see sheet negative_controls). chr1 interleaved arrays against windows of the same length tiled over each context: ratio of medians, two-sided Mann-Whitney P and smallest attainable P.
    sheet negative_controls (40 rows × 28 columns): D4Z4 districts against the floor of their own chromosome (matched negative universe; design in Additional file 1: Supplementary Methods SM10; results in Supplementary Note 9), six datasets: set rate, floor, fold over the floor, one-sided run-test P (10,000 permutations, independent streams; smallest P 1/10,001), distinct null values, smallest detectable fold, fold over the genome and scale S; V1 and V3 are positive controls without a test. Last two columns: Benjamini-Hochberg FDR and Holm-adjusted P over the 29 run tests (25 human; chimpanzee NOR_arrays, hsa15_interleaved and the hsa3- and hsa4-homolog arrays of sheet chimp_per_locus_tests; the combined chimpanzee set is replaced by its two members); empty outside the family.
    sheet per_locus_descriptive (26 rows × 8 columns): Per-locus fold over the floor of the same chromosome for the 4q35/10q26 districts and the chimpanzee juxtaposed arrays; descriptive, no per-locus test; rDNA weight given for each run.
    sheet context_comparisons (83 rows × 12 columns): Descriptive comparisons of locus classes with their context (short-arm reference, matched subtelomeres) before (_old) and after (_new) the isolated-locus reassignment; the _new columns are the values cited; not used as tests.
    sheet chimp_per_locus_tests (3 rows × 12 columns): Chimpanzee juxtaposed arrays tested per locus against the floor of their own chromosome: the hsa4-homolog arrays (counterpart of 4q35) and the hsa3-homolog array, with the combined set as reproduced by the re-implementation; regions span the arrays and their flanks. Last two columns: Benjamini-Hochberg FDR and Holm-adjusted P over the 29 run tests (see sheet negative_controls); empty for the combined set, which is not in the family.

Data S22 (Data_S22.xlsx; 138 rows × 6 columns). D4Z4-dominated contigs shorter than 1 Mb.

Data S23 (Data_S23.xlsx; 1088 rows × 12 columns). In-silico BlnI/AvrII and XapI/ApoI typing of every array of a placed end.
    sheet units (24849 rows × 18 columns): The complete units of the 1,183 terminal L01 arrays with their BlnI/AvrII and XapI/ApoI sites and calls; aggregated over the units of the 1,088 arrays, they give the fractions of sheet Data_S23 and the unit-level figures of the main text.

Data S24 (Data_S24.xlsx; 43 rows × 9 columns). Features of the complete chromosome ends against the ends solved from fragments or without an assembled telomere.

Data S25 (Data_S25.xlsx; 30 rows × 17 columns). Allele size by macro-population and allele class (full and restricted census, 230 labels); comparisons with fewer than 10 alleles in a group are not tested; Bonferroni correction over the tested comparisons of each census.

Data S26 (Data_S26.xlsx; 60 rows × 36 columns). Layered annotation of the inter-ORF spacers per species, array architecture and assembly.

Data S27 (Data_S27.xlsx; 47 rows × 9 columns). Mitochondrial genome panel and placement of the NUMT copies.
